# Critical Nutrient Intake according to Food and Nova Groups in Peruvian 6-35 mo. Children

**DOI:** 10.64898/2026.12.15.26370539

**Authors:** Marianella Miranda-Cuadros, Carolina Batis, Gustavo Cediel, Camila Corvalán, Enrique Jacoby, Miguel Campos-Sánchez

## Abstract

**Objectives:** (1) To estimate the intake of free sugars, total fat, saturated fat, trans fat and sodium relative to the energy intake of children 6-35 months old in Peru. (2) To identify the main food and Nova processing groups contributing to those intakes. (3) To identify the main sociodemographic covariables for those intakes.

**Methods:** Secondary analysis of cross-sectional surveys (stratified two-stage random sampling) which measured food intake with single 24-hour recall (R24h) of 6-35 months old children. Peruvian food composition tables were extended to include field-gathered product labels. Relative intakes were computed by dividing each individual’s absolute intake by total energy intake. Power transformations were computed (0.5 for all, except 0.2 for trans fat and -0.2 for sodium). Sampling weights and design-adjusted estimations were made for medians, means, quartiles, proportions above Population Nutrient Intake Goals (PNIG) and ratios. Multivariable general linear models were used to test associations with age, sex, poverty, year and quarter.

**Results:** Median intakes of all but sodium were below PNIG. Considerable proportions were above PNIG on a given day. Nearly half of the energy came from Nova 1. More than a fourth of energy came from ultra-processed foods. Free sugar and sodium came mostly from Nova 2, mainly sugar and salt. Fats came mostly from Nova 4, mainly from industrialized milk. Free sugar was associated with year and quarter. Total and saturated fat were associated with poverty and year. Saturated fat was also associated with quarter. Trans fat was associated with age and year. No associations were found for sodium.

**Conclusions:** This representative baseline of early infancy in Peru underscores the need to extend integrated strategies with actions targeting the domestic practices of infant feeding.

## Introduction

Chronic non-communicable diseases (NCD), such as cardiovascular disease, diabetes mellitus, and cancer, constitute a major global health burden. They globally accounted for nearly 60% Disability-Adjusted Life Years (DALY) in 2021, up from 50% in 1990 (1). They have been set as target 3.4 of the Sustainable Development Goals (2).

Among the multiple risk factors for NCDs (3,4), overweight/obesity and diet take a prominent place. Unhealthy foods, particularly ultra-processed food products, are associated (5,6) with increasing the intake of energy, sugar, fat and sodium, which are associated with overweight and obesity (7–10). as well as with NCDs (11–15). While the consumption of ultra-processed products is additionally associated with decreasing the intake of protein, fiber and micronutrients. There is a global epidemic of overweight/obesity (16,17), with consistent trends in unhealthy diets (16). Evidence is so strong that several interventions are already being deployed.

In 2002, WHO and FAO (17) set Population Nutrient Intake Goals (PNIG) for key nutrients whose excess, according to the evidence, was a key driver for NCDs. The PNIG were expressed primarily as ratios of the total energy intake and were maximum recommended individual intake levels. In 2015, PAHO published a nutrient profile model (18), setting limits to processed food products, not intakes. They applied the term Critical Nutrients to a subset of those used in PNIGs.

PNIG cutoff points are not based entirely on solid longitudinal studies. For free sugars, they are based largely on caries and, to a lesser degree, on overweight and obesity. For sodium they are based on blood pressure. For total and saturated fat they are based on heterogeneous sources, often extrapolated from older age groups (19–23).

Critical nutrient intake is a public health priority. Food intake patterns are changing, with greater intake of foods containing those nutrients (24,25), particularly drinks, salty foods, discretional foods and low quality diets. Importantly, excess intakes of free sugars (26), and sodium (27,28) increase the risk of chronic diseases and adverse outcomes in later life stages.

Critical nutrient intakes in national surveys covering children under 5yr have been reported for free sugars (29–32), fats (33) and sodium (34) in many countries. No such national surveys for Peru have been reported to date. There is only one study on selected cities (35). Peruvian evidence, from food supply, availability or home purchase data, documents an increasing availability of processed and ultra-processed foods (36–38).

We recently performed a secondary analysis (39) of ultra-processed food intake in 6-35 month-old children from national cross-sectional sample surveys in Peru conducted between 2008 and 2019 (40– 43). We here extend that analysis to critical nutrient intake.

The objectives for this paper are: (a) to estimate the intake of critical nutrients (free sugars, total fat, saturated fat, trans fat and sodium) of children 6-35 months old in Peru; (b) to identify the main food and processing groups contributing to the intake of critical nutrients in that population; and (c) to identify the main sociodemographic covariables associated to the intake of critical nutrients in that population. We aim to inform healthy eating policy.

## Methods

### Subjects

The study population was from two cross-sectional surveys (stratified two-stage random sampling) conducted in Peru: MONIN 2008-2010, and VIANEV 2015-2016 and 2019. The sample included children aged 6 to 35 months residing in Peru during any of the survey periods. The strata were the main domains subdivided by census economic level. The first-stage clusters were randomly selected from the national sampling frame and randomly assigned to the survey weeks. The second-stage households were a simple random sample taken from the enumerated households in the cluster. Survey weights were re-scaled according to the national population projections. A total of 2887 children were included.

### Variables

Food intake was assessed by a 24-hour recall of the previous day using a multiple-pass methodology (44) without a list of forgotten foods. Neither breast feeding nor food supplements were recorded. The informers were the caregivers (mostly mothers) and, for children covered by the government Cuna Más daycare social program, also the daycare center officers (for the daycare period, 8:30 am to 5:30 pm). The single interview day was randomly assigned within the survey week. National food composition and equivalence tables (45,46) were used. The interviewers were trained nutritionists. The interviews applied visual aids, food models and scales. Foods in the food table were assigned to categories according to the Nova classification (24,47). Foods not registered in the reference tables were added, taking their composition from the manufacturers sites or Open Food Facts (48). The food composition table was extended with a compiled table containing critical nutrient data (49) and further extended with label data obtained by the survey field teams. The composition data for free sugars were adjusted in accordance with PAHO rules (18). Specific foods registration errors were corrected.

Covariables were age, sex, poverty and time. Poverty is the projected district prevalence for the nearest previous poverty map. Time variables were year and quarter.

### Analysis

The files prepared for a previous paper on ultra-processed foods (39) served as the sources for this one. The outcome variables were the individual 24-h intakes in absolute units for energy (kcal), free sugars (g), total fat (g), saturated fat (g), trans fat (g) and sodium (mg). Relative units were also computed by dividing energy by the requirement (50) and the nutrients by the energy intake (sugars and fats were previously converted to kcal). Transformed units were computed by applying power functions to the relative units 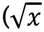 for all nutrients, except trans fat (*x*^0.2^) and sodium (−*x*^−0.2^). For multivariable modeling, trans fat intake was dichotomized because of the high proportion of zero intakes. Most results are fractions or ratios, which are presented as per 100.

The following indicators were computed:

i. Distribution indicators, including means for transformed units and medians, were computed. For descriptive purposes only, quartiles and prevalence proportions of children above the PNIG limits (except for energy, where 1.5 was used), or zero intake were also computed. It should be highlighted that we did not perform adjustment of intra-individual variance because a second 24-hr recall was not collected in a subsample. Therefore, our distributions and prevalences should be interpreted as those from a given day, and not from usual intake.
ii. Contribution indicators, which were calculated as percentages of the total intake of each nutrient provided by each combination of food group and Nova category.
iii. Association indicators for covariables, which were tested using multivariable general linear models (51) with outcomes in means of transformed units (power transforms for all, except trans fat, which were proportions) versus a set of candidate predictors (age, sex, poverty, year, and quarter). Diagnostics for the final models were performed with DHARMa (52) and svydiags (53) packages. Statistical significance was set at p<0.05 without multiple comparison adjustment.

Detailed procedures are described in the Supplement. Program code and summaries have also been made publicly available at https://github.com/vipermcs/pdata/blob/main/NUTCRI12026.zip. Processing was done with R 4.6.1 with survey, ggplot and dplyr packages. All estimates, models and confidence limits were adjusted and weighed according to the complex sampling design.

## Results

Estimates in this section have 95% confidence intervals are within brackets. No confidence intervals are shown when rounded lower and upper limits are the same.

Table 1 shows the overall characteristics of the population, as described in the previous paper (39).

**Table 1:** Distribution of Covariables by Survey Source.

| Covariable | Category | Total | MONIN | VIANEV |
|---|---|---|---|---|
| Sex | female | 49.2 [44.6 a 53.8] | 49.8 [42.9 a 56.6] | 48.3 [43.2 a 53.3] |
|  | male | 50.8 [46.3 a 55.3] | 50.2 [43.5 a 57] | 51.7 [46.8 a 56.7] |
| Age | 6-11m | 21.5 [18 a 25.1] | 22.7 [17 a 28.4] | 19.8 [17.2 a 22.3] |
|  | 12-17m | 18.7 [16.1 a 21.2] | 18.2 [14.3 a 22.1] | 19.4 [17.1 a 21.7] |
|  | 18-23m | 19.3 [16.8 a 21.8] | 18.3 [14.5 a 22.1] | 20.7 [18.2 a 23.2] |
|  | 24-29m | 19.5 [16.8 a 22.2] | 19.5 [15.4 a 23.5] | 19.7 [16.7 a 22.6] |
|  | 30-35m | 21 [18.2 a 23.8] | 21.4 [17.1 a 25.7] | 20.5 [17.4 a 23.5] |
| Poverty | 0-14% | 24.4 [19.9 a 29] | 18.4 [12.2 a 24.5] | 33.6 [27.1 a 40.2] |
|  | 15-19% | 14.8 [9.9 a 19.7] | 13.3 [5.8 a 20.7] | 17.2 [12.2 a 22.2] |
|  | 20-39% | 35.4 [28.6 a 42.1] | 38.9 [28.7 a 49.2] | 29.9 [23.1 a 36.7] |
|  | 40-90% | 25.4 [20.9 a 29.9] | 29.4 [23.3 a 35.6] | 19.3 [12.9 a 25.7] |
| Quarter | Jan-Mar | 17.7 [13 a 22.5] | 25.3 [18.1 a 32.4] | 6.3 [1.1 a 11.5] |
|  | Apr-Jun | 28.2 [21.6 a 34.9] | 28.2 [17.5 a 38.9] | 28.2 [24 a 32.5] |
|  | Jul-Sep | 22.8 [19.5 a 26.1] | 17.1 [12.2 a 22] | 31.4 [27.5 a 35.3] |
|  | Oct-Dec | 31.3 [25.2 a 37.3] | 29.4 [20.8 a 37.9] | 34.1 [26.3 a 41.9] |

Column percentages add to 100 within each covariable. 95% confidence intervals within brackets. All estimates are weighed and adjusted for the complex sample design.

Table 2 and Figure 1 show the distributions of energy and critical nutrients. The median for energy is close to 100% of the requirement. The percentage of children whose energy intake on a given day is above 1.5 times the requirement is 20 [17 to 22]. The median intakes on a given day of critical nutrients are below the PNIG limits except for sodium. The percentages of children whose intakes on a given day are above the PNIG limits were 40 [37 to 43] for free sugars, 25 [22 to 28] for total fat, 31 [28 to 34] for saturated fat, 1 [0 to 1] for trans fat, and 63 [60 to 66] for sodium. Two nutrients have noticeable percentages of children whose intake on a given day is zero: free sugars 7 [6 to 9] and trans fat 78 [76 to 81].

**Table 2:** Indicators of Energy and Critical Nutrient Intakes on a given day.

| Indicator | Energy | Free Sugars | Total Fat | Saturated Fat | Trans Fat | Sodium |
|---|---|---|---|---|---|---|
| children, n | 2887 | 2887 | 2887 | 2887 | 2887 | 2887 |
| limits, % | 150 | 10 | 30 | 10 | 1 | 100 |
| zero intake, % | 0 | 7 [6 to 9] | 0 | 1 [0 to 2] | 78 [76 to 81] | 0 |
| excess intake, % | 20 [17 to 22] | 40 [37 to 43] | 25 [22 to 28] | 31 [28 to 34] | 1 [0 to 1] | 63 [60 to 66] |
| mean, %E | 97<br>[93 to 101] | 8<br>[8 to 9] | 22<br>[21 to 23] | 7<br>[6 to 7] | 0 | 119<br>[114 to 124] |
| median, %E | 99<br>[95 to 104] | 8<br>[8 to 9] | 23<br>[22 to 24] | 7 | 0 | 119<br>[114 to 127] |
| median, abs | 858.32<br>[824.48 to 932.09] | 15.86<br>[14.78 to 17.36] | 32.31<br>[29.59 to 33.96] | 9.90<br>[8.97 to 11.26] | 0.00<br>[0.00 to 0.01] | 1056.17<br>[997.67 to 1118.57] |
| Box-Cox lambda | 0.48 | 0.31 | 0.53 | 0.46 | 0.20 | -0.19 |

Indicator abbreviations: n number of children; %E relative units (percent energy contribution for critical nutrients, percent of FAO/WHO/UNU requirements for energy); abs absolute units (kcal for energy, mg for sodium, g for others). Limits are PNIG per 100 calories, except for energy, which is an arbitrary level of 150% FAO/WHO/UNU requirement. 95% confidence intervals within brackets. When both rounded CI limits are the same, no CI is shown. Excess refers to children above the PNIG limits (for critical nutrients) or above an arbitrarily chosen 1.5 level (for energy). Means are computed on transformed relative units and back transformed. Box-Cox lambdas were estimated in a simple random sample from expanded population. All estimates are weighed and adjusted for the complex sample design.

**Figure 1:**
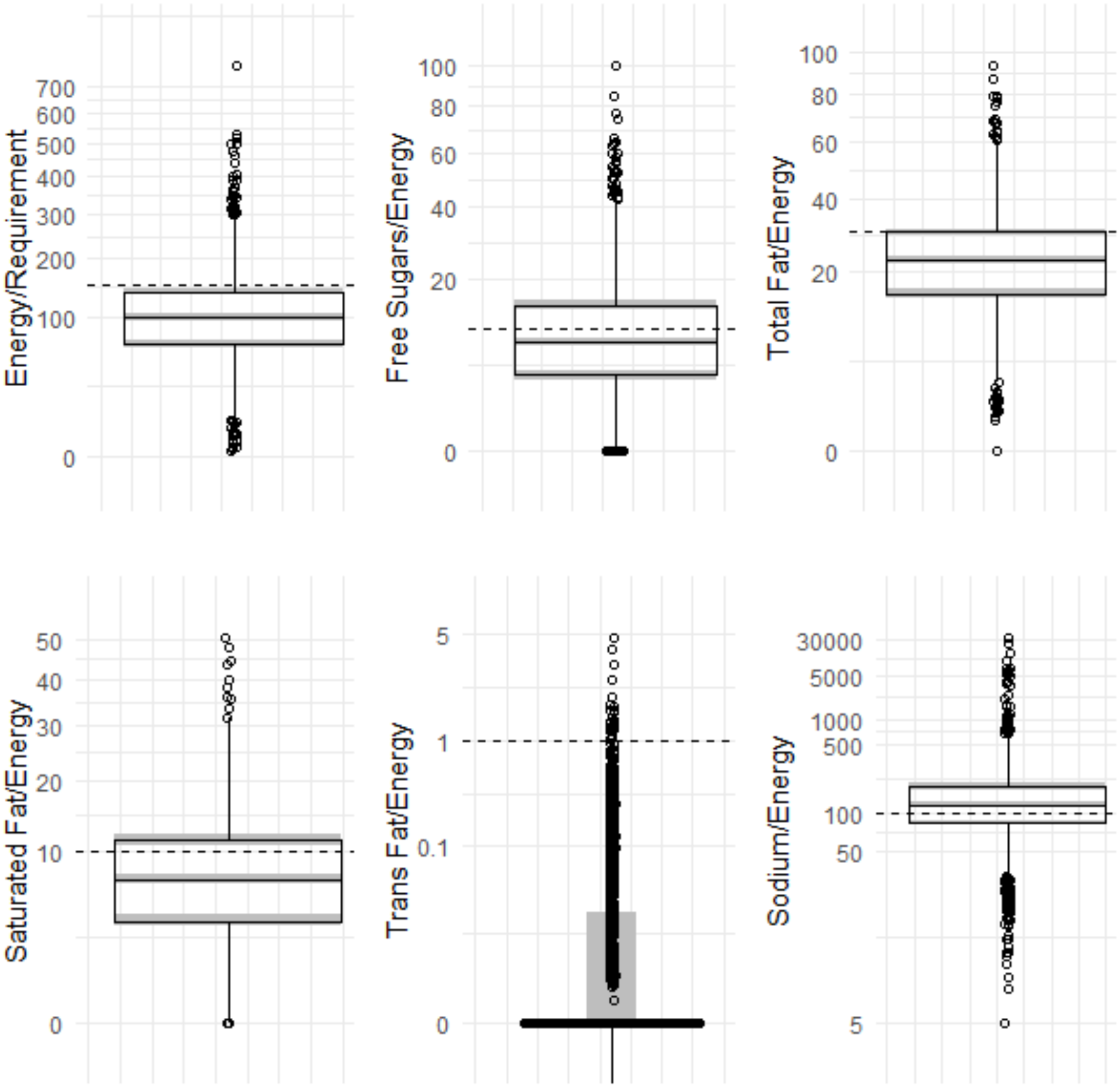
Distributions of Energy and Critical Nutrient Intakes on a given day. There are six panels. Each panel presents the distribution of intake of energy or a critical nutrient. The vertical axis is the nutrient scale. Energy intake (first panel) is divided by FAO/WHO/UNU energy requirement. Nutrient intakes (remaining panels) are divided by energy intake. The scale unit labels are in those relative units, expressed as percent (per 100 calories for sodium). The vertical scale spacing corresponds to the power transformation used (0.5 for all except 0.2 for trans fat and -0.2 for sodium). The dashed horizontal lines mark the WHO/PNIG limits (except for energy, which is an arbitrarily chosen 1.5 level). Boxes and whiskers follow Tukey’s conventions. Each box covers from the 25th (lower) to the 75th (upper) percentile. The middle line in each box is the median (50th percentile). The shadow gray rectangles are the 95% confidence intervals for the percentiles. The vertical whiskers reach each percentile plus 1.5 interquartile range.

Table 3 and Figure 2 show the contributions of each food group and Nova category to energy and critical nutrient intake. In this population, energy intake comes mostly from Nova 1 51 [49 to 52] and Nova 4 29 [27 to 30] foods; mainly milk and cereal products 23 [21 to 25]. Free sugars come mostly from Nova 2 foods 74 [72 to 77] particularly table sugar 73 [70 to 76]. Total fats come mostly from Nova 4 43 [40 to 46]; largely milk products, Nova 1 29 [26 to 31] and Nova 2 25 [21 to 29] foods; largely oils. Saturated fats come mostly from Nova 4 foods 59 [56 to 62]; largely milk products). Trans fats come mostly from Nova 4 41 [32 to 50]; milk and cereal products 38 [29 to 48], and Nova 3 26 [20 to 32]; largely milk products. Sodium mostly comes from Nova 2 foods 72 [68 to 77]; mostly table salt 72 [67 to 76].

**Table 3:** Contributions of Food Groups to Energy and Critical Nutrient Intake Masses.

| Nova | Group | Energy | Free Sugars | Total Fat | Saturated Fat | Trans Fat | Sodium |
|---|---|---|---|---|---|---|---|
| 1 | cereals | 21 [20 to 22] |  | 3 |  |  |  |
| 1 | fruits | 9 [8 to 9] |  | 3 [2 to 4] |  |  |  |
| 1 | meat | 5 [4 to 5] |  | 7 [6 to 8] | 6 [5 to 7] |  | 1 [1 to 2] |
| 1 | milk | 2 [1 to 2] |  | 4 [3 to 5] | 10 [8 to 13] | 19 [11 to 28] | 1 [1 to 2] |
| 1 | drinks |  |  |  |  |  | 2 |
| 1 | eggs | 3 |  | 8 [7 to 8] | 7 [6 to 7] |  | 2 [1 to 2] |
| 1 | legumes | 2 [1 to 2] |  |  |  |  |  |
| 1 | tubercles | 6 [5 to 6] |  |  |  |  |  |
| 1 | other | 2 [1 to 2] |  | 2 [1 to 2] |  |  |  |
| 2 | fats | 6 [5 to 7] |  | 25 [21 to 29] | 13 [11 to 16] | 13 [6 to 20] |  |
| 2 | sugar | 7 [7 to 8] | 74 [72 to 77] |  |  |  |  |
| 2 | miscellaneous |  |  |  |  |  | 72 [67 to 76] |
| 3 | cereals | 5 [4 to 5] |  | 1 [1 to 2] |  |  | 4 [4 to 5] |
| 3 | milk |  |  | 2 [1 to 2] | 2 [2 to 3] | 26 [20 to 32] |  |
| 4 | cereals | 5 [4 to 5] | 5 [4 to 6] | 5 [4 to 5] | 4 [3 to 4] | 17 [8 to 26] | 2 [2 to 3] |
| 4 | fats |  |  | 2 [1 to 2] | 1 [1 to 2] |  |  |
| 4 | meat |  |  | 1 [1 to 2] |  |  |  |
| 4 | milk | 19 [17 to 20] | 6 [5 to 8] | 32 [29 to 35] | 53 [49 to 56] | 21 [14 to 29] | 9 [8 to 11] |
| 4 | drinks | 1 | 7 [5 to 8] |  |  |  |  |
| 4 | sugar | 1 | 4 [3 to 5] |  |  |  |  |
| 4 | miscellaneous |  | 2 [1 to 3] | 1 [1 to 2] | 1 [1 to 2] | 2 [1 to 2] | 2 [1 to 2] |
| 4 | infant | 1 [1 to 2] | 1 [1 to 2] | 1 [1 to 2] |  |  |  |
| 1 |  | 51 [49 to 52] | 0 | 29 [26 to 31] | 25 [22 to 27] | 19 [11 to 28] | 9 [7 to 10] |
| 2 |  | 14 [13 to 15] | 74 [72 to 77] | 25 [21 to 29] | 13 [11 to 16] | 13 [6 to 20] | 72 [68 to 77] |
| 3 |  | 7 [6 to 7] | 0 | 3 [3 to 4] | 3 [3 to 4] | 26 [20 to 32] | 5 [4 to 6] |
| 4 |  | 29 [27 to 30] | 25 [22 to 28] | 43 [40 to 46] | 59 [56 to 62] | 41 [32 to 50] | 14 [12 to 17] |

Each column shows all the percent intake contributions to one nutrient. Each row shows a particular food group in a Nova category. There are blank rows separating the four Nova categories. There is a fifth group at the bottom, summarizing the contributions from each Nova category, with all foods added together. Values are percentages of total intake intakes (ratio estimators). 95% confidence limits are within brackets. When both rounded CI limits are the same, no CI is shown. Only estimates with 1% or greater contribution are presented. Within each column, all bars add up to 100, the total intake (with negligible departures for the excluded contributions below 1). All estimates are weighed and adjusted for the complex sample design.

**Figure 2:**
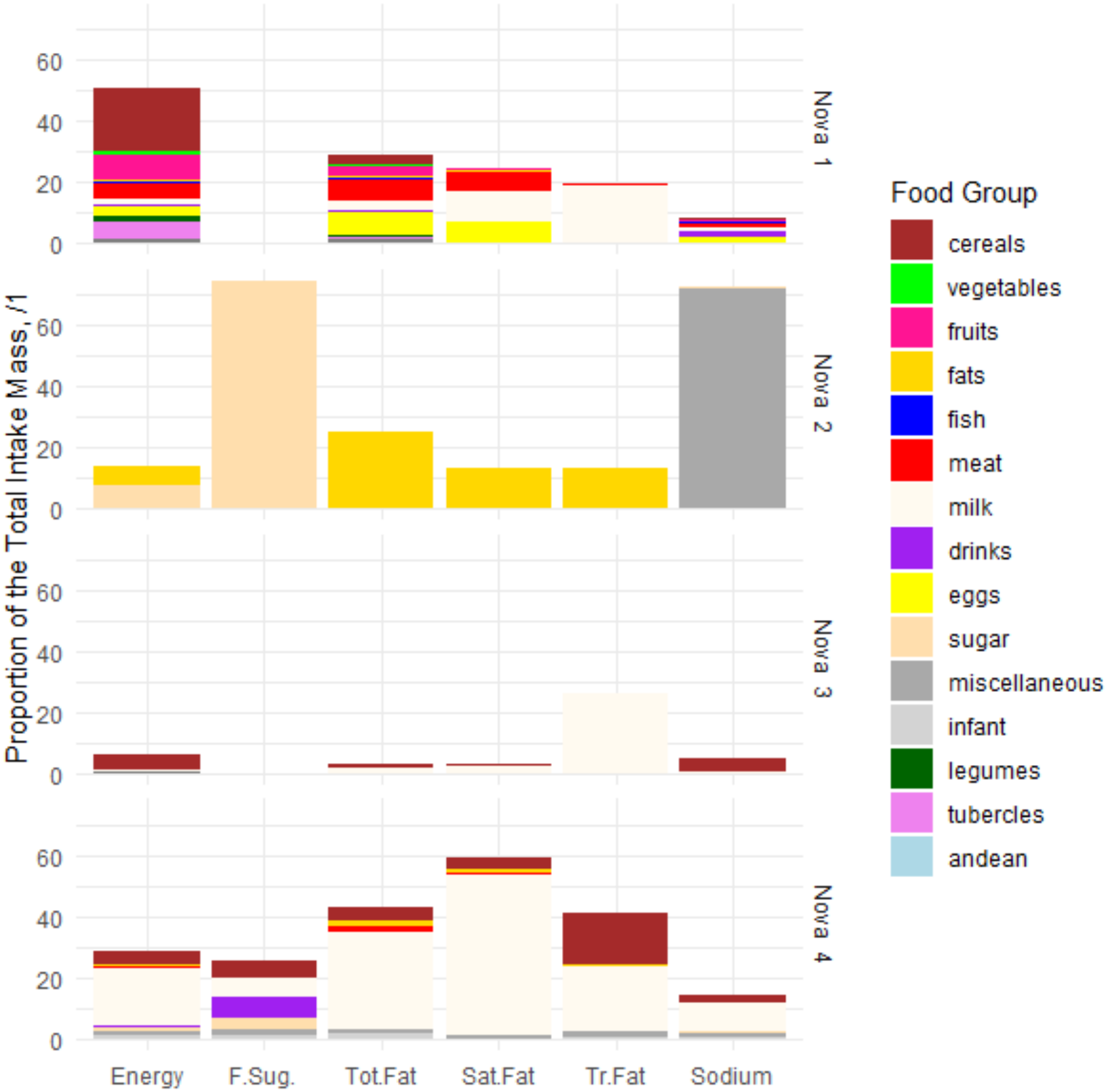
Contribution of Food Groups to Energy and Critical Nutrient Intakes. Each column shows energy or a critical nutrient. Each panel row shows a Nova category. The vertical axis is the percentage of the total mass intake. The bar colors represent the food groups (the legend table is in the supplement). Within each column, all bars add up to 100%, the total mass. All estimates are weighed and adjusted for the complex sample design.

The following sociodemographic factors were associated with intake on a given day: Age, poverty and quarter were associated with energy. Year and quarter were associated with free sugars. Poverty and year were associated with total and saturated fats. Quarter was also associated with saturated fat. Age and year were associated with trans fat. No covariable has been found associated with sodium. Detailed models and diagnostics are shown in the Supplement.

With the same transformations and candidate covariables, five additional energy contribution outcomes were modeled, finding the following associations: free sugars from table sugar (age, poverty and quarter), saturated fats from ultra-processed milk products (poverty and year), binomial trans fats from ultra-processed milk products (age, poverty and year), sodium from table salt (age), and trans fats in consumers only (age and year).

## Discussion

This study provides the first representative national-level estimates of critical nutrient intake among 6-35 months old children in Peru, based on comparable cross-sectional dietary surveys between 2008 and 2019. Although the median intake of most evaluated nutrients was below PNIG, considerable proportions of children had intakes on a given day above the PNIG limits for several critical nutrients, particularly sodium. The dietary sources were heterogeneous for each nutrient. Energy came mainly from unprocessed or minimally processed foods (Nova 1), while free sugar and sodium came mostly in culinary ingredients (Nova 2), especially table sugar and salt added to home preparations. In contrast, fats, particularly saturated fat, came mostly from ultra-processed foods (Nova 4), mainly industrialized milk. There were limited associations between energy-adjusted intake indicators and sociodemographic covariables. Free sugar was associated to calendar year and quarter. Total and saturated fat were associated to district poverty and calendar year; while trans fat was associated to age and calendar year. No associations for sodium were found. Energy was associated with age, district poverty and quarter.

Compared with data from other countries in the Americas (for children of roughly the same approximate ages, and considering some differences in units), the median ratios of critical nutrients to total energy found here for Peru seem to be at the lower end. Free sugar here (∼8%), was less than Mexico (∼12%) (54), Uruguay (18%) (55), Chile (13%) (56), and the United States (12%) (57). Total fat here (∼23%), looks similar to findings in Brazil ∼25% (58), ∼18% (59) and Mexico ∼21%, (54), and less than Chile 29%, (60) and Uruguay 38% (55). Saturated fat here (∼7% of energy), was slightly less than findings in Mexico 14%, (54), Uruguay 13% (55), Chile 10% (60) and Brazil 10% (58,59). Trans fat here (∼0.09%) was relatively low compared to Chile 0.2% (60). Sodium is the nutrient of most concern in this study, with nearly 60% of children exceeding the PNIG limit. Similar patterns have been shown in Brazil (61), Uruguay (55) and Costa Rica (62,63). Food sources were not found detailed reported in the literature for this age group. Free sugar increased with age in other studies (29,64) with different age ranges and adjustments. Socioeconomic level was found associated to saturated fat in Mexico (54).

As Peru may not be as advanced as other Latin American countries in the obesity epidemic (65), the median ratios of critical nutrients to total energy at this age group still seem below other countries. However, this is likely changing as the country progresses faster into the epidemic (65).

Among the main food sources of critical nutrients found for this age group in Peru, added table sugar and salt, as well as evaporated milk stand out.

As children usually follow family food patterns (64,66,67), adding sugar and salt in home foods becomes common since early infancy. Those additions seem normal or appropriate (68) despite guidelines discouraging sugar and salt before two years of age (69,70). Early exposure to sugary and salty flavors would increase palatability (71–74), contributing to future unhealthy food patterns (21,75).

Industrialized milk products contribute a large part of saturated fat intake. Such products are widely consumed and culturally accepted. Although they are ultra-processed foods, they are not always perceived as risk foods for small children. Furthermore, the effects of saturated fats may vary according to the food matrix, especially for milk products (76) (77) .

Current policies in Peru have focused on processed and ultra-processed products and sugary drinks (78). Such policies have shown potential to modify purchase decisions and product reformulation (79).

However, our findings point out that important amounts of free sugars and sodium come from the sugar and salt added to home foods. Therefore, while the regulations of processed products are still important, they may be insufficient to completely reduce exposure to critical nutrients during early infancy.

Evidence suggests that the more effective food policies are those implemented in an integrated fashion, combining front-package labeling, marketing restrictions, school regulation and other measures to improve the food environment (80,81) (82). Recent evidence suggests that educational interventions targeting mothers and caregivers may reduce the early introduction of ultra-processed foods and added sugars (83). The findings in this study suggest that future nutritional policies for the early infancy in Peru should address both industrialized food environments as well as domestic food practices.

The issue of evaporated milk remains arguable (39). It is an ultra-processed food and an important source of fats. On the other hand, it has nutritional value, and it is widely consumed. Food substitution and reformulation have been explored to modify saturated fat intake (84). However, their applicability to small children requires careful consideration.

This study provides an important baseline for monitoring the details of critical nutrient intake of early infancy in Peru. The combined analysis of nutrients, food groups and Nova categories contributes to identify intervention priorities and improve the interpretation of diet transitions (80,85). Future studies should assess how dietary patterns evolve over childhood and adolescence, as well as their relations with anthropometric, metabolic and developmental outcomes.

This study has several strengths. It is based on nationally representative dietary data, gathered using standardized methods over multiple years, allowing population-level inference and trend comparison. The analysis adjusted for the complex survey design and mitigated the food intake distribution asymmetries. Combined use of distribution indicators and food source contributions allowed an integral characterization of critical nutrient intake patterns in small children. Relative indicators and their transformations allowed us to compensate for the asymmetrical distributions and apply parametric modelling techniques, to better reflect the heterogeneity.

However, the study also has limitations. The food intake was estimated with single-day 24-hour food recalls, which would underestimate dispersion and distort prevalences and percentiles as compared to analysis that account for intra-individual variance and estimate usual intake using a second 24-hr recall in at least a subsample. Therefore, our distributions and prevalence should be interpreted as those that happen on a given day and do not refer to usual intakes. Yet, although the distribution is expected to be wider with a single 24-hr recall in comparison to usual intake estimations, the average should be similar, and thus our average estimations could be interpreted as estimating the unbiased average usual intake of our population. The cross-sectional survey and descriptive nature of the associations limit causal inference. The lack of adjustment for multiple comparisons and the confidence intervals for coefficients and predictions should be considered when reading the associations. Although PNIG limits are useful references for surveillance and public health, evidence about their applicability to children under 3 years-old is still limited, particularly for total and saturated fat intake.

Despite these limitations, this study provides new evidence about the critical nutrient intake in Peruvian children, and provides a quantitative baseline for future surveillance, evaluation and policy formulation.

Taken together, these results show that, even when population medians are within recommended limits, a substantial proportion of Peruvian children in early infancy remains exposed to excessive intakes of critical nutrients, particularly sodium. Also, these findings suggest that the exposure to free sugars and sodium in this age group does not exclusively depend on ultra-processed foods, but also from widely extended domestic culinary practices. This study provides the first national representative baseline for the monitoring of critical nutrient intake of early infancy in Peru. It underscores the need to extend integrated strategies combining food regulation and nutritional education with actions targeting the domestic practices of infant feeding.

Individuals outside the whiskers are plotted individually. Individuals at zero are spread proportionally to the proportion of zero values. The box width is proportional to the proportion of non-zero values. Since most trans fat are zeroes, its box is of negligible height, its gray confidence shadow is large, and its zeroes are spread at the bottom. All estimates are weighed and adjusted for the complex sample design.

## Data Availability

All data produced are available online at https://github.com/vipermcs/pdata/blob/main/NUTCRI12026.zip

## References

1. Lubbe SCC van der, Moberg ME, Aluquin D, Zhou Y, Lenox H Abdullah, et al. Global, regional, and national burden of road injuries 1990–2023: a systematic analysis for the Global Burden of Disease Study 2023. The Lancet Public Health. 2026 Jul 20;0(0). doi:10.1016/S2468-2667(26)00141-6 PubMed PMID: 42476159.

2. United Nations Sustainable Development Solutions Network (SDSN). Indicators and a Monitoring Framework for the Sustainable Development Goals [Internet]. SDSN; 2015 Jun [cited 2024 Nov 17]. Available from: https://sdgs.un.org/publications/indicators-and-monitoring-framework-sustainable-development-goals-17958

3. Budreviciute A, Damiati S, Sabir DK, Onder K, Schuller-Goetzburg P, Plakys G, et al. Management and Prevention Strategies for Non-communicable Diseases (NCDs) and Their Risk Factors. Front Public Health. 2020;8:574111. doi:10.3389/fpubh.2020.574111 PubMed PMID: 33324597; PubMed Central PMCID: PMC7726193.

4. Kontis V, Mathers CD, Bonita R, Stevens GA, Rehm J, Shield KD, et al. Regional contributions of six preventable risk factors to achieving the 25 × 25 non-communicable disease mortality reduction target: a modelling study. Lancet Glob Health. 2015 Dec;3(12):e746–757. doi:10.1016/S2214-109X(15)00179-5 PubMed PMID: 26497599.

5. Martini D, Godos J, Bonaccio M, Vitaglione P, Grosso G. Ultra-Processed Foods and Nutritional Dietary Profile: A Meta-Analysis of Nationally Representative Samples. Nutrients. 2021 Oct;13(10):3390. doi:10.3390/nu13103390

6. Micek A, Godos J, Grosso G. Nutrient and energy contribution of ultra-processed foods in the diet of nations: a meta-analysis. Eur J Public Health. 2021 Oct 1;31(Supplement_3):ckab164.418. doi:10.1093/eurpub/ckab164.418

7. Jakobsen DD, Brader L, Bruun JM. Association between Food, Beverages and Overweight/Obesity in Children and Adolescents-A Systematic Review and Meta-Analysis of Observational Studies. Nutrients. 2023 Feb 2;15(3):764. doi:10.3390/nu15030764 PubMed PMID: 36771470; PubMed Central PMCID: PMC9920526.

8. Nguyen M, Jarvis SE, Tinajero MG, Yu J, Chiavaroli L, Mejia SB, et al. Sugar-sweetened beverage consumption and weight gain in children and adults: a systematic review and meta-analysis of prospective cohort studies and randomized controlled trials. Am J Clin Nutr. 2023 Jan;117(1):160–74. doi:10.1016/j.ajcnut.2022.11.008 PubMed PMID: 36789935.

9. De Amicis R, Mambrini SP, Pellizzari M, Foppiani A, Bertoli S, Battezzati A, et al. Ultra-processed foods and obesity and adiposity parameters among children and adolescents: a systematic review. Eur J Nutr. 2022 Aug;61(5):2297–311. doi:10.1007/s00394-022-02873-4 PubMed PMID: 35322333; PubMed Central PMCID: PMC8942762.

10. Zhou Z, Chen Q, Li Z, Zhang S, Parra-Soto S, Wang A, et al. Genetic predisposition to high BMI, ultra-processed food consumptions in childhood, and adiposity in young adulthood: a 17-year prospective cohort study of 3061 individuals. BMC Med. 2026 Apr 16;24(1):251. doi:10.1186/s12916-026-04764-5 PubMed PMID: 41992213; PubMed Central PMCID: PMC13088704.

11. Limpijankit T, Vathesatogkit P, Matchariyakul D, Wiriyatanakorn S, Siriyotha S, Thakkinstian A, et al. Causal relationship of excess body weight on cardiovascular events through risk factors. Sci Rep. 2022 Mar 28;12(1):5269. doi:10.1038/s41598-022-08812-x PubMed PMID: 35347154; PubMed Central PMCID: PMC8960828.

12. Zhang B, Pu L, Zhao T, Wang L, Shu C, Xu S, et al. Global Burden of Cardiovascular Disease from 1990 to 2019 Attributable to Dietary Factors. J Nutr. 2023 Jun;153(6):1730–41. doi:10.1016/j.tjnut.2023.03.031 PubMed PMID: 37003507.

13. Park WY, Yiannakou I, Petersen JM, Hoffmann U, Ma J, Long MT. Sugar-Sweetened Beverage, Diet Soda, and Nonalcoholic Fatty Liver Disease Over 6 Years: The Framingham Heart Study. Clin Gastroenterol Hepatol. 2022 Nov;20(11):2524–2532.e2. doi:10.1016/j.cgh.2021.11.001 PubMed PMID: 34752964; PubMed Central PMCID: PMC9236136.

14. Imamura F, O’Connor L, Ye Z, Mursu J, Hayashino Y, Bhupathiraju SN, et al. Consumption of sugar sweetened beverages, artificially sweetened beverages, and fruit juice and incidence of type 2 diabetes: systematic review, meta-analysis, and estimation of population attributable fraction. BMJ. 2015 Jul 21;351:h3576. doi:10.1136/bmj.h3576 PubMed PMID: 26199070; PubMed Central PMCID: PMC4510779.

15. Khoury N, Martínez MÁ, Garcidueñas-Fimbres TE, Pastor-Villaescusa B, Leis R, de Las Heras-Delgado S, et al. Ultraprocessed Food Consumption and Cardiometabolic Risk Factors in Children. JAMA Netw Open. 2024 May 1;7(5):e2411852. doi:10.1001/jamanetworkopen.2024.11852 PubMed PMID: 38758555; PubMed Central PMCID: PMC11102022.

16. Imamura F, Micha R, Khatibzadeh S, Fahimi S, Shi P, Powles J, et al. Dietary quality among men and women in 187 countries in 1990 and 2010: a systematic assessment. Lancet Glob Health. 2015 Mar;3(3):e132–142. doi:10.1016/S2214-109X(14)70381-X PubMed PMID: 25701991; PubMed Central PMCID: PMC4342410.

17. World Health Organization (WHO), Food and Agriculture Organization (FAO). Diet, nutrition, and the prevention of chronic diseases: report of a WHO-FAO Expert Consultation; [Joint WHO-FAO Expert Consultation on Diet, Nutrition, and the Prevention of Chronic Diseases, 2002, Geneva, Switzerland] [Internet]. Geneva: World Health Organization; 2003. 149 p. (WHO technical report series; no. 916). Available from: https://www.who.int/dietphysicalactivity/publications/trs916/en/

18. Pan American Health Organization (PAHO), World Health Organization (WHO). Pan American Health Organization Nutrient Profile Model [Internet]. Washington, DC, USA: PAHO/WHO; 2016 [cited 2023 Mar 19]. Available from: https://iris.paho.org/handle/10665.2/18621

19. World Health Organization, Nutrition for Health and Development. Guideline: Sugars intake for adults and children [Internet]. Geneva, CH: WHO; 2015 [cited 2019 Feb 11]. Available from: https://www.who.int/nutrition/publications/guidelines/sugars_intake/en/

20. World Health Organization (WHO). Guideline: Sodium intake for adults and children [Internet]. Geneva, CH: WHO; 2012 [cited 2023 May 29]. Available from: https://www.who.int/publications-detail-redirect/9789241504836

21. World Health Organization (WHO). Nutrient and promotion profile model: supporting appropriate promotion of food products for infants and young children 6–36 months in the WHO European Region [Internet]. Geneva, CH: WHO; 2022 Nov [cited 2026 Jun 5]. Available from: https://www.who.int/europe/publications/i/item/WHO-EURO-2022-6681-46447-67287

22. Food and Agriculture Organization of the United Nations, editor. Fats and fatty acids in human nutrition: report of an expert consultation: 10-14 November 2008, Geneva [Internet]. Rome: Food and Agriculture Organization of the United Nations; 2010. 166 p. (FAO food and nutrition paper; no. 91). Available from: https://www.fao.org/fileadmin/user_upload/nutrition/docs/requirements/fatsandfattacidsreport.pdf

23. Najdi N, Jung C, Castañeda-Gutiérrez E, Michalski MC, Beraud V, the French-speaking Pediatric Hepatology G and NG (GFHGNP), et al. Lipid intake in infants from birth to 3 years old: review of current guidelines and knowledge gaps. Nutrition Research Reviews. 2025 Dec;38(2):989–1005. doi:10.1017/S095442242510019X

24. Monteiro CA, Cannon G, Lawrence M, Louzada ML da C, Machado PP. Ultra-processed foods, diet quality, and health using the NOVA classification system [Internet]. Rome, IT: FAO; 2019 [cited 2023 Dec 16]. Available from: https://www.fao.org/documents/card/en?details=CA5644EN/

25. Popkin BM, Laar A. Nutrition transition’s latest stage: Are ultra-processed food increases in low- and middle-income countries dooming our preschoolers’ diets and future health? Pediatr Obes. 2025 May;20(5):e70002. doi:10.1111/ijpo.70002 PubMed PMID: 40012243; PubMed Central PMCID: PMC12001308.

26. Shinsugi C, Takimoto H. Food Consumption Trends in Japanese Children and Adolescents: The National Health and Nutrition Survey, 2001-2019. Foods. 2025 Apr 17;14(8):1392. doi:10.3390/foods14081392 PubMed PMID: 40282793; PubMed Central PMCID: PMC12027389.

27. Camara AO da, Rodrigues LG, Ferreira T da S, Moraes OMG de. Sodium found in processed cow milk and estimated intake by infants. J Pediatr (Rio J). 2021;97(6):665–9. doi:10.1016/j.jped.2021.02.003 PubMed PMID: 33722532; PubMed Central PMCID: PMC9432180.

28. Whalan S, Pannu PK, Pretorius RA, Scherini AJJ, Gregory S, Prescott SL, et al. ORIGINS: Nutritional Profile of Children Aged One Year in a Longitudinal Birth Cohort. Nutrients. 2025 May 1;17(9):1566. doi:10.3390/nu17091566 PubMed PMID: 40362875; PubMed Central PMCID: PMC12073640.

29. Lara-Castor L, Micha R, Cudhea F, Miller V, Shi P, Zhang J, et al. Intake of sugar sweetened beverages among children and adolescents in 185 countries between 1990 and 2018: population based study. BMJ. 2024 Aug 7;386:e079234. doi:10.1136/bmj-2024-079234 PubMed PMID: 39111807; PubMed Central PMCID: PMC11305379.

30. Walton J, Bell H, Re R, Nugent AP. Current perspectives on global sugar consumption: definitions, recommendations, population intakes, challenges and future direction. Nutr Res Rev. 2023 Jun;36(1):1–22. doi:10.1017/S095442242100024X PubMed PMID: 34369326.

31. Azaïs-Braesco V, Sluik D, Maillot M, Kok F, Moreno LA. A review of total & added sugar intakes and dietary sources in Europe. Nutr J. 2017 Jan 21;16(1):6. doi:10.1186/s12937-016-0225-2 PubMed PMID: 28109280; PubMed Central PMCID: PMC5251321.

32. Newens KJ, Walton J. A review of sugar consumption from nationally representative dietary surveys across the world. J Hum Nutr Diet. 2016 Apr;29(2):225–40. doi:10.1111/jhn.12338 PubMed PMID: 26453428; PubMed Central PMCID: PMC5057348.

33. Harika RK, Cosgrove MC, Osendarp SJM, Verhoef P, Zock PL. Fatty acid intakes of children and adolescents are not in line with the dietary intake recommendations for future cardiovascular health: a systematic review of dietary intake data from thirty countries. Br J Nutr. 2011 Aug;106(3):307–16. doi:10.1017/S0007114511001528 PubMed PMID: 21554818.

34. Rios-Leyvraz M, Jendly M, Ortega N, da Costa BR, Chiolero A. Worldwide and time trends in sodium and potassium intakes in children and adolescents: a systematic review and meta-analysis. BMJ Nutr Prev Health. 2025;8(1):e001016. doi:10.1136/bmjnph-2024-001016 PubMed PMID: 40771492; PubMed Central PMCID: PMC12322561.

35. Fisberg M, Kovalskys I, Gómez G, Rigotti A, Sanabria LYC, García MCY, et al. Total and Added Sugar Intake: Assessment in Eight Latin American Countries. Nutrients. 2018 Mar 22;10(4):389. doi:10.3390/nu10040389 PubMed PMID: 29565308; PubMed Central PMCID: PMC5946174.

36. Saavedra-Garcia L, Meza-Hernández M, Yabiku-Soto K, Hernández-Vásquez A, Kesar HV, Mejia-Victorio C, et al. Oferta y publicidad de alimentos y bebidas en instituciones educativas y entornos escolares de Lima Metropolitana. Un estudio exploratorio [Food and beverage supply and advertising in schools and their surroundings in Metropolitan Lima. An exploratory study]. Rev Peru Med Exp Salud Publica. 2020;37(4):726–32. doi:10.17843/rpmesp.2020.374.5838 PubMed PMID: 33566915.

37. Torres-Schiaffino D, Saavedra-Garcia L. Relationship between Marketing to Children on Food Labeling and Critical Nutrient Content in Processed and Ultra-Processed Products Sold in Supermarkets in Lima, Peru. Nutrients. 2020 Nov 28;12(12):3666. doi:10.3390/nu12123666 PubMed PMID: 33260508; PubMed Central PMCID: PMC7760847.

38. Meza-Hernández M, Yabiku-Soto K, Saavedra-Garcia L, Diez-Canseco F. Declaración de información nutricional en el etiquetado de bebidas y alimentos procesados y ultraprocesados ofertados en una cadena de supermercados de Lima en el 2022 [Nutritional information on the labels of processed and ultra-processed foods and beverages marketed in a supermarket chain in Lima in 2022]. Rev Peru Med Exp Salud Publica. 2023;40(2):141–9. doi:10.17843/rpmesp.2023.402.12714 PubMed PMID: 38232260; PubMed Central PMCID: PMC10953672.

39. Miranda-Cuadros M, Campos-Sánchez M, Cediel Giraldo G, Louzada ML da C, Marrón-Ponce JA. Contribución energética de los alimentos ultraprocesados en niños peruanos [Energy contribution from ultra processed foods in peruvian children]. Revista Peruana de Medicina Experimental y Salud Pública. 2025 Sep 29;42(3):240–51. doi:10.17843/rpmesp.2025.423.14339

40. Campos-Sánchez M, Ricaldi-Sueldo R, Miranda-Cuadros M, Equipo MONIN. Diseño del Monitoreo Nacional de Indicadores Nutricionales (MONIN), Peru 2007-2010]. Rev Peru Med Exp Salud Publica. 2011 Jun;28(2):210–21. PubMed PMID: 21845300.

41. Vigilancia Alimentaria y Nutricional - VIANEV - niños menores de 36 meses - 2015 | Plataforma Nacional de Datos Abiertos [Internet]. [cited 2026 Aug 27]. Available from: https://www.datosabiertos.gob.pe/dataset/vigilancia-alimentaria-y-nutricional-vianev-ni%C3%B1os-menores-de-36-meses-2015

42. Encuesta VIANEV niños 2016. Estado nutricional, consumo de LM y consumo de alimentos. INS-CENAN | Plataforma Nacional de Datos Abiertos [Internet]. [cited 2026 Aug 27]. Available from: https://www.datosabiertos.gob.pe/dataset/encuesta-vianev-ni%C3%B1os-2016-estado-nutricional-consumo-de-lm-y-consumo-de-alimentos-ins-cenan

43. Encuesta VIANEV 2019. Estado nutricional y consumo de alimentos del niño menor de 5 años de la Encuesta Vigilancia Alimentaria y Nutricional por Etapas de Vida - VIANEV 2019 | Plataforma Nacional de Datos Abiertos [Internet]. [cited 2026 Aug 27]. Available from: https://www.datosabiertos.gob.pe/dataset/encuesta-vianev-2019-estado-nutricional-y-consumo-de-alimentos-del-ni%C3%B1o-menor-de-5-a%C3%B1os-de

44. Moshfegh AJ, Rhodes DG, Baer DJ, Murayi T, Clemens JC, Rumpler WV, et al. The US Department of Agriculture Automated Multiple-Pass Method reduces bias in the collection of energy intakes. Am J Clin Nutr. 2008 Aug;88(2):324–32. doi:10.1093/ajcn/88.2.324 PubMed PMID: 18689367.

45. Reyes García M, Gómez-Sanchez Prieto I, Espinoza Barrientos C. Tablas peruanas de composición de alimentos [Internet]. Instituto Nacional de Salud; 2017 [cited 2018 Aug 29]. Available from: http://repositorio.ins.gob.pe/handle/INS/1034

46. Asociación Benéfica Prisma. Análisis Nutricional de la Dieta según Requerimientos y Adecuación (ANDREA®). Lima, PE: Prisma; 2003.

47. Monteiro CA, Cannon G, Levy RB, Moubarac JC, Louzada ML, Rauber F, et al. Ultra-processed foods: what they are and how to identify them. Public Health Nutr. 2019 Feb 12;1–6. doi:10.1017/S1368980018003762 PubMed PMID: 30744710.

48. Gigandet S. Open Food Facts [Internet]. 2021 [cited 2021 Jun 23]. Open Food Facts - World. Available from: https://world.openfoodfacts.org

49. Montes Jave C. Base Compilada de Composición de Alimentos. Lima, PE: INS/CENAN; 2023.

50. Food and Agriculture Organization (FAO). Human energy requirements - Report of a Joint FAO/WHO/UNU Expert Consultation Rome, 17–24 October 2001 [Technical Report] [Internet]. Rome, IT: FAO; 2004. Technical Report no.: 1. Available from: http://www.fao.org/publications/card/es/c/e1faed04-3a4c-558d-8ec4-76a1a7323dcc/

51. McCullagh P, Nelder JA. Generalized Linear Models. 2nd ed. Boca Raton, FL: Chapman and Hall/CRC; 1989. 532 p.

52. Hartig F. DHARMa | Diagnostics for HierArchical Regression Models [Internet]. 2022 [cited 2021 Nov 28]. Available from: http://florianhartig.github.io/DHARMa/

53. Lumley T. Complex surveys: a guide to analysis using R. Hoboken, N.J: John Wiley; 2010. 276 p. (Wiley series in survey methodology).

54. López-Olmedo N, Carriquiry AL, Rodríguez-Ramírez S, Ramírez-Silva I, Espinosa-Montero J, Hernández-Barrera L, et al. Usual Intake of Added Sugars and Saturated Fats Is High while Dietary Fiber Is Low in the Mexican Population. J Nutr. 2016 Sep;146(9):1856S–65S. doi:10.3945/jn.115.218214 PubMed PMID: 27511932.

55. Berón C, Toledo C, Köncke F, Klaczko I, Carriquiry A, Cediel G, et al. Productos procesados y ultraprocesados y su relación con la calidad de la dieta en niños [Produtos processados e ultraprocessados e sua relação com a qualidade da dieta em crianças] [Processed and ultra-processed products and their relationship to quality of diet in children]. Rev Panam Salud Publica. 2022;46:e67. doi:10.26633/RPSP.2022.67 PubMed PMID: 35855442; PubMed Central PMCID: PMC9288221.

56. Cediel G, Reyes M, da Costa Louzada ML, Martinez Steele E, Monteiro CA, Corvalán C, et al. Ultra-processed foods and added sugars in the Chilean diet (2010). Public Health Nutr. 2018 Jan;21(1):125–33. doi:10.1017/S1368980017001161 PubMed PMID: 28625223.

57. Neri D, Martinez-Steele E, Monteiro CA, Levy RB. Consumption of ultra-processed foods and its association with added sugar content in the diets of US children, NHANES 2009-2014. Pediatr Obes. 2019 Dec;14(12):e12563. doi:10.1111/ijpo.12563 PubMed PMID: 31364315.

58. Bueno MB, Fisberg RM, Maximino P, Rodrigues G de P, Fisberg M. Nutritional risk among Brazilian children 2 to 6 years old: a multicenter study. Nutrition. 2013 Feb;29(2):405–10. doi:10.1016/j.nut.2012.06.012 PubMed PMID: 23312762.

59. Anater AS, Hampton JC, Lopes T do VC, Giuntini EB, Campos VC, Harnack LJ, et al. Nutrient Intakes among Brazilian Children Need Improvement and Show Differences by Region and Socioeconomic Level. Nutrients. 2022 Jan 22;14(3):485. doi:10.3390/nu14030485 PubMed PMID: 35276843; PubMed Central PMCID: PMC8837958.

60. Araya C, Corvalán C, Cediel G, Taillie LS, Reyes M. Ultra-Processed Food Consumption Among Chilean Preschoolers Is Associated With Diets Promoting Non-communicable Diseases. Front Nutr. 2021;8:601526. doi:10.3389/fnut.2021.601526 PubMed PMID: 33842518; PubMed Central PMCID: PMC8032866.

61. Spaniol AM, da Costa THM, Souza A de M, Gubert MB. Early consumption of ultra-processed foods among children under 2 years old in Brazil. Public Health Nutr. 2021 Aug;24(11):3341–51. doi:10.1017/S1368980020004759 PubMed PMID: 33222721; PubMed Central PMCID: PMC10195384.

62. Roselló-Araya M, Núñez-Rivas HP, Blanco-Metzler A, Galicia Cano L, Claro R, Victoria-Restrepo JE, et al. [Energy and sodium content of foods reported in the National Household Income and Expenditure Survey 2018–2019, Costa Rica, according to the NOVA classificationAporte energético e teor de sódio dos alimentos informados na Pesquisa Nacional de Renda e Despesa Domiciliar 2018-2019 da Costa Rica, de acordo a classificação NOVA.]. Rev Panam Salud Publica. 2025;49:e73. doi:10.26633/RPSP.2025.73 PubMed PMID: 40693259; PubMed Central PMCID: PMC12275719.

63. Fernandes Nilson EA, Pearson-Stuttard J, Collins B, Guzman-Castillo M, Capewell S, O’Flaherty M, et al. Estimated health and economic effects of different salt reduction strategies on cardiovascular disease in Brazil: a microsimulation analysis. Sci Rep. 2026 Apr 30. doi:10.1038/s41598-026-49991-1 PubMed PMID: 42062423.

64. Ricklefs-Johnson K, Pikosky MA, Cifelli CJ, Fulgoni K, Fulgoni VL, Agarwal S. Assessment of Milk and Beverage Intake Trends During Preschool Age and Modeling the Nutritional Impact of Replacing Nondairy Caloric Beverages with Milk. Curr Dev Nutr. 2024 Sep;8(9):104436. doi:10.1016/j.cdnut.2024.104436 PubMed PMID: 39279785; PubMed Central PMCID: PMC11402051.

65. NCD Risk Factor Collaboration (NCD-RisC). Obesity rise plateaus in developed nations and accelerates in developing nations. Nature. 2026 May;653(8114):510–8. doi:10.1038/s41586-026-10383-0 PubMed PMID: 42129527; PubMed Central PMCID: PMC13171639.

66. Torre AC da CD, Milbratz BA, Segheto W, Toloni MH de A, Lima DB. Associations between food deserts, food swamps, and ultra-processed food intake in childhood. Rev Paul Pediatr. 44:e2025107. doi:10.1590/1984-0462/2026/44/2025107 PubMed PMID: 42138830; PubMed Central PMCID: PMC13167067.

67. Robert RC, Penny ME, Barbagelatta G, Gainer SA. Feeding Homemade Sugar Sweetened Beverages in Addition to Breastfeeding: Survey Results from Caregivers of Infants and Young Children in Peri-Urban Lima, Peru. Matern Child Health J. 2023 Dec 1;27(12):2105–12. doi:10.1007/s10995-023-03668-7

68. Morel K, Nichols K, Nong Y, Charles N, Price S, Taveras E, et al. Parental and Provider Perceptions of Sugar-Sweetened Beverage Interventions in the First 1000 Days: A Qualitative Study. Acad Pediatr. 2019;19(7):748–55. doi:10.1016/j.acap.2019.01.004 PubMed PMID: 30677540; PubMed Central PMCID: PMC6642844.

69. Valladares Escobedo CT, Lázaro Serrano ML, Mauricio Córdova AG. Guías alimentarias para niñas y niños menores de 2 años de edad [Internet]. Lima, PE: MINSA; 2021 Jul [cited 2026 Jun 5]. Available from: https://www.gob.pe/institucion/minsa/informes-publicaciones/3149408-guias-alimentarias-para-ninas-y-ninos-menores-de-2-anos-de-edad

70. WHO Guideline for complementary feeding of infants and young children 6-23 months of age [Internet]. [cited 2026 May 25]. Available from: https://www.who.int/publications/i/item/9789240081864

71. Mennella JA. Ontogeny of taste preferences: basic biology and implications for health. Am J Clin Nutr. 2014 Mar;99(3):704S–11S. doi:10.3945/ajcn.113.067694 PubMed PMID: 24452237; PubMed Central PMCID: PMC3927698.

72. De Cosmi V, Scaglioni S, Agostoni C. Early Taste Experiences and Later Food Choices. Nutrients. 2017 Feb 4;9(2):107. doi:10.3390/nu9020107 PubMed PMID: 28165384; PubMed Central PMCID: PMC5331538.

73. Liem DG. Infants’ and Children’s Salt Taste Perception and Liking: A Review. Nutrients. 2017 Sep 13;9(9):1011. doi:10.3390/nu9091011 PubMed PMID: 28902163; PubMed Central PMCID: PMC5622771.

74. Cartagena DC, Ameringer SW, McGrath J, Jallo N, Masho SW, Myers BJ. Factors Contributing to Infant Overfeeding with Hispanic Mothers. Journal of Obstetric, Gynecologic & Neonatal Nursing. 2014 Mar 1;43(2):139–59. doi:10.1111/1552-6909.12279

75. Foterek K, Buyken AE, Bolzenius K, Hilbig A, Nöthlings U, Alexy U. Commercial complementary food consumption is prospectively associated with added sugar intake in childhood. Br J Nutr. 2016 Jun;115(11):2067–74. doi:10.1017/S0007114516001367 PubMed PMID: 27079145.

76. Mulet-Cabero AI, Torres-Gonzalez M, Geurts J, Rosales A, Farhang B, Marmonier C, et al. The Dairy Matrix: Its Importance, Definition, and Current Application in the Context of Nutrition and Health. Nutrients. 2024 Aug 31;16(17):2908. doi:10.3390/nu16172908 PubMed PMID: 39275224; PubMed Central PMCID: PMC11397276.

77. Lo HWH, Prashad M, Duncan AM, Ann Vallis L, Haines J, Ma DWL, et al. Associations between Saturated Fat from Single Dairy Foods and Body Composition in Young Canadian Children. Can J Diet Pract Res. 2025 Dec 1;86(4):159–65. doi:10.3148/cjdpr-2025-009 PubMed PMID: 40237196.

78. Perú, Congreso de la República. Ley de promoción de la alimentación saludable para niños, niñas y adolescentes. 30021. 2013 May 17.

79. Diez-Canseco F, Cavero V, Alvarez Cano J, Saavedra-Garcia L, Taillie LS, Dillman Carpentier FR, et al. Design and approval of the nutritional warnings’ policy in Peru: Milestones, key stakeholders, and policy drivers for its approval. PLOS Glob Public Health. 2023;3(6):e0001121. doi:10.1371/journal.pgph.0001121 PubMed PMID: 37327194; PubMed Central PMCID: PMC10275441.

80. Scrinis G, Popkin BM, Corvalan C, Duran AC, Nestle M, Lawrence M, et al. Policies to halt and reverse the rise in ultra-processed food production, marketing, and consumption. Lancet. 2025 Dec 6;406(10520):2685–702. doi:10.1016/S0140-6736(25)01566-1 PubMed PMID: 41270767.

81. Smith L, Bercholz M, Popkin B, Rebolledo N, Reyes M, Corvalán C. Decreases in purchases of energy, sodium, sugar, and saturated fat 3 years after implementation of the Chilean food labeling and marketing law: An interrupted time series analysis. PLoS Med. 2024 Sep 27;21(9):e1004463. doi:10.1371/journal.pmed.1004463 PubMed PMID: 39331649; PubMed Central PMCID: PMC11432892.

82. Silva-Santos T, Moreira P, Pinho O, Padrão P, Abreu S, Esteves S, et al. Impact of an Innovative Equipment to Monitor and Control Salt Usage during Cooking at Home on Salt Intake and Blood Pressure-Randomized Controlled Trial iMC SALT. Nutrients. 2021 Dec 21;14(1):8. doi:10.3390/nu14010008 PubMed PMID: 35010881; PubMed Central PMCID: PMC8746390.

83. Baratto PS, Hoffman DJ, Valmórbida JL, Leffa PS, Feldens CA, Vitolo MR. Effectiveness of an Intervention to Prevent Ultra-Processed Foods and Added Sugar in the First Year of Life: A Multicentre Randomised Controlled Trial in Brazil. J Hum Nutr Diet. 2025 Feb;38(1):e70022. doi:10.1111/jhn.70022 PubMed PMID: 39957417; PubMed Central PMCID: PMC11831244.

84. O’Connor A, Buffini M, Nugent AP, Kehoe L, Flynn A, Walton J, et al. A food-exchange model for achieving the recommended dietary intakes for saturated fat in Irish children: analysis from the cross-sectional National Children’s Food Survey II. Public Health Nutr. 2024 May 3;27(1):e140. doi:10.1017/S1368980024000971 PubMed PMID: 38698582; PubMed Central PMCID: PMC11625449.

85. Trumbo PR, Drewnowski A. Perspective: What is the Likely Impact of the Proposed Food and Drug Administration Front-of-Package Criteria on the Labeling of Foods? Curr Dev Nutr. 2026 Feb;10(2):107638. doi:10.1016/j.cdnut.2026.107638 PubMed PMID: 41705134; PubMed Central PMCID: PMC12907835.

