## Supplement for "Critical Nutrient Intake according to Food and Nova Groups in Peruvian 6-35 mo. Children"

### Supplement for the manuscript<br>Critical Nutrient Intake according to Food and Nova Groups in Peruvian 6-35 mo. Children

M. Miranda, C. Batis, G. Cediel, C. Corvalán, E. Jacoby, M. Campos

Mon Dec 14 21:56:59 2026

**Supplement S97 System Configuration 59**

**Supplement S98 Literature Search 64**

**Supplement S99 Extended Bibliography 65**

### Supplement S01 Classification.

#### Section S01.1 Color codes for Food Group Categories

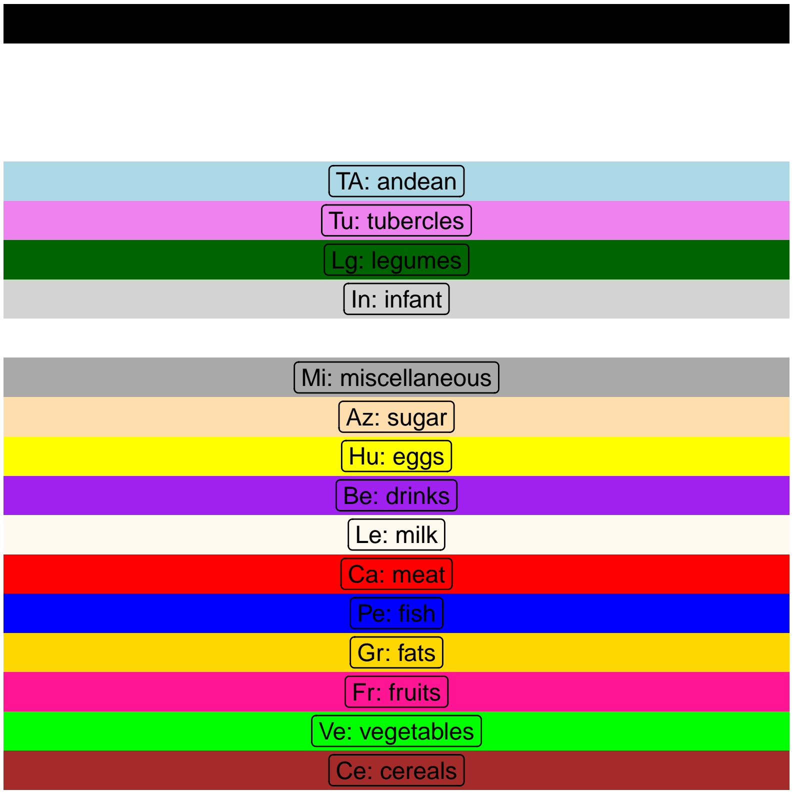

### Supplement S03 Data Analysis Methods

#### Section S03.1 Processing

The basic input file was ‘UPwork.rda’ the analytical file prepared for the previous paper (Miranda et al. 2025).

The consolidated food composition table for that paper was extended with ‘bdcap_2022_p4.dta’, a compiled food composition table containing critical nutrient data (Montes 2023). This was further extended with ‘tabla de etiquetas nutrientes criticos ok.xlsx’, a set of composition data obtained by the VIANEV field teams.

The composition data for free sugars was adjusted by applying the PAHO rules (PAHO 2016) for deducing from total sugars when free sugars were not directly reported. The composition data for free sugars, fats and sodium was adjusted by correcting specific foods after reviewing the data for all foods found in the surveys.

An approximate identification of foods which would be required to have front warning package labels was made for (i) the Peruvian norm (PE/Congress 2013, MINSA 2018), (ii) the PAHO profile model (PAHO 2016), and (iii) just the Nova 3 and 4 categories.

The individual food intakes were cumulated for each child. For energy and each critical nutrient the total intake per 24h for each child was computed in absolute units (kcal for energy, g for sugars and fats, mg for sodium). Relative units were also computed. For energy, the intake was divided by the FAO/WHO/UNU requirement (FAO 2004). For sugars and fats, the intake was converted to calories and divided by the energy intake. For sodium, the intake was divided by the energy intake. Thus, relative units are dimensionless, except for sodium, which are mg/kcal.

We have six outcome variables, in relative units, for energy and the critical nutrients (free sugars, total fat, saturated fat, trans fat and sodium).

#### Section S03.2 Exploration

Histograms (adjusted and weighted for the complex sampling design) for the distributions of the variables in relative units were made.

Upon noticing the asymmetric distributions, an exploration was made with histograms of simple square root and log transformations, which seemed to normalize the distributions.

A Box-Cox (Box & Cox 1964) fitting procedure was run for each outcome in a simple random sample of the expanded complex sample.

On the basis of the distributions and Box-Cox coefficients, it was decided that the variables would be transformed to square roots, except for trans fat, which would be transformed to decimal logarithms, and sodium wich would be transformed to the negative of the inverse of the fifth root. Given the large amount of zero values, trans fat would also be used as a dichotomus value, 1 or 0 according to the trans fat consumer status, yes or no.

#### Section S03.3 Estimation of Distributions

For each variable, Quartiles (including the median), Prevalence Proportions of children above the PNIG limits, except for energy, where 1.5 arbitrary limit was chosen, and Prevalence Proportions of children with zero intake were computed, adjusting and weighing for the complex sample design. Prevalence proportions were computed using the full dataset. Quartiles for free sugars and trans fat were computed excluding zero values.

Prevalences and Quartiles are invariant to the transformations. That is, those indicators computed in untransformed variables are exactly the same as the backtransformed indicators computed in transformed variables.

The descriptive tables and figures in the manuscript show the indicators in original untransformed units. The figures with variable distributions have scales with transformed spacing, while the labeling shows backtransformed numbers. Internal processing tables, such as those in the supplementary spreadsheet, may present some indicators in original and some in transformed units. Those tables have additional indicators, some of which were not used (such as arithmetic means), and some which were used in the Discussion.

#### Section S03.4 Estimation of Contributions

Untransformed absolute intakes for energy and each critical nutrient were computed for each child in total and separate categories combining the food groups and the Nova categories.

For each outcome variable, the Proportions of Total Nutrient Mass contributed by each food group by Nova category were computed as ratios, dividing the total sum of intakes in the category for all children by the total sum of intakes for all children, adjusting and weighing for the complex sample design.

#### Section S03.5 Modeling for Covariables

In order to find descriptive covariables associated with energy and critical nutrient intake, multivariable modeling GLM procedures (McCullagh & Nelder 1989) were carried out.

The main outcome indicators were the means of the transformed relative variables, with the exception of trans fat, where the outcome indicator was the proportion of non-zero intakes (that is, the proportion of consumers). Accordingly, the distribution family was gaussian, except for trans fat, where it was binomial.

The candidate covariable terms were the following:

```
## # A tibble: 8 x 2
##   oterm odtee
##   <chr> <chr>
## 1 BSEX  sex
## 2 EDM   age
## 3 EDML  age, log
## 4 PPOB  poverty
## 5 AAEN  year
## 6 FTEN2 apr-jun
## 7 FTEN3 jul-sep
## 8 FTEN4 oct-dec
```

No interactiom terms were tested. No manual or automatic term selection was done afterwards. No adjustment of p.values by multiple comparisons was performed.

For model diagnostics, we examined the quantile residuals (Dunn & Smyth 1996) using the DHARMa package (Hartig 2022), as well as the Cook distances, beta influences, leverages and covariance matrix (Li & Valliant 2009, 2011) using the svydiags package (Lumley 2010).

For visualization, predicted model estimates were computed for the final selected covariables (age, poverty, year and quarter).

Before applying this modeling strategy, three internal strategies were used:

- The strategy used in our UP paper (Miranda et al. 2025) which had trimester of the year and less extensive time terms, as well as having anthropometric scores. This strategy used a stepwise selection applied on bootstraped resamples.
- A strategy testing most interactions first, also run on bootstrap resamples. This strategy required considerable more computer time and was unstable, giving a lot of convergence warnings.
- A strategy having additional candidate covariables (metro/urban/rural), as well as their transformations and interactions, with manual selection of term groups by adjusted p.value; power transform for trans fat; and Benjamini-Hochberg adjustment for multiple comparisons. The sequence of tested terms is in TTRM filtered by gexcl zero, and the sequence of models tested is in LMRH (models M11 to M18).

The first two strategies, and some minor variations, were run while testing code syntax and efficiency. The third strategy was used for an internal draft and circulated between coauthors. However, some corrections in the free sugar and sodium content was required for some foods. Also, the additional hypotheses were proposed. To avoid redoing the manual selection step, and having discussed the modeling options, the much simpler strategy, described here, was decided upon.

#### Section S03.8 Analysis Tutorial

This section presents and explains the motivations for our choice of denominators, indicators, and transformations of the outcomes, as well as the analytical techniques used.

There are six outcomes for this study: five critical nutrient intakes and energy intakes. Our study has a descriptive approach. For each outcome we intend to (i) describe its univariate distribution, (ii) describe the food groups contributing to its intake, and (iii) incriminate its associated descriptive factors (person, place and time).

##### Univariate Indicators and Distributions

The following indicators were chosen:

- Quartiles (25, 50 and 75 percentiles). Medians are P50.
- Proportion of children whose intake is above the PNIG limit.
- Proportion of children having no intake.
- Means and Standard Deviations. They are computed but not used here.

These indicators can be computed in the untransformed variables. They can be computed in transformed variables. When they are backtransformed, their values are identical.

Percentiles do describe the distributions regardless of symmetry and shape. Prevalence Proportions are easy to understand. Proportions (or equivalent percentages) and percentiles other than the median can be somewhat overestimated when, as in our study, usual intakes are not available but spot single-day intakes. In the main paper, percentiles and proportions are barely mentioned for that reason.

##### Absolute and Relative Variables (Denominators)

The original values for the intake of each food is in mass units (generally grams, although some of the actual data maybe recorded in several household measures, like spoons, and afterwards transformed to approximately equivalent grams). For each food intake event, the corresponding intakes of several nutrients can be computed by using food composition tables). The resulting values are in units specific for each nutrient. This is the intake in absolute units.

The specified limits for critical nutrient intake (PNIG) are relative to the caloric intake. That is, the absolute values are divided by the energy intake and become relative units. For those nutrients which provide calories (like fats or sugars), the actual grams are converted to calories, so there relative units are also energy contribution fractions (expressed as proportions or percents).

Also, relative units are advised for most nutritional analysis.

##### Transformations

The natural distributions of intake for many food and nutrients does not follow a normal distribution closely enough. Some have long tails or more than one peak. While this is not a reason to forbid any indicator we may have interest in (for instance, we may wish to use averages to estimate population demand), the reliability of the estimates, specifically the bias and the distortions in confidence intervals or p values, call for special analysis techniques.

The technique we have chosen here is the power transformation. Instead of using the absolute or relative variables as such, we transform them. If the original variable is x, we find a transform $x^p$ where p is a power. The square root, for instance, is a power with p=0.5.

##### Usual Intake

The value we are using is the intake as recorded from a single 24-h recall interview. This is sometimes called spot intake or single intake. Since this variable contains the day to day variation that any single individual generally has, a much better variable is the usual intake, intended to be a sort of average intake over an extended period of time.

There are techniques to compute usual intake from field surveys, as long as random subsamples have more than one measurement taken at random days during the observed period. No such measurements are easily available for our analysis (there are some children with two random measurements, but the precision and generalizability have not yet been studied).

The implication for our analysis of spot intakes is that prevalences and percentiles are expected to be somewhat distorted.

##### Complex Sample Design

The field surveys are carried out with sampling designs that are combinations of several stages with strata and clusters. This is required for important reasons of efficiency, but it generally introduces distortion in the statistical calculations if they are carried out as it were a simple random sampling.

Nowadays statistical packages can adjust for the complex sample design, provided that we have the selection probabilities (or equivalent weights), and, preferably, the structure of the sample design (stages, strata, clusters). This is all available for the data used.

##### Mass Contributions (individual, grouped)

Our second goal is to identify the main foods and/or food groups contributing to the intake of each critical nutrient.

There are two possible indicators for this:

- An individual estimate. For each individual we could compute the fraction of all the nutrient intake divided by all the energy intake, for that individual. This individual variable could be later aggregated into indicators.
- A grouped estimate. For each nutrient, we could add all the nutrient intake from all individuals and divide it by the sum of all the energy intake from all individuals.

We have chosen the second option. It is more simple to compute and understand. We can directly use the ratio estimator for complex samples, and we will not have to summarize the individual distributions for each food category.

We must emphasize that the two options are NOT equivalent. The grouped estimate subsumes individuals which may have very high and very low intake fractions. Two populations with the same grouped intake, may have different distributions of individual intakes.

##### Modeling

A descriptive ‘analysis’ of sociodemographic factors can have some ambiguity. Generally speaking, we have a set of candidate x variables, and we want to determine which of those variables show variation of the y outcome variable (a critical nutrient intake). Roughly, we can consider the following options:

- Classic bivariable associations. For each x,y pair a bivariable statistical test is applied and an indicator summarizing the association is computed. There are several options for tests and indicators.
- Classic multiple linear association. For each y a multiple linear (or logistic) regression is applied, from which p values and b coefficients are obtained. There are also several options, GLM among them.
- Multivariable with transformations and interactions. For each y, the x are augmented with transformation and interaction terms. Transformation terms generally intend to model non linear relationships either with continuous transform terms (for instance, polynomials, logarithms, or trigonometric) or with discrete transform terms (for instance recodings or groupings). Interaction terms generally intend to

model heterogeneous relationships (for instance, if the relationship with age is different by poverty level). There are many, infinite, options for functional shapes y(x), and many options to implement the terms.

- Multiple comparison adjustment. Besides the options mentioned, carrying out several computations of p values and confidence intervals may somehow strain the probabilistic dices, potentially distorting conclusions. Several multiplicity adjustments are possible and there is some debate about their applicability, so there is also the option of no adjustment.

- Automatic selection. With the presence of several x terms, and possibly alteranative y options, the question of the selection of the appropriate sets arises. There are several options for this, including several techniques developed for machine learning. Also there is the option of no selection at all. And there is the option of manual selection, which may not be practical por large sets.

The available options are NOT equivalent. They carry variable risks of bias and imprecision. Trying several options is sometimes used as an option, but we would not recommend it, because we perceive a high risk of transparency and false positive issues.

We assert our descriptive intention in the sense of an overview of basic person, place and time candidate factors, with no immediate causal or even marker interpretation. Even in this approach, there maybe some argument about the need for nonlinearity, confounding and interactions.

By consensus of coauthors, we choose the following:

- The candidate x covariables are: age (linear and logarithmic terms), sex for Person; district poverty for Place; calendar year and quarter (discrete) for Time.

- No interaction terms are tested. No manual or automatic selection are carried out. No multiplicity adjustments are applied to p values or confidence intervals.

##### Examples with R

```r
# packages tidyverse, survey required
# Let us explore the free sugars.
# We will load the publicly available analytic data set.
load(file='./PaperCrit/salidas/D202607311406.rda')# modify for local path
# Untransformed distribution.
with(LDACx$UDAT,hist(x=AZLIG))# absolute units, no sampling weights
```

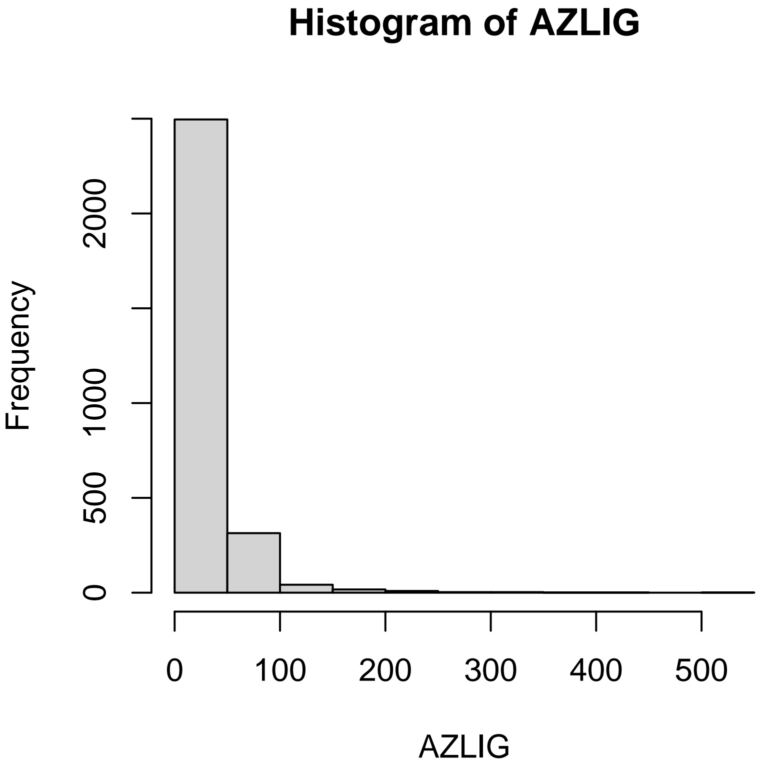

```r
with(LDACx$UDAT,hist(x=4*AZLIG/ENERC))# relative units, no sampling weights
```

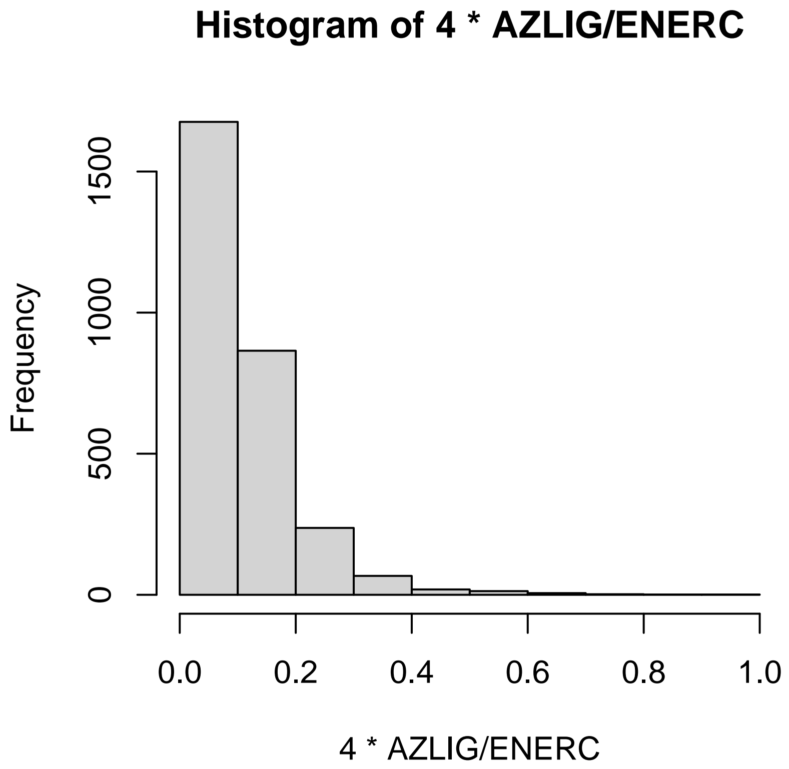

```r
with(LDACx$UDAT,hist(x=AEAZL))# precomputed relative units, no sampling weights
```

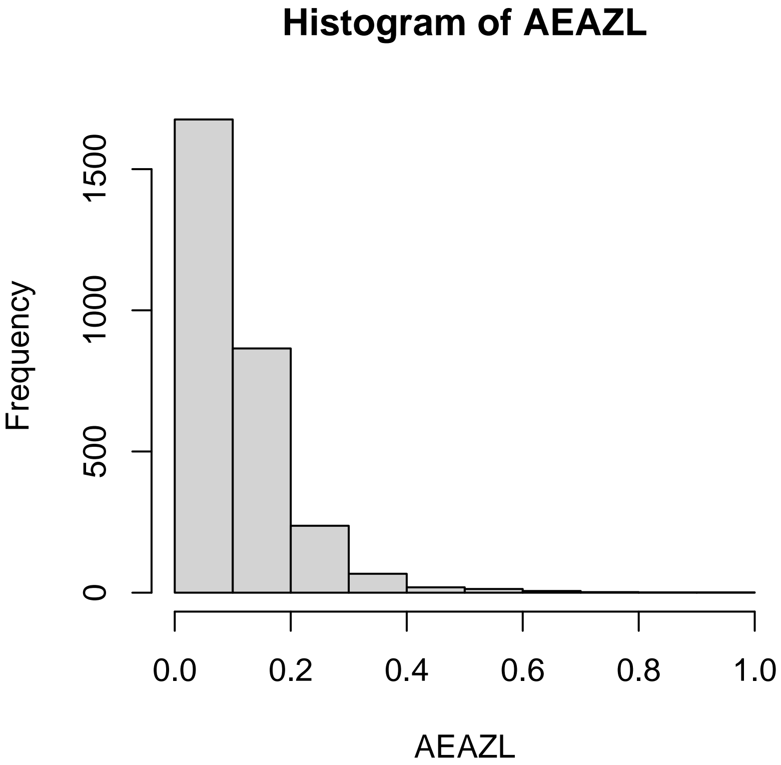

```
# Complex sample design specification
d=# dataset with time, reassembled strata and cluster variables
LDACx$UDAT|>
mutate(
BSEX=if_else(SEX=='m',1,0),
YEAR=year(FENT),
FTEN=factor(lubridate::quarter(FENT)),
GEDA=3*(EDM%/%3),
IDESP=paste0(IDENC,IDDOM,IDEST),
IDNIP=paste0(IDHOG,IDNIN)
)
s=# sample design specification
survey::svydesign(
ids=~IDCLU+IDNIP,strata=~IDESP,weights=~WPOND,
nest=TRUE,data=d
)
# Untransformed sample weighted distribution.
survey::svyhist(formula=~AEAZL,design=s)# sample weighted, untransformed
```

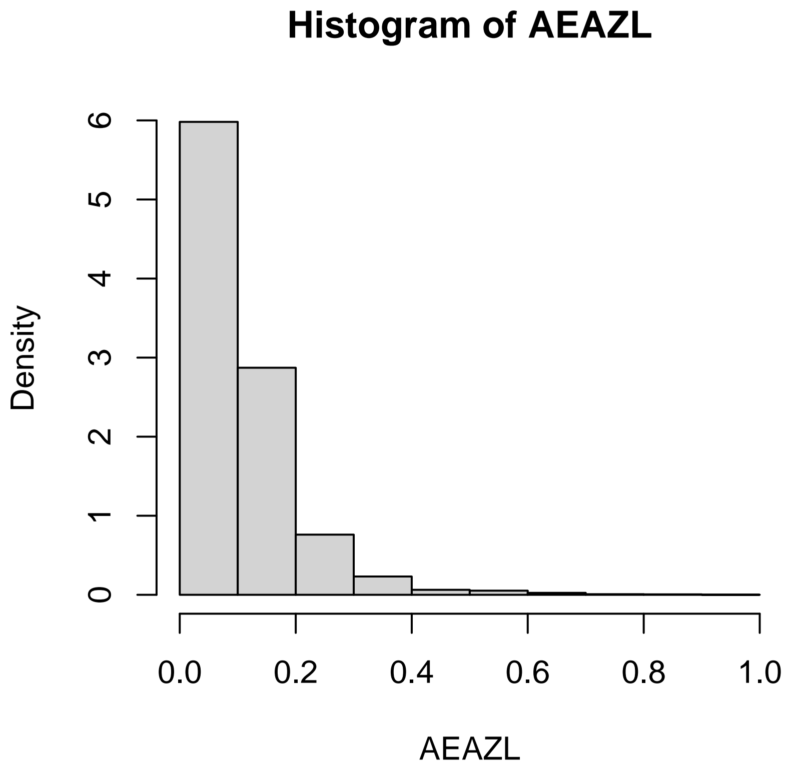

```r
survey::svymean(x=~AEAZL,design=s)#  sample weighted, untransformed
```

```
##        mean SE
## AEAZL 0.103  0
```

```r
# Square root transformation.
survey::svyhist(formula=~sqrt(AEAZL),design=s)# sample weighted, transformed
```

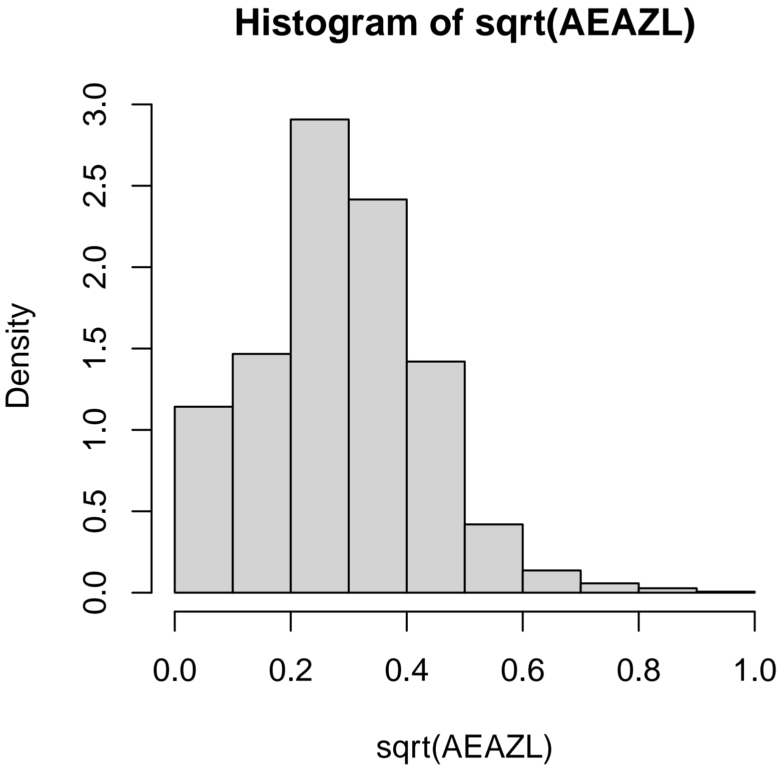

```r
m=survey::svymean(x=~sqrt(AEAZL),design=s)# sample weighted, transformed
m
```

```
##              mean SE
## sqrt(AEAZL) 0.284  0
```

```r
# Backtransformed estimates.
m^2# sample weighted, backtransformed
```

```
## sqrt(AEAZL)
##     0.08083
```

```r
confint(m)^2# sample weighted, backtransformed
```

```
##                2.5 %   97.5 %
## sqrt(AEAZL) 0.075375 0.086476
```

```r
# Prevalence proportions (distorted by this being spot intake)
survey::svymean(x=~(AEAZL==0),design=s)#  zeroes, non-consumers
```

```
##                   mean   SE
## AEAZL == 0FALSE 0.9254 0.01
## AEAZL == 0TRUE  0.0746 0.01
```

```r
survey::svymean(x=~(AEAZL>0.1),design=s)#  excess above PNIG
```

```
##                   mean   SE
## AEAZL > 0.1FALSE 0.598 0.02
## AEAZL > 0.1TRUE  0.402 0.02
```

```r
# Food contribution (precomputed, already sample weighted).
LESCx$WGRS|>filter(CNUTC=='AZLIG')# by Nova group
```

```
## # A tibble: 4 x 9
##   VNAM            XEST     XSEM IDENC     XLOW    XUPP CNUTC CNOVA CODGX
##   <chr>          <dbl>    <dbl> <chr>    <dbl>   <dbl> <chr> <dbl> <dbl>
## 1 AZLIG_A1001 0.00140  0.000610 GTOT  0.000208 0.00260 AZLIG     1     1
## 2 AZLIG_A2002 0.745    0.0145   GTOT  0.716    0.773   AZLIG     2     2
## 3 AZLIG_A3003 0.000846 0.000261 GTOT  0.000334 0.00136 AZLIG     3     3
## 4 AZLIG_A4004 0.253    0.0145   GTOT  0.225    0.282   AZLIG     4     4
```

```r
LESCx$WGRP|>filter(CNUTC=='AZLIG'&XEST>0)# by Nova and food group
```

```
## # A tibble: 16 x 9
##    VNAM               XEST        XSEM IDENC        XLOW       XUPP CNUTC CNOVA CODGX
##    <chr>             <dbl>       <dbl> <chr>       <dbl>      <dbl> <chr> <dbl> <dbl>
##  1 AZLIG_A1001 0.0000442   0.0000150   GTOT  0.0000148   0.0000735  AZLIG     1     1
##  2 AZLIG_A1006 0.00000268  0.00000119  GTOT  0.000000349 0.00000500 AZLIG     1     6
##  3 AZLIG_A1011 0.000369    0.000228    GTOT  0           0.000815   AZLIG     1    11
##  4 AZLIG_A1099 0.000989    0.000567    GTOT  0           0.00210    AZLIG     1    99
##  5 AZLIG_A2010 0.745       0.0145      GTOT  0.716       0.773      AZLIG     2    10
##  6 AZLIG_A3001 0.000841    0.000261    GTOT  0.000330    0.00135    AZLIG     3     1
##  7 AZLIG_A3005 0.00000322  0.00000318  GTOT  0           0.00000944 AZLIG     3     5
##  8 AZLIG_A3099 0.000000946 0.000000948 GTOT  0           0.00000280 AZLIG     3    99
##  9 AZLIG_A4001 0.0538      0.00481     GTOT  0.0443      0.0632     AZLIG     4     1
## 10 AZLIG_A4006 0.0000229   0.0000137   GTOT  0           0.0000498  AZLIG     4     6
## 11 AZLIG_A4007 0.0626      0.00690     GTOT  0.0491      0.0761     AZLIG     4     7
## 12 AZLIG_A4008 0.0667      0.00722     GTOT  0.0526      0.0809     AZLIG     4     8
## 13 AZLIG_A4010 0.0371      0.00573     GTOT  0.0259      0.0483     AZLIG     4    10
## 14 AZLIG_A4011 0.0198      0.00352     GTOT  0.0129      0.0267     AZLIG     4    11
## 15 AZLIG_A4013 0.0126      0.00262     GTOT  0.00745     0.0177     AZLIG     4    13
## 16 AZLIG_A4099 0.000536    0.000210    GTOT  0.000124    0.000947   AZLIG     4    99
```

```r
LESCx$WGRP|>filter(CNUTC=='AZLIG'&XEST>0)|>arrange(desc(XEST))
```

```
## # A tibble: 16 x 9
##    VNAM               XEST        XSEM IDENC        XLOW       XUPP CNUTC CNOVA CODGX
##    <chr>             <dbl>       <dbl> <chr>       <dbl>      <dbl> <chr> <dbl> <dbl>
##  1 AZLIG_A2010 0.745       0.0145      GTOT  0.716       0.773      AZLIG     2    10
##  2 AZLIG_A4008 0.0667      0.00722     GTOT  0.0526      0.0809     AZLIG     4     8
##  3 AZLIG_A4007 0.0626      0.00690     GTOT  0.0491      0.0761     AZLIG     4     7
##  4 AZLIG_A4001 0.0538      0.00481     GTOT  0.0443      0.0632     AZLIG     4     1
##  5 AZLIG_A4010 0.0371      0.00573     GTOT  0.0259      0.0483     AZLIG     4    10
##  6 AZLIG_A4011 0.0198      0.00352     GTOT  0.0129      0.0267     AZLIG     4    11
##  7 AZLIG_A4013 0.0126      0.00262     GTOT  0.00745     0.0177     AZLIG     4    13
##  8 AZLIG_A1099 0.000989    0.000567    GTOT  0           0.00210    AZLIG     1    99
##  9 AZLIG_A3001 0.000841    0.000261    GTOT  0.000330    0.00135    AZLIG     3     1
## 10 AZLIG_A4099 0.000536    0.000210    GTOT  0.000124    0.000947   AZLIG     4    99
## 11 AZLIG_A1011 0.000369    0.000228    GTOT  0           0.000815   AZLIG     1    11
## 12 AZLIG_A1001 0.0000442   0.0000150   GTOT  0.0000148   0.0000735  AZLIG     1     1
## 13 AZLIG_A4006 0.0000229   0.0000137   GTOT  0           0.0000498  AZLIG     4     6
## 14 AZLIG_A3005 0.00000322  0.00000318  GTOT  0           0.00000944 AZLIG     3     5
## 15 AZLIG_A1006 0.00000268  0.00000119  GTOT  0.000000349 0.00000500 AZLIG     1     6
## 16 AZLIG_A3099 0.000000946 0.000000948 GTOT  0           0.00000280 AZLIG     3    99
```

```r
LESCx$GRUA|>select(CODGA,GROUP,SCOL)# food groups, last two digits of VNAM
```

```
## # A tibble: 16 x 3
##    CODGA GROUP                               SCOL
##    <dbl> <chr>                               <chr>
##  1     1 cereals and derivatives             brown
##  2     2 vegetables, greens and derivatives  green
##  3     3 fruits and derivatives              deeppink
##  4     4 fats, oils and oilseeds             gold
##  5     5 fish and seafood                    blue
##  6     6 meat and derivatives                red
##  7     7 milk and derivatives                floralwhite
##  8     8 drinks, alcoholic and non-alcoholic purple
##  9     9 eggs and derivatives                yellow
## 10    10 sugar and derivatives               navajowhite
## 11    11 miscellaneous                       darkgray
## 12    13 infant food products                lightgray
## 13    14 legumes                             darkgreen
## 14    15 tubercles, roots and derivatives    violet
## 15    16 andean tubercles                    lightblue
## 16   100 other                               black
```

```r
# Sociodemographic factors.
m=# model fit, confounding removed, no interactions
survey::svyglm(
formula=sqrt(AEAZL)~EDM+log(EDM)+SEX+PPOB+YEAR+FTEN,
design=s,family=gaussian
)
summary(m)# model results
```

```
##
## Call:
## svyglm(formula = sqrt(AEAZL) ~ EDM + log(EDM) + SEX + PPOB +
##     YEAR + FTEN, design = s, family = gaussian)
##
## Survey design:
## survey::svydesign(ids = ~IDCLU + IDNIP, strata = ~IDESP, weights = ~WPOND,
##     nest = TRUE, data = d)
##
## Coefficients:
##              Estimate Std. Error t value Pr(>|t|)
## (Intercept) -5.659897   2.336719   -2.42    0.016 *
## EDM         -0.003059   0.002545   -1.20    0.230
## log(EDM)     0.082932   0.048463    1.71    0.088 .
## SEXf         0.005668   0.008833    0.64    0.521
## PPOB         0.000150   0.000276    0.54    0.586
## YEAR         0.002877   0.001165    2.47    0.014 *
## FTEN2       -0.039827   0.016068   -2.48    0.013 *
## FTEN3       -0.040546   0.016586   -2.44    0.015 *
## FTEN4       -0.032223   0.016921   -1.90    0.057 .
## ---
## Signif. codes:  0 '***' 0.001 '**' 0.01 '*' 0.05 '.' 0.1 ' ' 1
##
## (Dispersion parameter for gaussian family taken to be 0.021561)
```

```
##
## Number of Fisher Scoring iterations: 2
```

```r
# Model display.
# example with age, not significant in the model
z=
as_tibble(survey::svyby(
formula=~sqrt(AEAZL),by=~GEDA,design=s,FUN=survey::svymean# y estimates
))|>
rename(AEAZL='sqrt(AEAZL)')|># name patch
mutate(
EDM=GEDA+1.5,# covariable for x axis
SEX='m',PPOB=20,YEAR=2018,FTEN='2'# covariables fixed at 'typical' kid
)
z=bind_cols(z,as_tibble(predict(object=m,newdata=z)))# predicted
z=
z|>
mutate(
lsam=AEAZL,
lest=link,
llow=link-1.96*SE,
lupp=link+1.96*SE
)|>
mutate(across(lsam:lupp,~.^2))# backtransformed
z
```

```
## # A tibble: 10 x 14
##     GEDA AEAZL     se   EDM SEX    PPOB  YEAR FTEN   link     SE   lsam   lest   llow   lupp
##    <dbl> <dbl>  <dbl> <dbl> <chr> <dbl> <dbl> <chr> <dbl>  <dbl>  <dbl>  <dbl>  <dbl>  <dbl>
##  1     6 0.243 0.0188   7.5 m        20  2018 2     0.253 0.0159 0.0590 0.0638 0.0490 0.0805
##  2     9 0.268 0.0112  10.5 m        20  2018 2     0.271 0.0113 0.0716 0.0736 0.0620 0.0862
##  3    12 0.278 0.0148  13.5 m        20  2018 2     0.283 0.0112 0.0770 0.0801 0.0681 0.0930
##  4    15 0.278 0.0136  16.5 m        20  2018 2     0.290 0.0118 0.0774 0.0844 0.0714 0.0984
##  5    18 0.317 0.0132  19.5 m        20  2018 2     0.295 0.0122 0.101  0.0871 0.0736 0.102
##  6    21 0.297 0.0119  22.5 m        20  2018 2     0.298 0.0122 0.0883 0.0887 0.0750 0.104
##  7    24 0.274 0.0152  25.5 m        20  2018 2     0.299 0.0122 0.0750 0.0894 0.0757 0.104
##  8    27 0.314 0.0141  28.5 m        20  2018 2     0.299 0.0125 0.0988 0.0895 0.0754 0.105
##  9    30 0.287 0.0144  31.5 m        20  2018 2     0.298 0.0132 0.0824 0.0889 0.0741 0.105
## 10    33 0.295 0.0108  34.5 m        20  2018 2     0.297 0.0147 0.0870 0.0880 0.0716 0.106
```

```r
# exploratory display
ggplot(data=z)+
geom_ribbon(mapping=aes(x=EDM,ymin=llow,ymax=lupp),alpha=0.2)+
geom_line(mapping=aes(x=EDM,y=lest))+
geom_point(mapping=aes(x=EDM,y=lsam))+
theme_minimal()
```

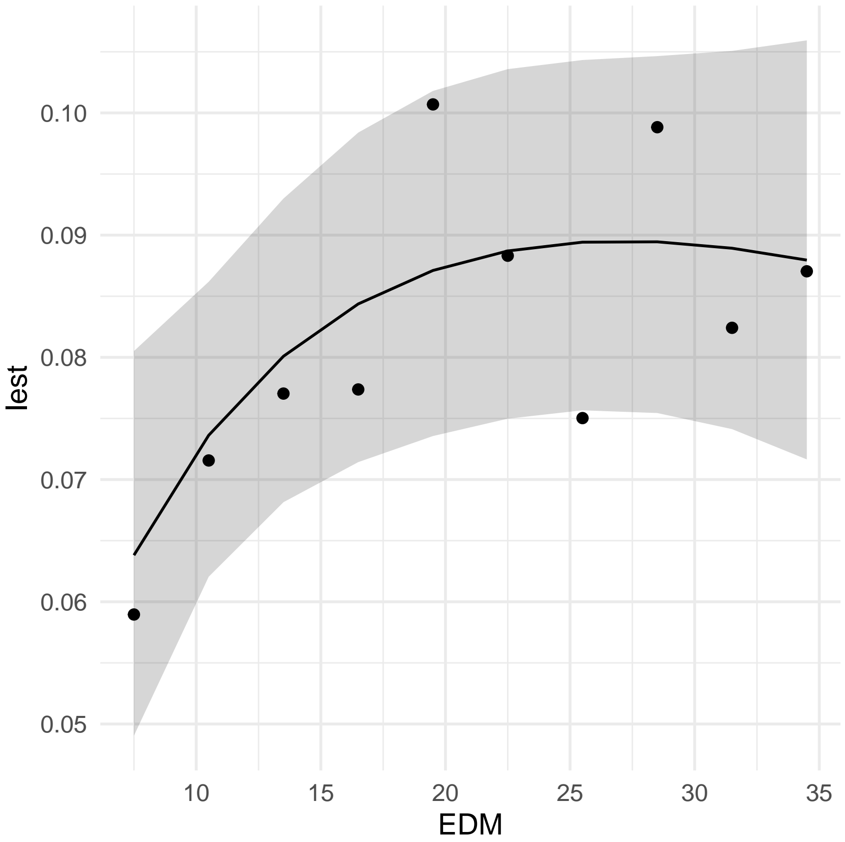

```r
# improved display, percent scales, transformed spacing
ggplot(data=z)+
geom_point(mapping=aes(x=EDM,y=AEAZL),color='gray',data=d)+
geom_ribbon(mapping=aes(x=EDM,ymin=llow,ymax=lupp),alpha=0.2)+
geom_hline(yintercept=0.1,linetype='dashed')+
geom_line(mapping=aes(x=EDM,y=lest))+
geom_point(mapping=aes(x=EDM,y=lsam))+
scale_x_continuous(breaks=seq(6,36,6))+
scale_y_continuous(
limits=0:1,breaks=seq(0,1,0.2),
labels=seq(0,100,20),trans='sqrt'
)+
labs(x='age, months',y='free sugar intake, %energy')+
theme_minimal()
```

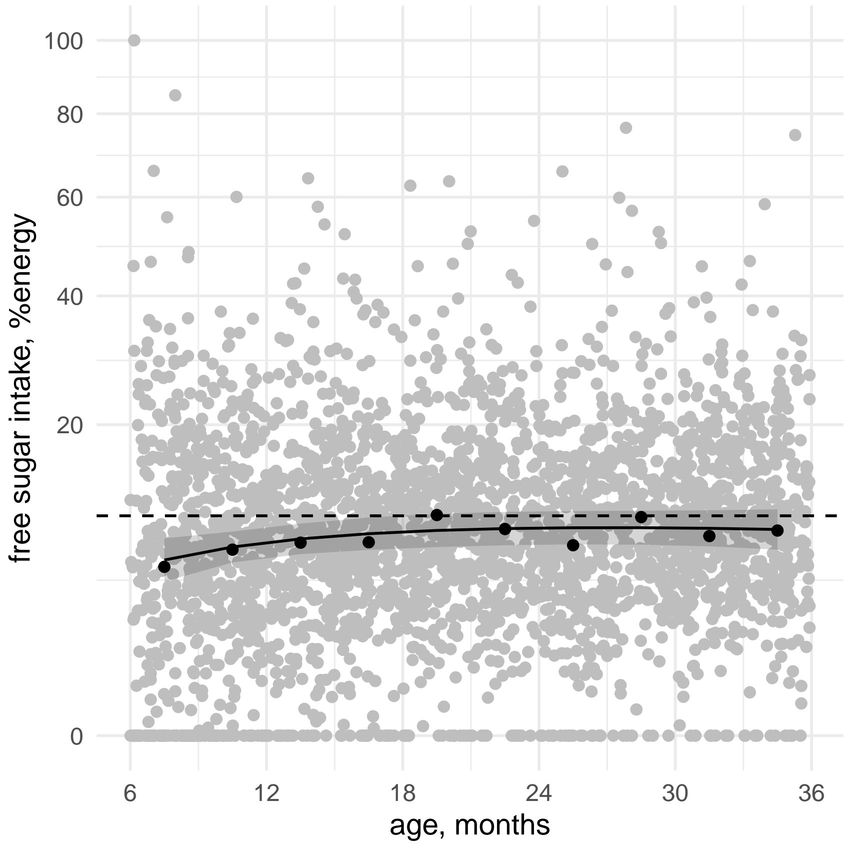

```r
# Model diagnostics (svydiags & DHARMa)
LMOCx$DRES|>filter(YVAR=='YAZL'&PACK=='svydiags')# precomputed diagnostics
```

```
## # A tibble: 12 x 5
##    IPAR         XVAL DSC                              YVAR  PACK
##    <chr>       <dbl> <chr>                            <chr> <chr>
##  1 NUOBS0 2887       unweighted n                     YAZL  svydiags
##  2 MCFAR2    0.0247  McFadden Pseudo R2               YAZL  svydiags
##  3 COOKMD    2.07    Median Cook Influence            YAZL  svydiags
##  4 COOKQ1    1.12    Percentile 25 Cook               YAZL  svydiags
##  5 COOKQ2    4.23    Percentile 75 Cook               YAZL  svydiags
##  6 COOKP2    0.513   Proportion Cook>2                YAZL  svydiags
##  7 COOKP3    0.338   Proportion Cook>3                YAZL  svydiags
##  8 FITSPX    0.0281  Proportion Fit>cut               YAZL  svydiags
##  9 BETAPX    0.00127 Proportion Beta>cut              YAZL  svydiags
## 10 LEVEP3    0       Proportion Leverage >3           YAZL  svydiags
## 11 RESIP3    0.00693 Proportion Residuals >3          YAZL  svydiags
## 12 MCOVP0    0.00216 Proportion Covar Matrix non-zero YAZL  svydiags
```

```r
LMOCx$WRES|>filter(YVAR=='YAZL')# precomputed diagnostics, outliers
```

```
## # A tibble: 9 x 11
##   TERM             TVAL  BETX   svy.vif   reg.vif   zeta     varrho zeta.x.varrho    Rsq FGT3  YVAR
##   <chr>           <dbl> <int>     <dbl>     <dbl>  <dbl>      <dbl>         <dbl>  <dbl> <lgl> <chr>
## 1 (Intercept) -5.65         0     NA        NA       NA  NA                NA     NA     NA    YAZL
## 2 EDM         -0.00306      0    576.      149.   17459.  0.000222          3.87   0.993 TRUE  YAZL
## 3 EDML         0.0829       0   4012.      840.   16732.  0.000285          4.78   0.999 TRUE  YAZL
```

```
## 4 BSEX        -0.00567     13      2.91      2.07 18772.  0.0000751         1.41   0.516 FALSE YAZL
## 5 PPOB         0.000150    17      5.41      3.22  9199.  0.000182          1.68   0.690 TRUE  YAZL
## 6 AAEN         0.00288      0 242175.   317754.    2933.  0.000260          0.762  1.000 TRUE  YAZL
## 7 FTEN2       -0.0398       2      3.04      2.65 12270.  0.0000934         1.15   0.623 TRUE  YAZL
## 8 FTEN3       -0.0405       0      6.12      2.53  9794.  0.000247          2.42   0.604 TRUE  YAZL
## 9 FTEN4       -0.0322       1      6.96      2.79 13849.  0.000180          2.49   0.642 TRUE  YAZL
```

```r
LMOCx$DRES|>filter(YVAR=='YAZL'&PACK=='DHARMa')# precomputed diagnostics, quantile
```

```
## # A tibble: 8 x 5
##   IPAR          XVAL DSC                                              YVAR  PACK
##   <chr>        <dbl> <chr>                                            <chr> <chr>
## 1 PDISP1  0.609      p, Nonpar Dispersion test                        YAZL  DHARMa
## 2 PQGAM2 -0.00000644 p, Combined Adjusted Quantile test               YAZL  DHARMa
## 3 POSKS3  0.0765     p, Asymptotic One-Sample Kolmogorov-Smirnov test YAZL  DHARMa
## 4 POUTB4  0.315      p, Outlier Exact Binomial test                   YAZL  DHARMa
## 5 PEXPE4  0.00222    Expected Proportion of Outliers                  YAZL  DHARMa
## 6 POBSE4  0.00312    Observed Proportion of Outliers                  YAZL  DHARMa
## 7 PLLOW4  0.00143    Lower CL Proportion of Outliers                  YAZL  DHARMa
## 8 PLUPP4  0.00591    Upper CL Proportion of Outliers                  YAZL  DHARMa
```

```r
# Optimal power transformation
set.seed(271314)# change to your own stable and unique seed
y=# SRS equivalent to sample expansion for Box-Cox
d|>
select(AEAZL,WPOND)|>
slice_sample(n=9000,weight_by=WPOND,replace=TRUE)|>
filter(AEAZL>0)
b=# Box-Cox transformation for a range of lambda
MASS::boxcox(
object=lm(y$AEAZL~1,y=TRUE),
lambda=seq(-0.75,0.75,0.01),plotit=TRUE
)
```

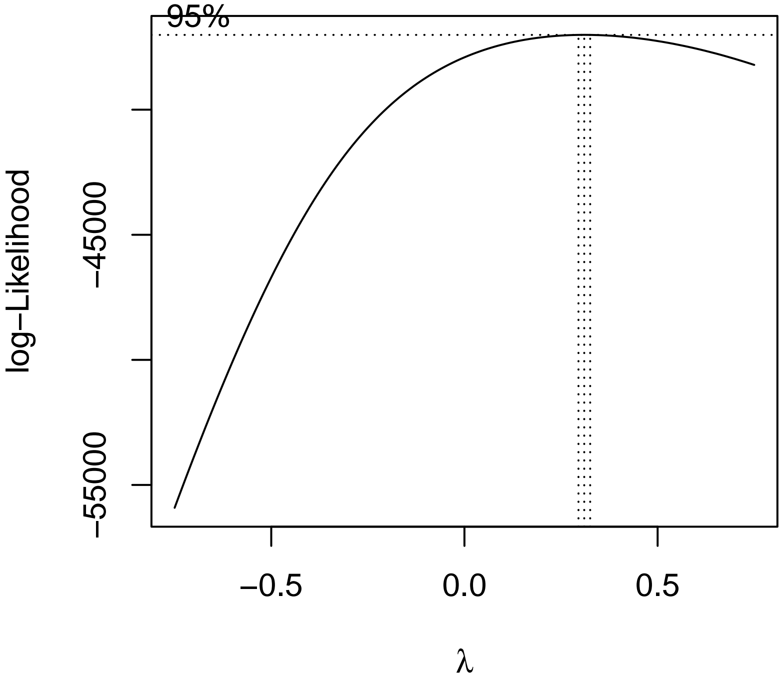

```r
b$x[which(b$y==max(b$y))]# best lambda, can be used as power
```

```
## [1] 0.31
```

```r
# Multiplicity adjustment
y=
as_tibble(summary(m)$coefficients,rownames='Term')|>
rename(pval=`Pr(>|t|)`,stderr=`Std. Error`)|>
select(-`t value`)|>
mutate(
pfw=p.adjust(p=pval,method='holm'),
pfd=p.adjust(p=pval,method='BH')
)
y# adjusted p values for each term
```

```
## # A tibble: 9 x 6
##   Term         Estimate   stderr   pval   pfw    pfd
##   <chr>           <dbl>    <dbl>  <dbl> <dbl>  <dbl>
## 1 (Intercept) -5.66     2.34     0.0158 0.121 0.0355
## 2 EDM         -0.00306  0.00255  0.230  0.690 0.296
## 3 log(EDM)     0.0829   0.0485   0.0876 0.351 0.131
## 4 SEXf         0.00567  0.00883  0.521  1     0.586
## 5 PPOB         0.000150 0.000276 0.586  1     0.586
## 6 YEAR         0.00288  0.00117  0.0139 0.121 0.0355
## 7 FTEN2       -0.0398   0.0161   0.0135 0.121 0.0355
## 8 FTEN3       -0.0405   0.0166   0.0148 0.121 0.0355
## 9 FTEN4       -0.0322   0.0169   0.0574 0.287 0.103
```

##### Readings

- Deitchler et al. 2020 report on food intake survey design
- Dunn & Smyth 2018 textbook on GLM with quantile residuals.
- Efron & Tibshirani 1993 textbook on bootstrap.
- Harrell 2015 textbook on multivariable modeling.
- Hartig 2022 software for quantile residuals
- Hastie et al. 2015 book on lasso.
- IOM 2000 reference on DRI, nutritional assessment.
- James et al. 2023 textbook on machine learning.
- Kirkpatrick et al. 2022 review of usual intake analysis.
- Kuhn & Johnson 2019 book on feature engineering (ML var selection).
- Lohr 2010 textbook on sampling.
- Lumley 2010 textbook on sampling survey R package.
- Menyhart & Gyorffy 2014 review on multiplicity.
- Willett 1998 textbook on nutrition epidemiology, energy adjustment.

Also, NHANES and NCI have good web resources for dietary data analysis.

Similar considerations apply to most nutrients, foods and food groups.

### Supplement S05 Data Analysis Results.

#### Section S05.1 Exploration of Variable Transformations

##### Figure S05.1A: Variable Distributions, Absolute.

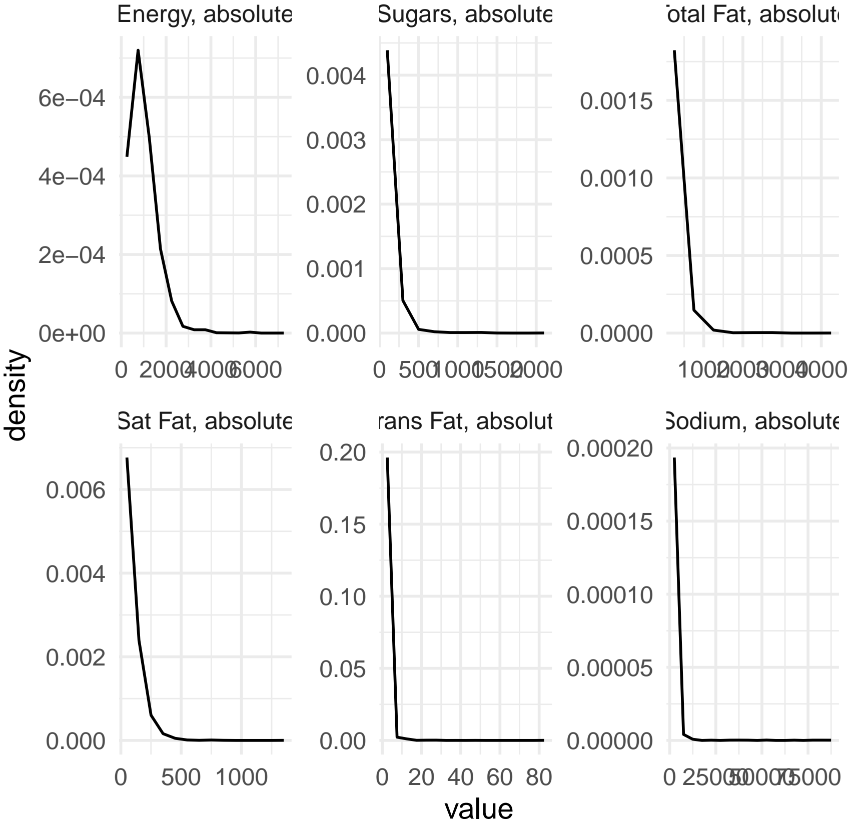

**Figure S05.1B: Variable Distributions, Relative.**

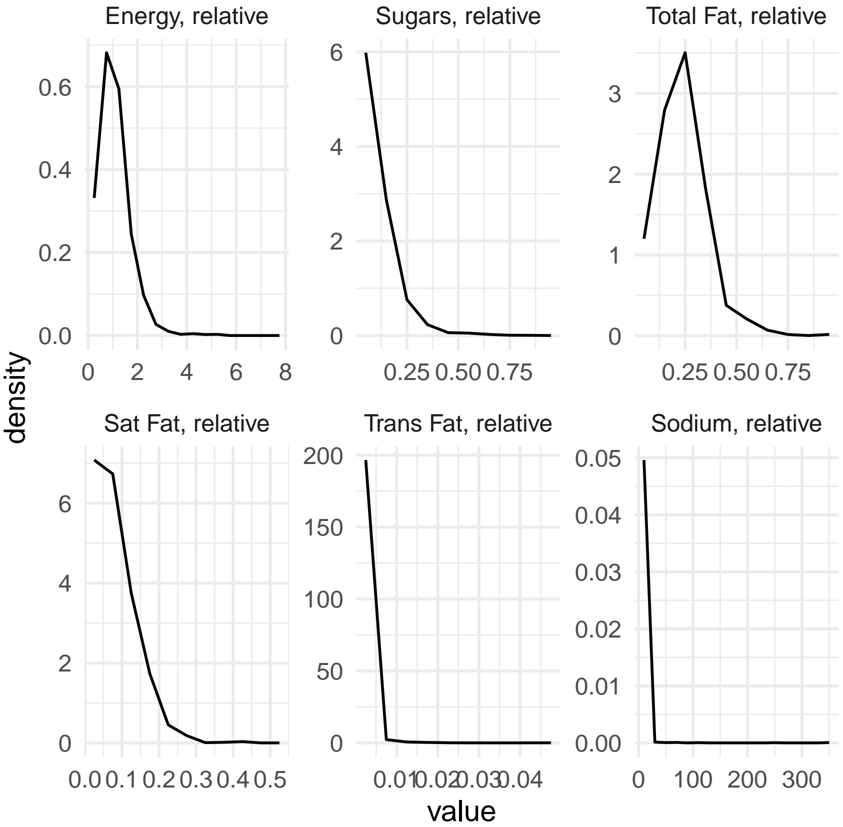

**Figure S05.1C: Variable Distributions, Approximate Transforms.**

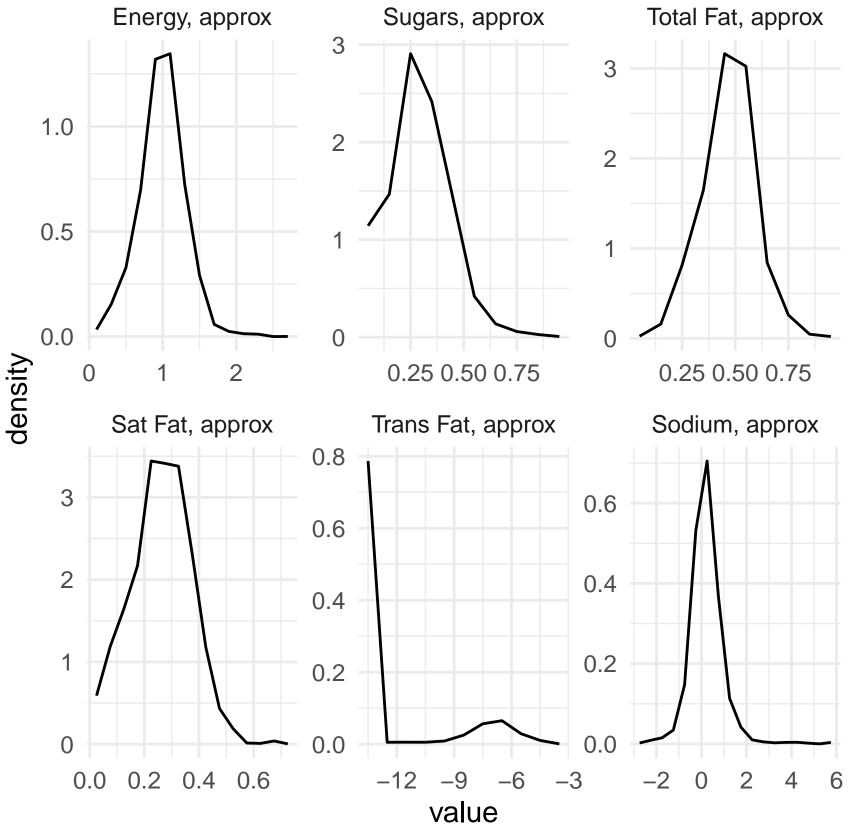

**Figure S05.1D: Lambda Estimations.**

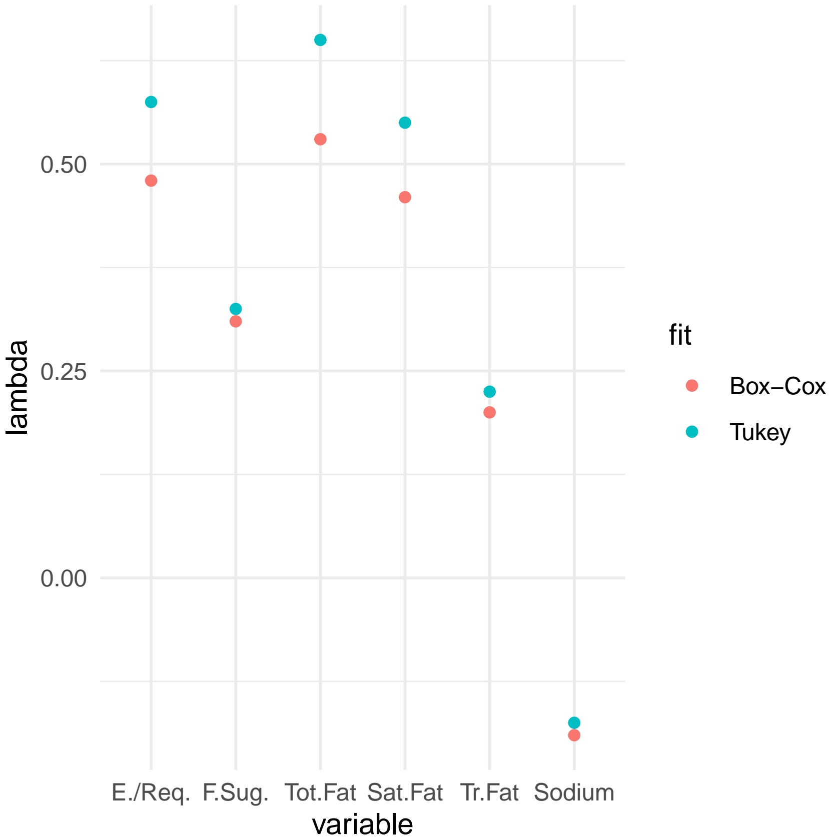

**Figure S05.1E: Variable Distributions, Transformed.**

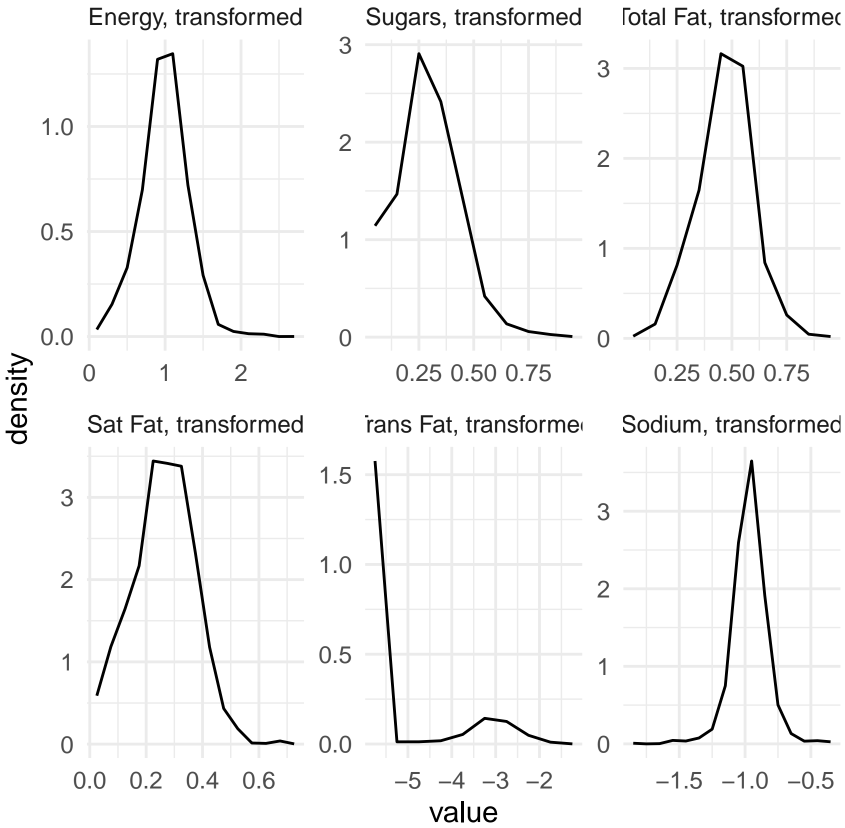

### Section S05.3 Model Visualizations.

**Figure S05.30: Incriminated covariables for Energy and Critical Nutrient Intakes.**

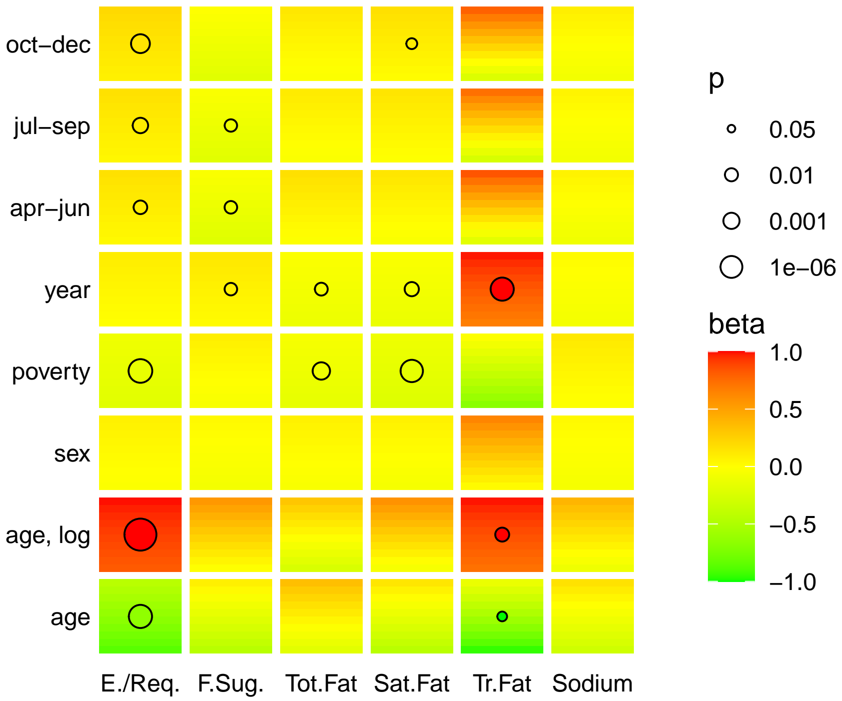

The graph summarizes the findings of the final models. Each column shows energy or a critical nutrient. Each row shows a candidate covariable. Each rectangle shows the effect of a single covariable upon a single nutrient. The color represents the level of the standardized coefficient (red means unfavorable, intake increases with covariable; green means favorable, intake decreases with covariable). Within each rectangle, the colors vary according to the 95% confidence interval. Rectangles of homogeneous colors correspond to narrow confidence intervals. The circles inside rectangle represent statistically significant p-values. The bigger the circle, the lower the p-value. All estimates are weighed and adjusted for the complex sample design.

In order to visualize the final models we present here predicted estimates. For each nutrient a page figure is presented.

In each figure, the vertical axis shows the nutrient values. Scales are in the normal units (back-transformed from the models) dividing each nutrient by energy intake (while energy is divided by the WHO/FAO/UNU requirement). The horizontal axis shows a covariable. Asterisks in the axis labels indicate unadjusted $p<0.05$. Each figure shows four panels, for the four major covariables (age, poverty, year and quarter) as found by the models. The blue lines are the model predictions. The light blue bands are their 95% confidence intervals. The individual black points are the sample estimates. The dashed black horizontal lines are the WHO/PNIG limits (or 1.5 por energy, and 0.5 for percent consumers), plotted when they are within de model range. All models here have the same covariables (no further term exclusions have been carried out per nutrient, on the basis of signficance or any other basis).

The model predictions (blue lines) are computed for a ‘typical’ child arbitrarily having age 20 months, male sex, district poverty 30%, year 2016 and first quarter (January to March, summer in Peru); while varying only the covariable in the horizontal axis.

The models are for transformed relative variables. The figures show backtransformed y values, with axis labels per 100 kcal. Spacing is linear arithmetic, that is, untransformed.

Overall, most of the models seem to fit well, although with wide confidence bands. There are some graphs where the sample estimates (black points) seem clearly over or underestimated by the model prediction (blue lines). We interpret these as a result of some confounding, because the sample estimates are influenced by the actual variation in covariable values, while the model predictions are specically for that ‘typical’ child.

**Figure S05.3A: Energy Covariables.**

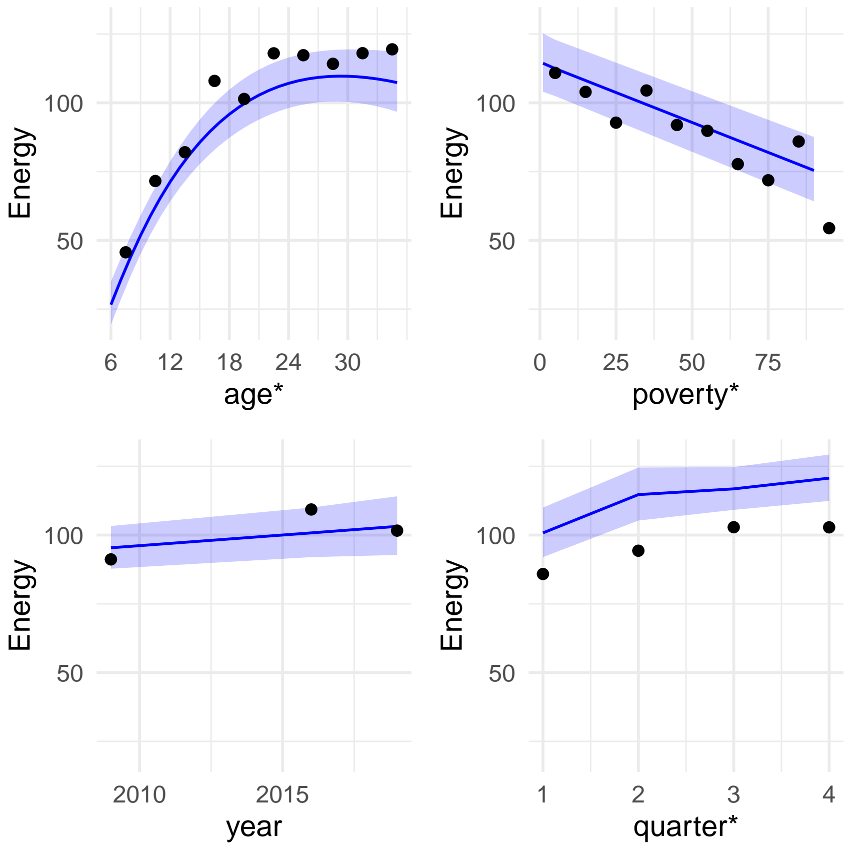

```
## # A tibble: 1 x 10
##   null.deviance df.null logLik deviance df.residual  nobs MOD    MSET  MYVA MNAM
##           <dbl>   <int>  <dbl>    <dbl>       <dbl> <int> <chr> <dbl> <dbl> <chr>
## 1          271.    2886  -104.     208.         525  2887 M211      2     1 M211
```

```
## # A tibble: 9 x 8
##   term        estimate std.error statistic  p.value MOD        PFW      PFD
##   <chr>          <dbl>     <dbl>     <dbl>    <dbl> <chr>    <dbl>    <dbl>
## 1 (Intercept) -8.37     4.42         -1.89 5.88e- 2 M211  1   e+ 0 1.32e- 1
## 2 EDM         -0.0229   0.00427      -5.37 1.21e- 7 M211  1.13e- 5 1.63e- 6
## 3 EDML         0.672    0.0810        8.29 9.44e-16 M211  9.06e-14 2.34e-14
## 4 BSEX         0.0176   0.0171        1.03 3.04e- 1 M211  1   e+ 0 4.55e- 1
## 5 PPOB        -0.00226  0.000409     -5.52 5.42e- 8 M211  5.15e- 6 1.01e- 6
## 6 AAEN         0.00390  0.00219       1.78 7.58e- 2 M211  1   e+ 0 1.60e- 1
## 7 FTEN2        0.0671   0.0250        2.69 7.47e- 3 M211  5.90e- 1 3.52e- 2
## 8 FTEN3        0.0768   0.0246        3.12 1.93e- 3 M211  1.66e- 1 1.37e- 2
## 9 FTEN4        0.0947   0.0234        4.04 6.04e- 5 M211  5.43e- 3 5.98e- 4
```

**Figure S05.3B: Free Sugar Covariables.**

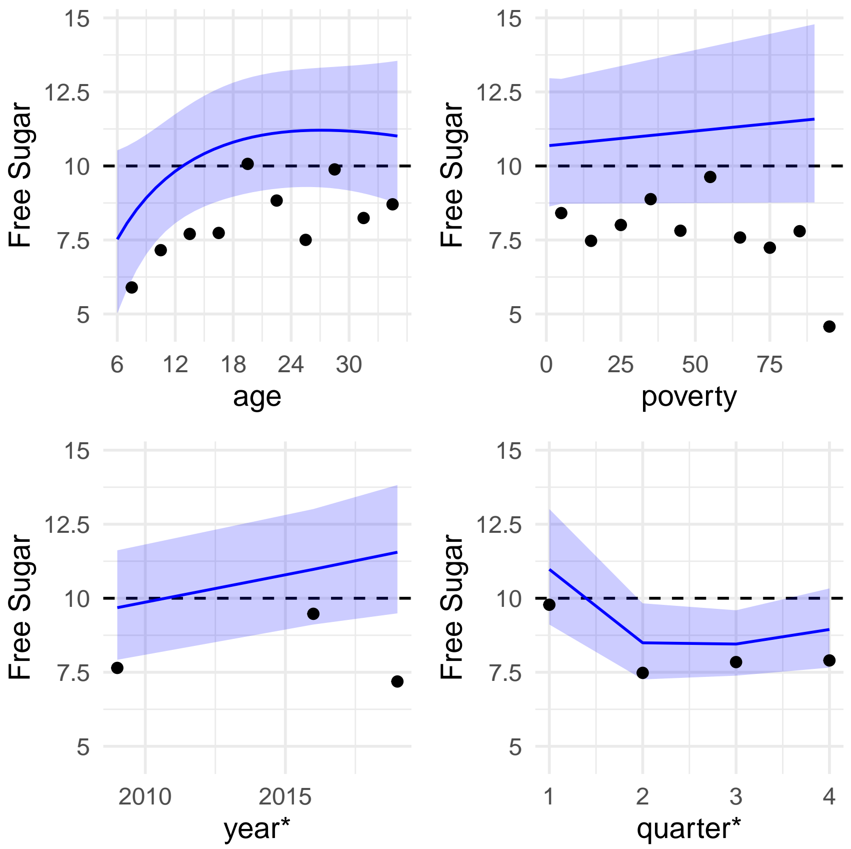

```
## # A tibble: 1 x 10
##   null.deviance df.null logLik deviance df.residual  nobs MOD    MSET  MYVA MNAM 
##           <dbl>   <int>  <dbl>    <dbl>       <dbl> <int> <chr> <dbl> <dbl> <chr>
## 1          63.8    2886  -31.1     62.2         525  2887 M212      2     2 M212
```

```
## # A tibble: 9 x 8
##   term         estimate std.error statistic p.value MOD     PFW    PFD
##   <chr>           <dbl>     <dbl>     <dbl>   <dbl> <chr> <dbl>  <dbl>
## 1 (Intercept) -5.65      2.34        -2.42   0.0158 M212  1     0.0522
## 2 EDM         -0.00306   0.00255     -1.20   0.230  M212  1     0.378
## 3 EDML         0.0829    0.0485       1.71   0.0876 M212  1     0.177
## 4 BSEX        -0.00567   0.00883     -0.642  0.521  M212  1     0.666
## 5 PPOB         0.000150  0.000276     0.544  0.586  M212  1     0.700
## 6 AAEN         0.00288   0.00117      2.47   0.0139 M212  1     0.0509
## 7 FTEN2       -0.0398    0.0161      -2.48   0.0135 M212  0.999 0.0509
## 8 FTEN3       -0.0405    0.0166      -2.44   0.0148 M212  1     0.0513
## 9 FTEN4       -0.0322    0.0169      -1.90   0.0574 M212  1     0.132
```

**Figure S05.3C: Total Fat Covariables.**

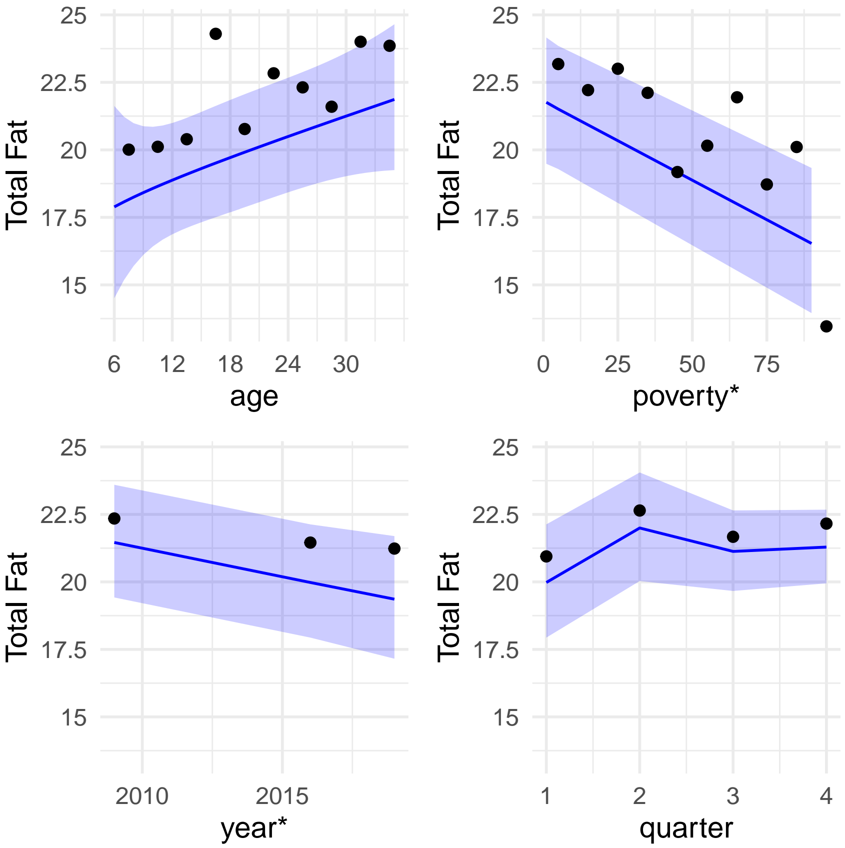

```
## # A tibble: 1 x 10
##   null.deviance df.null logLik deviance df.residual  nobs MOD    MSET  MYVA MNAM
##           <dbl>   <int>  <dbl>    <dbl>       <dbl> <int> <chr> <dbl> <dbl> <chr>
## 1          44.8    2886  -21.8     43.6         525  2887 M213      2     3 M213
```

```
## # A tibble: 9 x 8
##   term         estimate std.error statistic  p.value MOD      PFW     PFD
##   <chr>           <dbl>     <dbl>     <dbl>    <dbl> <chr>  <dbl>   <dbl>
## 1 (Intercept)  5.11      1.85         2.76  0.00606  M213  0.485  0.0300
## 2 EDM          0.00112   0.00216      0.518 0.604    M213  1      0.712
## 3 EDML         0.00697   0.0412       0.169 0.866    M213  1      0.893
## 4 BSEX         0.00445   0.00819      0.544 0.587    M213  1      0.700
## 5 PPOB        -0.000673  0.000185    -3.63  0.000311 M213  0.0274 0.00256
## 6 AAEN        -0.00233   0.000919    -2.53  0.0117   M213  0.903  0.0505
## 7 FTEN2        0.0220    0.0142       1.56  0.121    M213  1      0.234
## 8 FTEN3        0.0127    0.0118       1.08  0.281    M213  1      0.434
## 9 FTEN4        0.0144    0.0116       1.24  0.216    M213  1      0.367
```

**Figure S05.3D: Saturated Fat Covariables.**

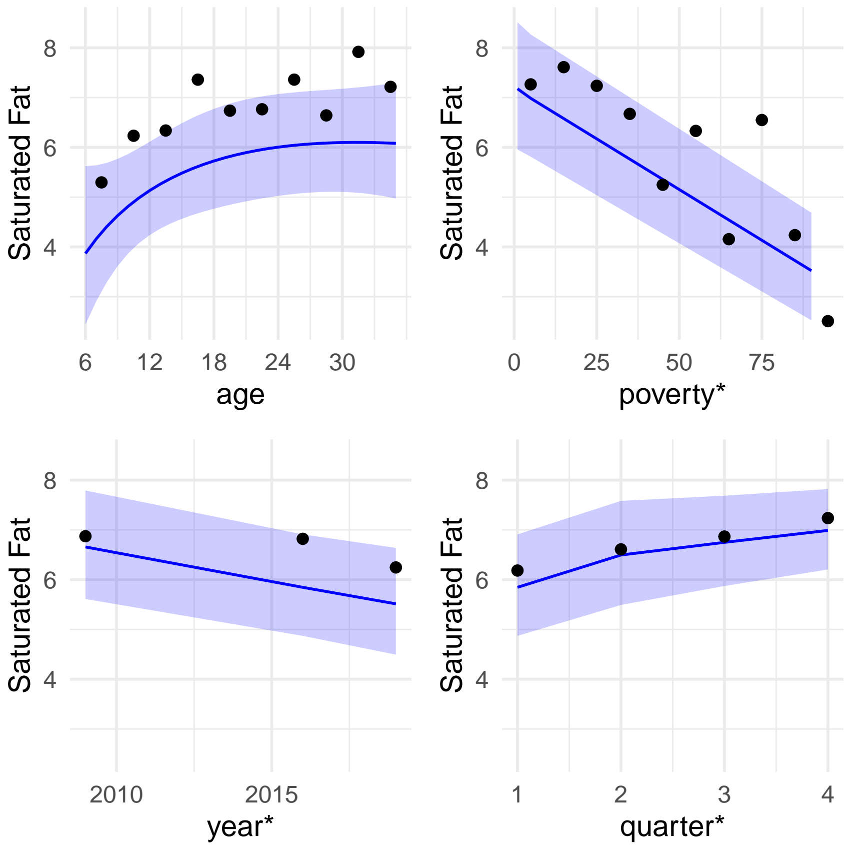

```
## # A tibble: 1 x 10
##   null.deviance df.null logLik deviance df.residual  nobs MOD    MSET  MYVA MNAM
##           <dbl>   <int>  <dbl>    <dbl>       <dbl> <int> <chr> <dbl> <dbl> <chr>
## 1          35.1    2886  -16.8     33.5         525  2887 M214      2     4 M214
```

```
## # A tibble: 9 x 8
##   term         estimate std.error statistic     p.value MOD         PFW        PFD
##   <chr>           <dbl>     <dbl>     <dbl>       <dbl> <chr>     <dbl>      <dbl>
## 1 (Intercept)  4.80      1.65         2.91  0.00376     M214  0.316     0.0233
## 2 EDM         -0.00190   0.00206     -0.923 0.356       M214  1         0.496
## 3 EDML         0.0595    0.0410       1.45  0.147       M214  1         0.260
## 4 BSEX         0.00148   0.00859      0.172 0.863       M214  1         0.893
## 5 PPOB        -0.000901  0.000177    -5.10  0.000000486 M214  0.0000442 0.00000535
## 6 AAEN        -0.00232   0.000820    -2.83  0.00488     M214  0.405     0.0284
## 7 FTEN2        0.0131    0.0120       1.09  0.278       M214  1         0.434
## 8 FTEN3        0.0180    0.0110       1.63  0.104       M214  1         0.206
## 9 FTEN4        0.0226    0.0103       2.20  0.0286      M214  1         0.0833
```

**Figure S05.3E: Trans Fat Covariables (Binomial).**

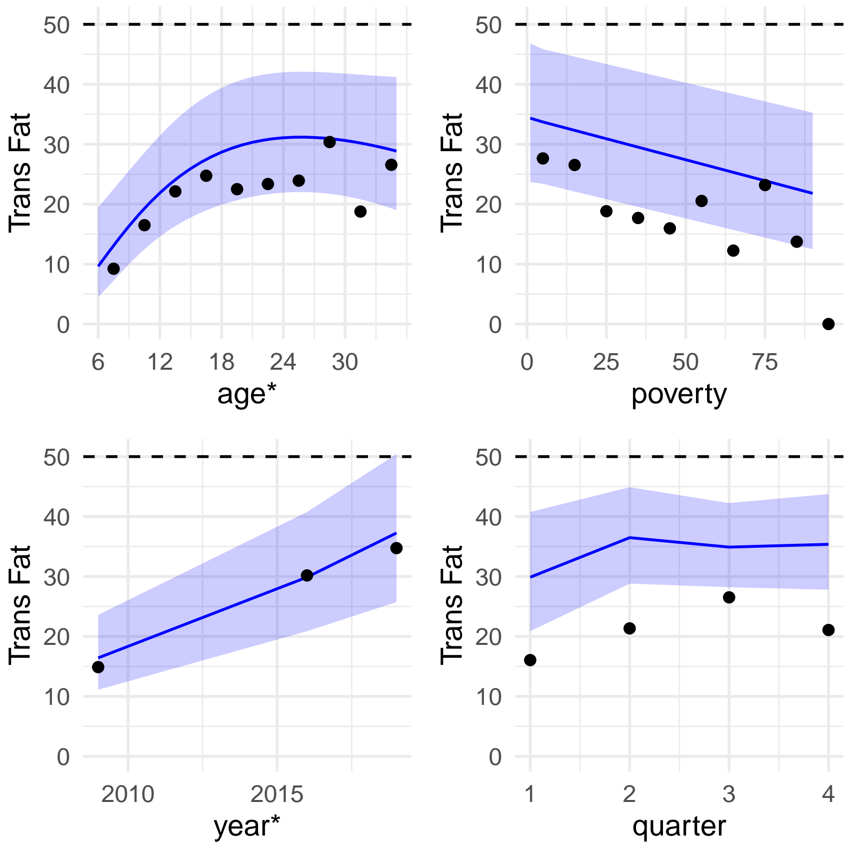

```
## # A tibble: 1 x 10
##   null.deviance df.null logLik deviance df.residual  nobs MOD    MSET  MYVA MNAM 
##           <dbl>   <int>  <dbl>    <dbl>       <dbl> <int> <chr> <dbl> <dbl> <chr>
## 1         3006.    2886 -1417.    2834.         525  2887 M215      2     5 M215
```

```
## # A tibble: 9 x 8
##   term          estimate std.error statistic      p.value MOD          PFW        PFD
##   <chr>            <dbl>     <dbl>     <dbl>        <dbl> <chr>      <dbl>      <dbl>
## 1 (Intercept) -229.       41.6        -5.49  0.0000000611 M215  0.00000574 0.00000101
## 2 EDM           -0.0817    0.0395     -2.07  0.0394       M215  1          0.107
## 3 EDML           2.10      0.760       2.76  0.00592      M215  0.479      0.0300
## 4 BSEX           0.271     0.144       1.88  0.0605       M215  1          0.133
## 5 PPOB          -0.00707   0.00386    -1.83  0.0678       M215  1          0.146
## 6 AAEN           0.111     0.0207      5.35  0.000000131  M215  0.0000121  0.00000163
## 7 FTEN2          0.298     0.264       1.13  0.258        M215  1          0.412
## 8 FTEN3          0.230     0.275       0.835 0.404        M215  1          0.541
## 9 FTEN4          0.250     0.256       0.979 0.328        M215  1          0.477
```

**Figure S05.3F: Sodium Covariables.**

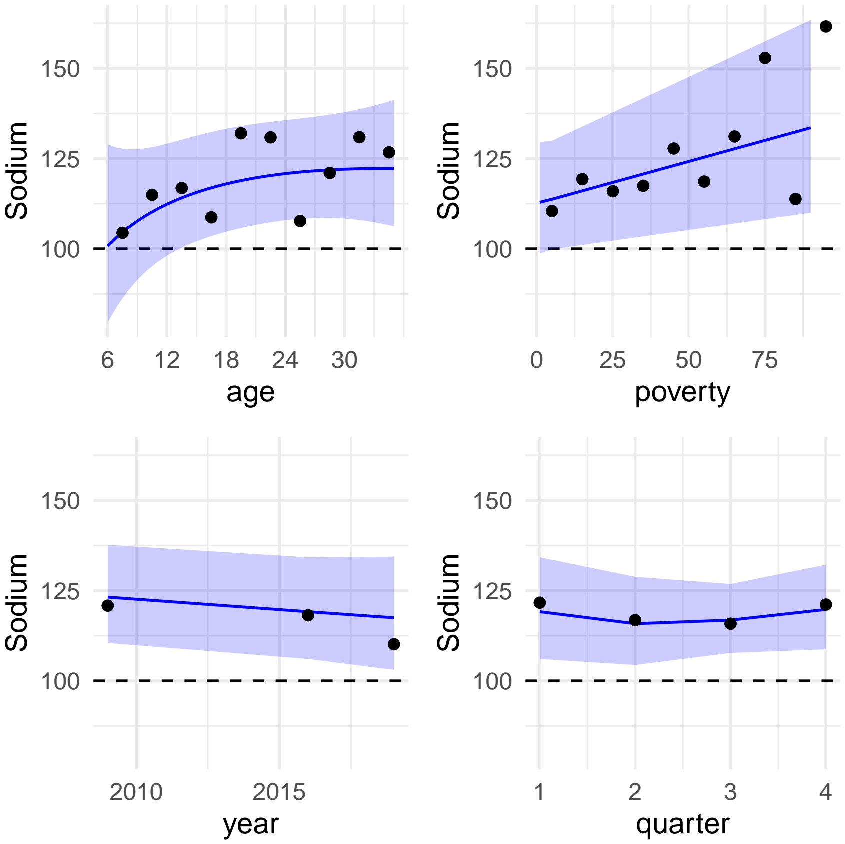

```
## # A tibble: 1 x 10
##   null.deviance df.null logLik deviance df.residual  nobs MOD    MSET  MYVA MNAM 
##           <dbl>   <int>  <dbl>    <dbl>       <dbl> <int> <chr> <dbl> <dbl> <chr>
## 1          52.9    2886  -26.2     52.3         525  2887 M216      2     6 M216
```

```
## # A tibble: 9 x 8
##   term         estimate std.error statistic p.value MOD     PFW   PFD
##   <chr>           <dbl>     <dbl>     <dbl>   <dbl> <chr> <dbl> <dbl>
## 1 (Intercept)  0.771     2.01        0.384    0.701 M216      1 0.789
## 2 EDM         -0.00122   0.00207    -0.592    0.554 M216      1 0.686
## 3 EDML         0.0416    0.0400      1.04     0.299 M216      1 0.455
## 4 BSEX        -0.00367   0.00732    -0.501    0.616 M216      1 0.718
## 5 PPOB         0.000362  0.000249    1.46     0.146 M216      1 0.260
## 6 AAEN        -0.000915  0.00100    -0.914    0.361 M216      1 0.496
## 7 FTEN2       -0.00547   0.0141     -0.388    0.698 M216      1 0.789
## 8 FTEN3       -0.00382   0.0129     -0.296    0.768 M216      1 0.854
## 9 FTEN4        0.000999  0.0138      0.0724   0.942 M216      1 0.962
```

#### Section S05.4 Model Diagnostics

The following pages summarize the model diagnostics. Each page is a model.

In each page, the figure displays the quantile normalized residuals, as produced by the DHARMa package. For display purposes, a simple random sample of 900 points is shown. The figure has four panels. The top left panel is the histogram of the simulated responses. Those responses should have a normal distribution, even for distributions such as the binomial of logistic regression. The top right panel is the plot of scaled residuals vs predicted values. In theory, it should display horizontal quartiles. The bottom left panel is the plot of scaled residuals vs a theoretical uniform. Like a QQ plot, it should be a straight diagonal. The bottom right panel is the histogram of scaled residuals. It should have a uniform distribution.

Also in each page a table follows with model diagnostic indicators, as obtained from the svydiags and the DHARMa packages.

In general, the diagnostic output for all six main models shows no major departure from the expected distributions, although many do not quite seem to achieve uniform distributions. Given the sample size, it is no surprise that several statistical tests show significance.

**Figure S05.4A: Diagnostics, Energy.**

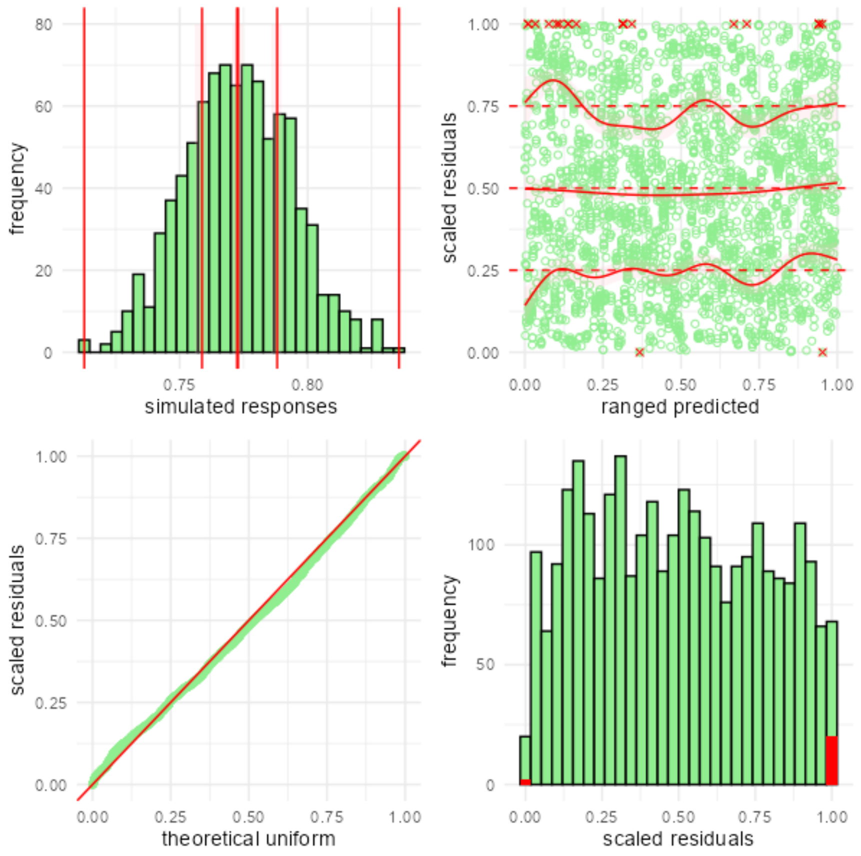

```
## # A tibble: 20 x 5
##    IPAR            XVAL DSC                                              YVAR  PACK
##    <chr>          <dbl> <chr>                                            <chr> <chr>
##  1 NUOBS0 2887          unweighted n                                     YENE  svydiags
##  2 MCFAR2    0.232      McFadden Pseudo R2                               YENE  svydiags
##  3 COOKMD    1.02       Median Cook Influence                            YENE  svydiags
##  4 COOKQ1    0.545      Percentile 25 Cook                               YENE  svydiags
##  5 COOKQ2    2.11       Percentile 75 Cook                               YENE  svydiags
##  6 COOKP2    0.261      Proportion Cook>2                                YENE  svydiags
##  7 COOKP3    0.182      Proportion Cook>3                                YENE  svydiags
##  8 FITSPX    0.0263     Proportion Fit>cut                               YENE  svydiags
##  9 BETAPX    0.00119    Proportion Beta>cut                              YENE  svydiags
## 10 LEVEP3    0          Proportion Leverage >3                           YENE  svydiags
## 11 RESIP3    0.00797    Proportion Residuals >3                          YENE  svydiags
## 12 MCOVP0    0.00216    Proportion Covar Matrix non-zero                 YENE  svydiags
## 13 PDISP1    0.709      p, Nonpar Dispersion test                        YENE  DHARMa
## 14 PQGAM2   -0.00000681 p, Combined Adjusted Quantile test               YENE  DHARMa
## 15 POSKS3    0.00561    p, Asymptotic One-Sample Kolmogorov-Smirnov test YENE  DHARMa
## 16 POUTB4    0.00000109 p, Outlier Exact Binomial test                   YENE  DHARMa
## 17 PEXPE4    0.00222    Expected Proportion of Outliers                  YENE  DHARMa
## 18 POBSE4    0.00762    Observed Proportion of Outliers                  YENE  DHARMa
## 19 PLLOW4    0.00478    Lower CL Proportion of Outliers                  YENE  DHARMa
## 20 PLUPP4    0.0115     Upper CL Proportion of Outliers                  YENE  DHARMa
```

**Figure S05.4B: Diagnostics, Free Sugars.**

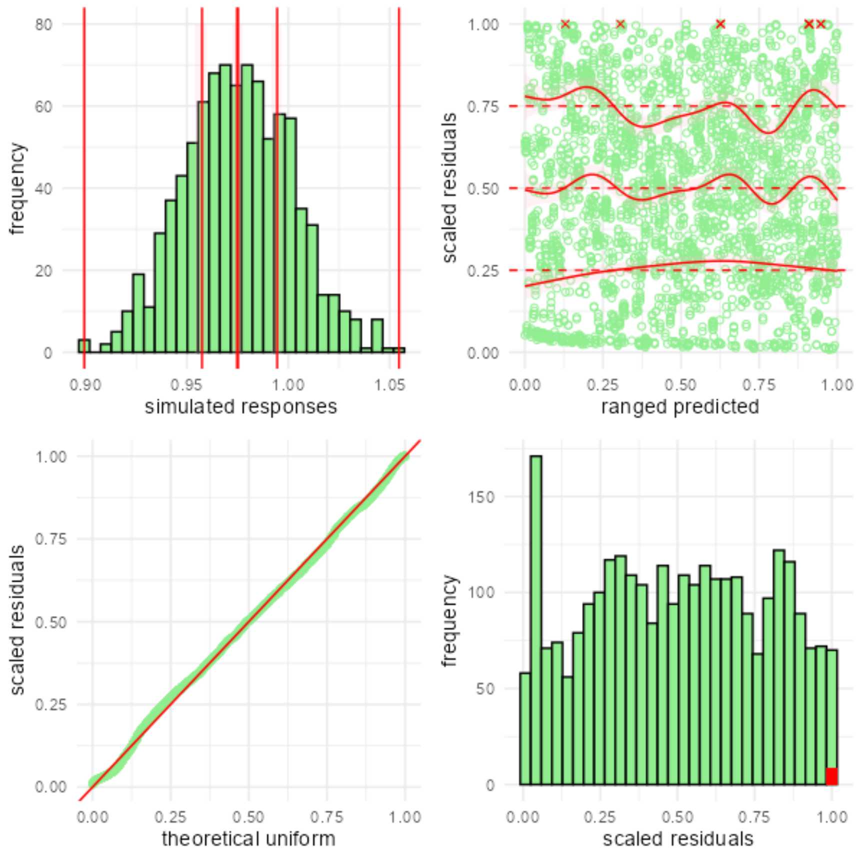

```
## # A tibble: 20 x 5
##    IPAR            XVAL DSC                                              YVAR  PACK
##    <chr>          <dbl> <chr>                                            <chr> <chr>
##  1 NUOBS0 2887          unweighted n                                     YAZL  svydiags
##  2 MCFAR2    0.0247     McFadden Pseudo R2                               YAZL  svydiags
##  3 COOKMD    2.07       Median Cook Influence                            YAZL  svydiags
##  4 COOKQ1    1.12       Percentile 25 Cook                               YAZL  svydiags
##  5 COOKQ2    4.23       Percentile 75 Cook                               YAZL  svydiags
##  6 COOKP2    0.513      Proportion Cook>2                                YAZL  svydiags
##  7 COOKP3    0.338      Proportion Cook>3                                YAZL  svydiags
##  8 FITSPX    0.0281     Proportion Fit>cut                               YAZL  svydiags
##  9 BETAPX    0.00127    Proportion Beta>cut                              YAZL  svydiags
## 10 LEVEP3    0          Proportion Leverage >3                           YAZL  svydiags
## 11 RESIP3    0.00693    Proportion Residuals >3                          YAZL  svydiags
## 12 MCOVP0    0.00216    Proportion Covar Matrix non-zero                 YAZL  svydiags
## 13 PDISP1    0.609      p, Nonpar Dispersion test                        YAZL  DHARMa
## 14 PQGAM2   -0.00000644 p, Combined Adjusted Quantile test               YAZL  DHARMa
## 15 POSKS3    0.0765     p, Asymptotic One-Sample Kolmogorov-Smirnov test YAZL  DHARMa
## 16 POUTB4    0.315      p, Outlier Exact Binomial test                   YAZL  DHARMa
## 17 PEXPE4    0.00222    Expected Proportion of Outliers                  YAZL  DHARMa
## 18 POBSE4    0.00312    Observed Proportion of Outliers                  YAZL  DHARMa
## 19 PLLOW4    0.00143    Lower CL Proportion of Outliers                  YAZL  DHARMa
## 20 PLUPP4    0.00591    Upper CL Proportion of Outliers                  YAZL  DHARMa
```

**Figure S05.4C: Diagnostics, Total Fats.**

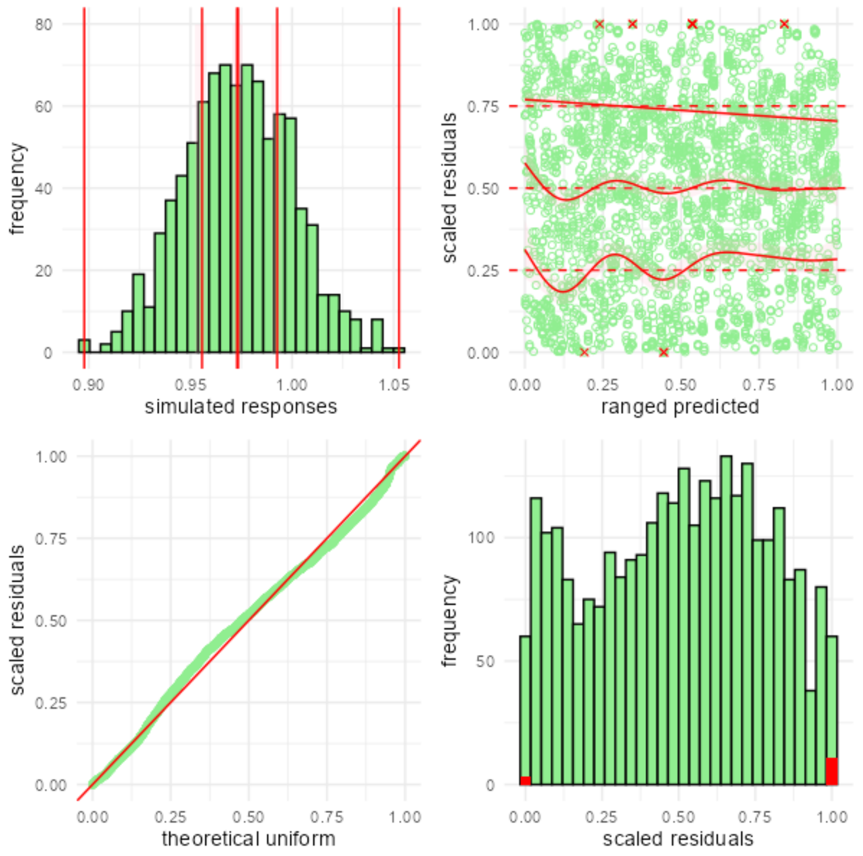

```
## # A tibble: 20 x 5
##    IPAR          XVAL DSC                                              YVAR  PACK
##    <chr>        <dbl> <chr>                                            <chr> <chr>
##  1 NUOBS0 2887        unweighted n                                     YGTO  svydiags
##  2 MCFAR2    0.0268   McFadden Pseudo R2                               YGTO  svydiags
##  3 COOKMD    2.26     Median Cook Influence                            YGTO  svydiags
##  4 COOKQ1    1.21     Percentile 25 Cook                               YGTO  svydiags
##  5 COOKQ2    4.56     Percentile 75 Cook                               YGTO  svydiags
##  6 COOKP2    0.554    Proportion Cook>2                                YGTO  svydiags
##  7 COOKP3    0.376    Proportion Cook>3                                YGTO  svydiags
##  8 FITSPX    0.0287   Proportion Fit>cut                               YGTO  svydiags
##  9 BETAPX    0.00185  Proportion Beta>cut                              YGTO  svydiags
## 10 LEVEP3    0        Proportion Leverage >3                           YGTO  svydiags
## 11 RESIP3    0.00797  Proportion Residuals >3                          YGTO  svydiags
## 12 MCOVP0    0.00216  Proportion Covar Matrix non-zero                 YGTO  svydiags
## 13 PDISP1    0.878    p, Nonpar Dispersion test                        YGTO  DHARMa
## 14 PQGAM2    0.00108  p, Combined Adjusted Quantile test               YGTO  DHARMa
## 15 POSKS3    0.000195 p, Asymptotic One-Sample Kolmogorov-Smirnov test YGTO  DHARMa
## 16 POUTB4    0.00790  p, Outlier Exact Binomial test                   YGTO  DHARMa
## 17 PEXPE4    0.00222  Expected Proportion of Outliers                  YGTO  DHARMa
## 18 POBSE4    0.00485  Observed Proportion of Outliers                  YGTO  DHARMa
## 19 PLLOW4    0.00265  Lower CL Proportion of Outliers                  YGTO  DHARMa
## 20 PLUPP4    0.00812  Upper CL Proportion of Outliers                  YGTO  DHARMa
```

**Figure S05.4D: Diagnostics, Saturated Fats.**

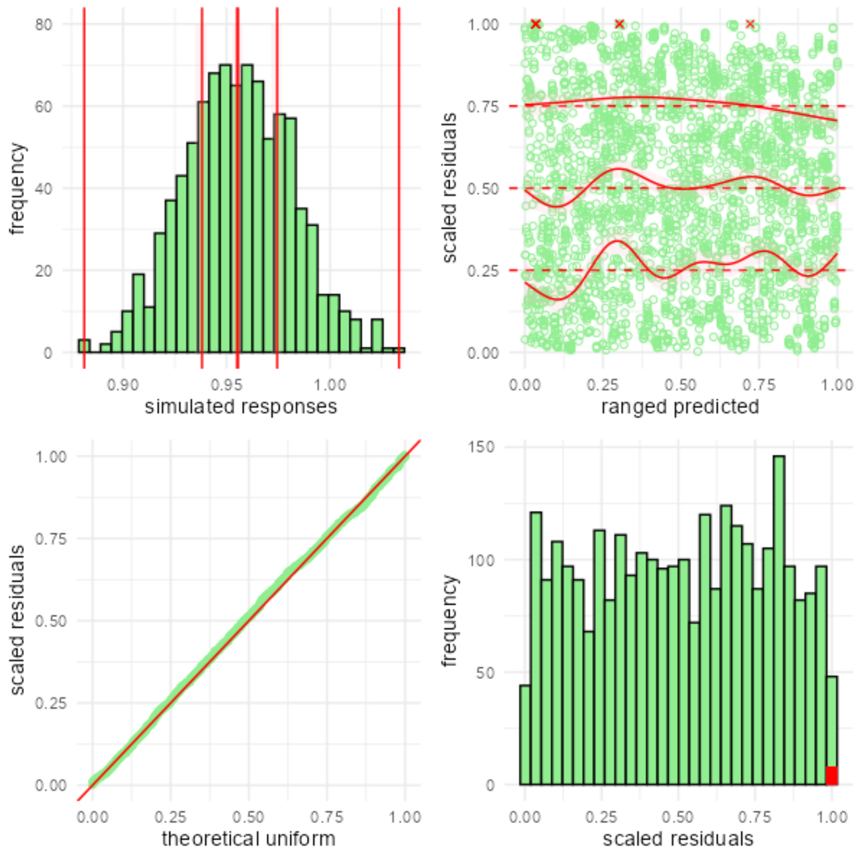

```
## # A tibble: 20 x 5
##    IPAR         XVAL DSC                                              YVAR  PACK
##    <chr>       <dbl> <chr>                                            <chr> <chr>
##  1 NUOBS0 2887       unweighted n                                     YGSA  svydiags
##  2 MCFAR2    0.0448  McFadden Pseudo R2                               YGSA  svydiags
##  3 COOKMD    2.51    Median Cook Influence                            YGSA  svydiags
##  4 COOKQ1    1.35    Percentile 25 Cook                               YGSA  svydiags
##  5 COOKQ2    5.13    Percentile 75 Cook                               YGSA  svydiags
##  6 COOKP2    0.607   Proportion Cook>2                                YGSA  svydiags
##  7 COOKP3    0.421   Proportion Cook>3                                YGSA  svydiags
##  8 FITSPX    0.0242  Proportion Fit>cut                               YGSA  svydiags
##  9 BETAPX    0.00158 Proportion Beta>cut                              YGSA  svydiags
## 10 LEVEP3    0       Proportion Leverage >3                           YGSA  svydiags
## 11 RESIP3    0.00485 Proportion Residuals >3                          YGSA  svydiags
## 12 MCOVP0    0.00216 Proportion Covar Matrix non-zero                 YGSA  svydiags
## 13 PDISP1    0.589   p, Nonpar Dispersion test                        YGSA  DHARMa
## 14 PQGAM2    0       p, Combined Adjusted Quantile test               YGSA  DHARMa
## 15 POSKS3    0.165   p, Asymptotic One-Sample Kolmogorov-Smirnov test YGSA  DHARMa
## 16 POUTB4    0.548   p, Outlier Exact Binomial test                   YGSA  DHARMa
## 17 PEXPE4    0.00222 Expected Proportion of Outliers                  YGSA  DHARMa
## 18 POBSE4    0.00277 Observed Proportion of Outliers                  YGSA  DHARMa
## 19 PLLOW4    0.00120 Lower CL Proportion of Outliers                  YGSA  DHARMa
## 20 PLUPP4    0.00545 Upper CL Proportion of Outliers                  YGSA  DHARMa
```

**Figure S05.4E: Diagnostics, Trans Fats.**

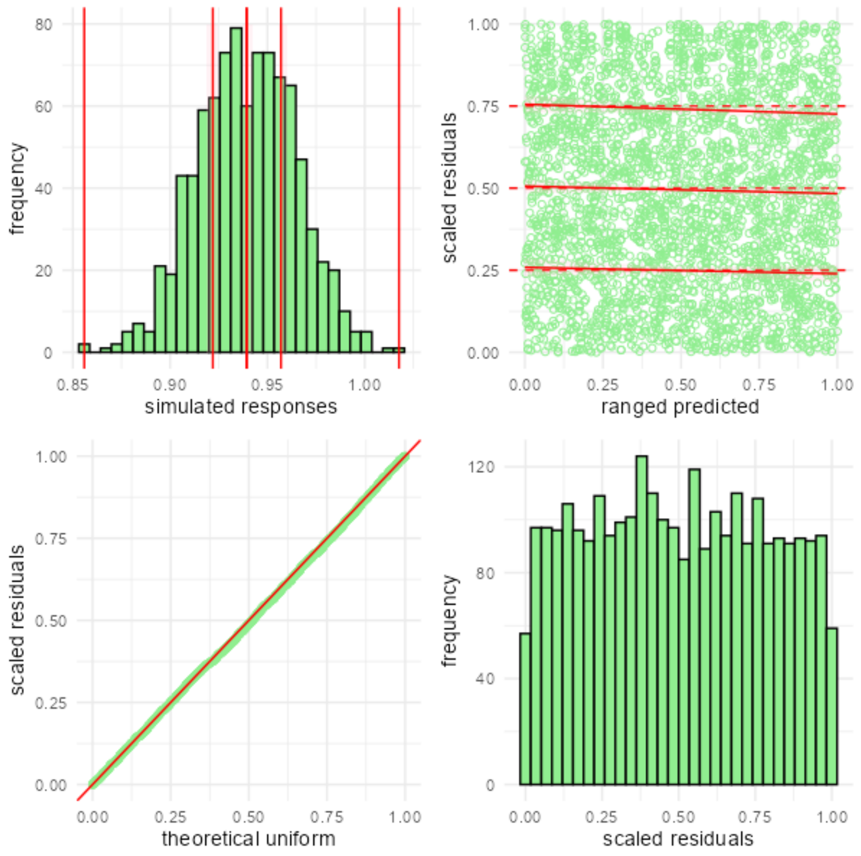

```
## # A tibble: 20 x 5
##    IPAR          XVAL DSC                                              YVAR  PACK
##    <chr>        <dbl> <chr>                                            <chr> <chr>
##  1 NUOBS0 2887        unweighted n                                     YGTR  svydiags
##  2 MCFAR2    0.0572   McFadden Pseudo R2                               YGTR  svydiags
##  3 COOKMD    0.145    Median Cook Influence                            YGTR  svydiags
##  4 COOKQ1    0.0807   Percentile 25 Cook                               YGTR  svydiags
##  5 COOKQ2    0.245    Percentile 75 Cook                               YGTR  svydiags
##  6 COOKP2    0        Proportion Cook>2                                YGTR  svydiags
##  7 COOKP3    0        Proportion Cook>3                                YGTR  svydiags
##  8 FITSPX    0.0218   Proportion Fit>cut                               YGTR  svydiags
##  9 BETAPX    0.000924 Proportion Beta>cut                              YGTR  svydiags
## 10 LEVEP3    0        Proportion Leverage >3                           YGTR  svydiags
## 11 RESIP3    0.0111   Proportion Residuals >3                          YGTR  svydiags
## 12 MCOVP0    0.00216  Proportion Covar Matrix non-zero                 YGTR  svydiags
## 13 PDISP1    0.462    p, Nonpar Dispersion test                        YGTR  DHARMa
## 14 PQGAM2    0.500    p, Combined Adjusted Quantile test               YGTR  DHARMa
## 15 POSKS3    0.509    p, Asymptotic One-Sample Kolmogorov-Smirnov test YGTR  DHARMa
## 16 POUTB4    0.693    p, Outlier Exact Binomial test                   YGTR  DHARMa
## 17 PEXPE4    0.00222  Expected Proportion of Outliers                  YGTR  DHARMa
## 18 POBSE4    0.00242  Observed Proportion of Outliers                  YGTR  DHARMa
## 19 PLLOW4    0.000975 Lower CL Proportion of Outliers                  YGTR  DHARMa
## 20 PLUPP4    0.00499  Upper CL Proportion of Outliers                  YGTR  DHARMa
```

**Figure S05.4F: Diagnostics, Sodium.**

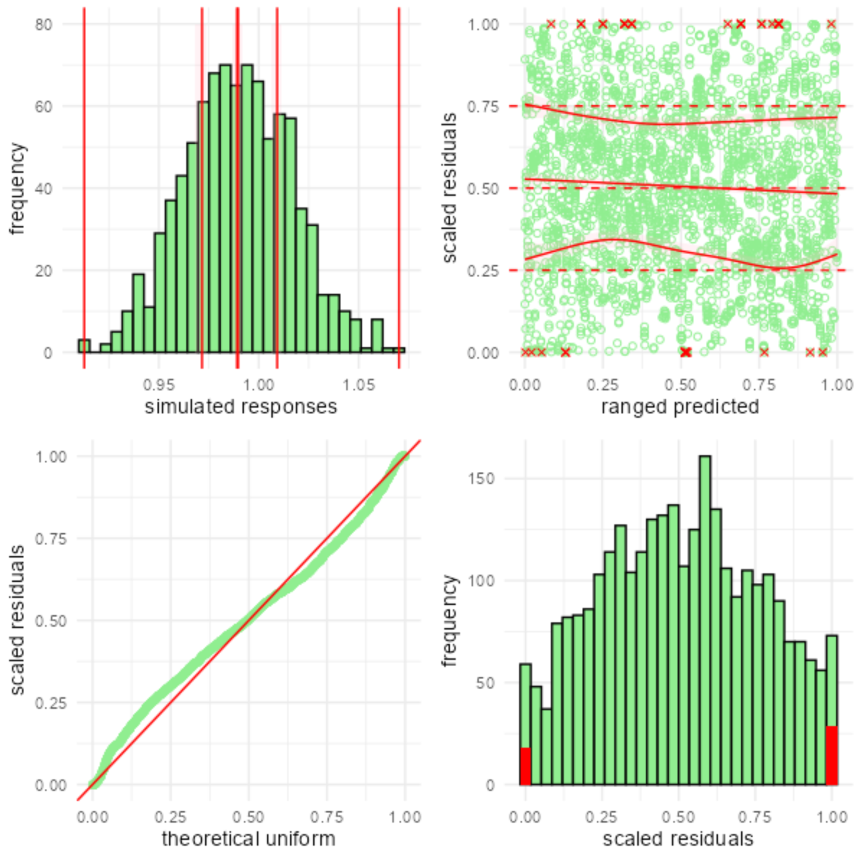

```
## # A tibble: 20 x 5
##    IPAR       XVAL DSC                                              YVAR  PACK
##    <chr>     <dbl> <chr>                                            <chr> <chr>
##  1 NUOBS0 2.89e+ 3 unweighted n                                     YNAT  svydiags
##  2 MCFAR2 1.06e- 2 McFadden Pseudo R2                               YNAT  svydiags
##  3 COOKMD 2.31e+ 0 Median Cook Influence                            YNAT  svydiags
##  4 COOKQ1 1.24e+ 0 Percentile 25 Cook                               YNAT  svydiags
##  5 COOKQ2 4.74e+ 0 Percentile 75 Cook                               YNAT  svydiags
##  6 COOKP2 5.66e- 1 Proportion Cook>2                                YNAT  svydiags
##  7 COOKP3 3.80e- 1 Proportion Cook>3                                YNAT  svydiags
##  8 FITSPX 2.77e- 2 Proportion Fit>cut                               YNAT  svydiags
##  9 BETAPX 1.35e- 3 Proportion Beta>cut                              YNAT  svydiags
## 10 LEVEP3 0        Proportion Leverage >3                           YNAT  svydiags
## 11 RESIP3 1.59e- 2 Proportion Residuals >3                          YNAT  svydiags
## 12 MCOVP0 2.16e- 3 Proportion Covar Matrix non-zero                 YNAT  svydiags
## 13 PDISP1 3.98e- 1 p, Nonpar Dispersion test                        YNAT  DHARMa
## 14 PQGAM2 1.27e-15 p, Combined Adjusted Quantile test               YNAT  DHARMa
## 15 POSKS3 2.43e-10 p, Asymptotic One-Sample Kolmogorov-Smirnov test YNAT  DHARMa
## 16 POUTB4 4.59e-25 p, Outlier Exact Binomial test                   YNAT  DHARMa
## 17 PEXPE4 2.22e- 3 Expected Proportion of Outliers                  YNAT  DHARMa
## 18 POBSE4 1.63e- 2 Observed Proportion of Outliers                  YNAT  DHARMa
## 19 PLLOW4 1.20e- 2 Lower CL Proportion of Outliers                  YNAT  DHARMa
## 20 PLUPP4 2.16e- 2 Upper CL Proportion of Outliers                  YNAT  DHARMa
```

#### Section S05.5 Models for Additional Hypotheses.

The visualizations of the models for additional hypotheses are shown in this section. In order to visualize the models we present here predicted estimates. For each hypothesis a page figure is presented. The conventions are the same as in Section S05.3.

**Figure S05.5A: Energy Contribution of Table Sugar.**

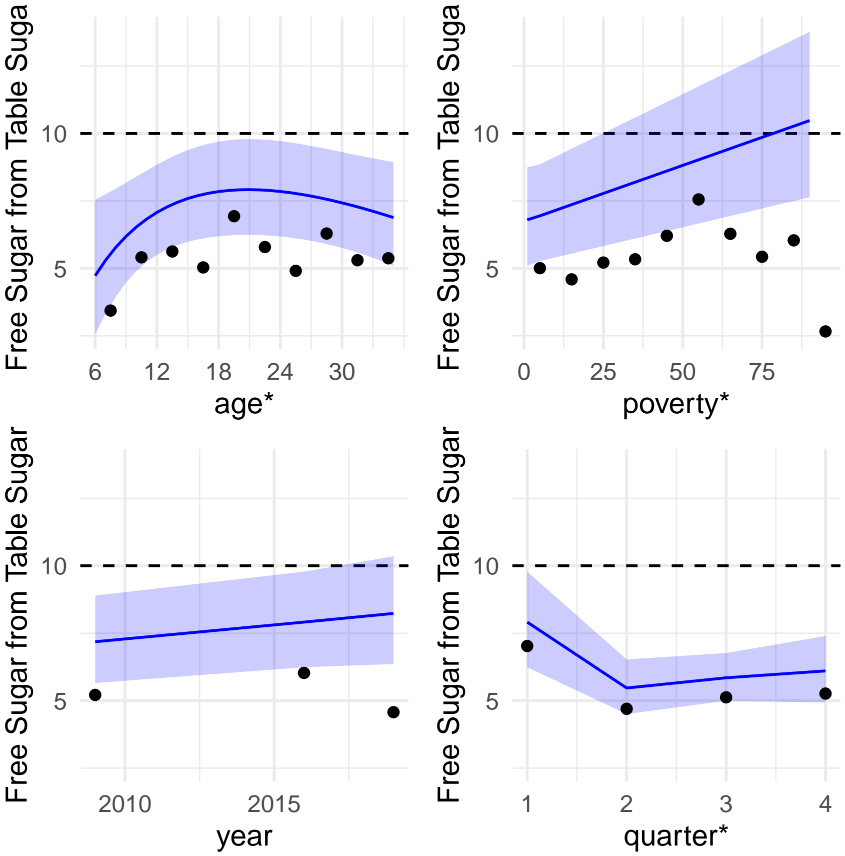

```
## # A tibble: 1 x 10
##   null.deviance df.null logLik deviance df.residual  nobs MOD    MSET  MYVA MNAM
##           <dbl>   <int>  <dbl>    <dbl>       <dbl> <int> <chr> <dbl> <dbl> <chr>
## 1          69.1    2886  -33.5     67.0         525  2887 M301      2     1 M301
```

```
## # A tibble: 9 x 8
##   term         estimate std.error statistic p.value MOD     PFW    PFD
##   <chr>           <dbl>     <dbl>     <dbl>   <dbl> <chr> <dbl>  <dbl>
## 1 (Intercept) -3.79      2.55        -1.48  0.138   M301  1     0.254
## 2 EDM         -0.00572   0.00278     -2.06  0.0401  M301  1     0.107
## 3 EDML         0.120     0.0552       2.17  0.0306  M301  1     0.0865
## 4 BSEX        -0.00747   0.00838     -0.892 0.373   M301  1     0.506
## 5 PPOB         0.000708  0.000290     2.44  0.0150  M301  1     0.0513
## 6 AAEN         0.00189   0.00126      1.50  0.135   M301  1     0.252
## 7 FTEN2       -0.0474    0.0171      -2.77  0.00573 M301  0.470 0.0300
## 8 FTEN3       -0.0395    0.0170      -2.33  0.0204  M301  1     0.0650
## 9 FTEN4       -0.0342    0.0181      -1.90  0.0586  M301  1     0.132
```

**Figure S05.5B: Energy Contribution of Saturated Fat in UP Milk Products.**

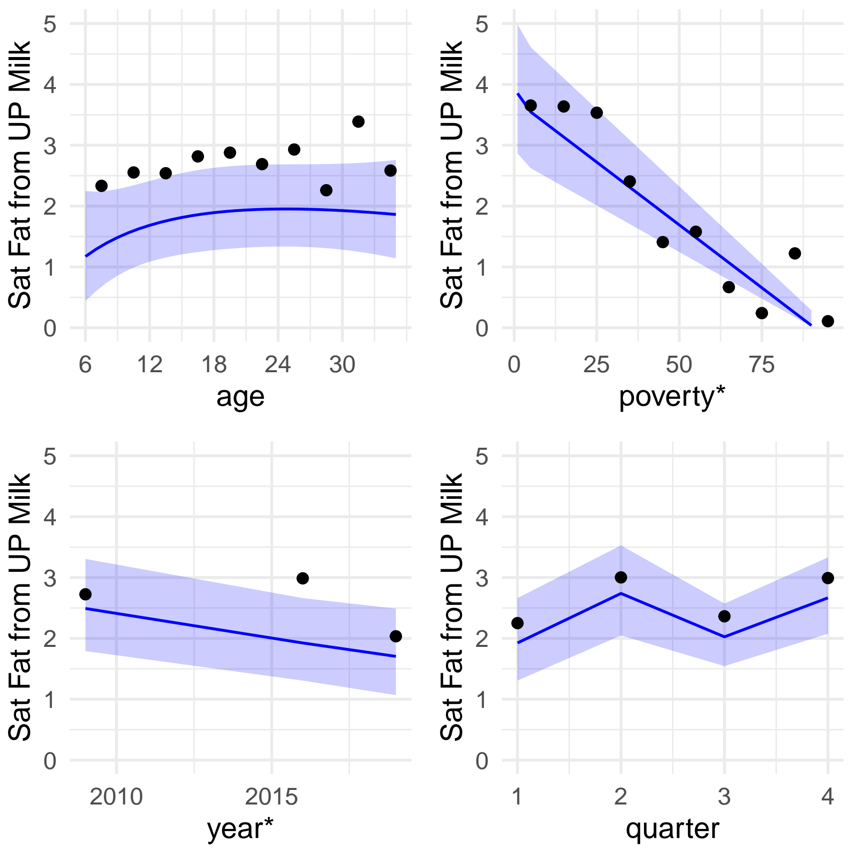

```
## # A tibble: 1 x 10
##   null.deviance df.null logLik deviance df.residual  nobs MOD    MSET  MYVA MNAM
##           <dbl>   <int>  <dbl>    <dbl>       <dbl> <int> <chr> <dbl> <dbl> <chr>
## 1          52.3    2886  -23.7     47.4         525  2887 M302      2     2 M302
```

```
## # A tibble: 9 x 8
##   term        estimate std.error statistic  p.value MOD        PFW      PFD
##   <chr>          <dbl>     <dbl>     <dbl>    <dbl> <chr>    <dbl>    <dbl>
## 1 (Intercept)  5.60     2.18         2.56  1.07e- 2 M302  8.32e- 1 4.80e- 2
## 2 EDM         -0.00194  0.00209     -0.926 3.55e- 1 M302  1   e+ 0 4.96e- 1
## 3 EDML         0.0478   0.0389       1.23  2.19e- 1 M302  1   e+ 0 3.67e- 1
## 4 BSEX        -0.00422  0.00921     -0.458 6.47e- 1 M302  1   e+ 0 7.45e- 1
## 5 PPOB        -0.00198  0.000202    -9.82  5.22e-21 M302  5.07e-19 1.72e-19
## 6 AAEN        -0.00273  0.00109     -2.50  1.26e- 2 M302  9.60e- 1 5.07e- 2
## 7 FTEN2        0.0267   0.0138       1.93  5.38e- 2 M302  1   e+ 0 1.32e- 1
## 8 FTEN3        0.00359  0.0133       0.270 7.87e- 1 M302  1   e+ 0 8.57e- 1
## 9 FTEN4        0.0246   0.0129       1.90  5.79e- 2 M302  1   e+ 0 1.32e- 1
```

**Figure S05.5C: Energy Contribution of Trans Fat in UP Milk Products (Binomial).**

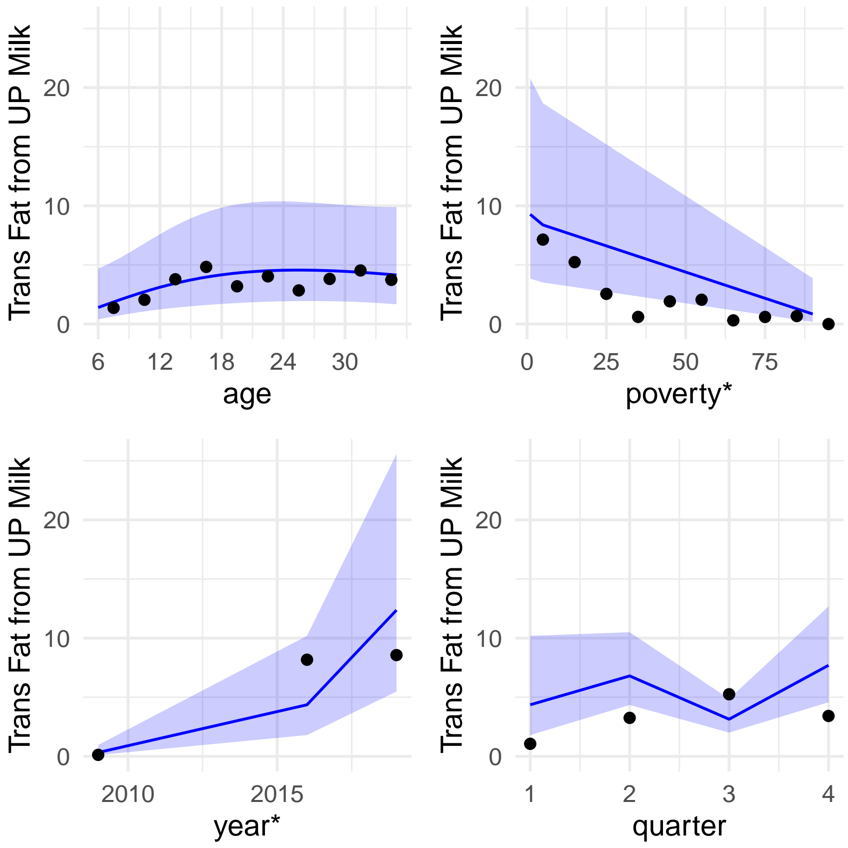

```
## # A tibble: 1 x 10
##   null.deviance df.null logLik deviance df.residual  nobs MOD    MSET  MYVA MNAM
##           <dbl>   <int>  <dbl>    <dbl>       <dbl> <int> <chr> <dbl> <dbl> <chr>
## 1          851.    2886  -345.     690.         525  2887 M303      2     3 M303
```

```
## # A tibble: 9 x 8
##   term          estimate std.error statistic  p.value MOD        PFW      PFD
##   <chr>            <dbl>     <dbl>     <dbl>    <dbl> <chr>    <dbl>    <dbl>
## 1 (Intercept) -766.       63.2      -12.1    5.33e-30 M303  5.28e-28 3.20e-28
## 2 EDM           -0.0700    0.0562    -1.25   2.13e- 1 M303  1   e+ 0 3.67e- 1
## 3 EDML           1.78      1.04       1.71   8.75e- 2 M303  1   e+ 0 1.77e- 1
## 4 BSEX          -0.00273   0.219     -0.0125 9.90e- 1 M303  1   e+ 0 9.90e- 1
## 5 PPOB          -0.0279    0.00906   -3.08   2.21e- 3 M303  1.88e- 1 1.46e- 2
## 6 AAEN           0.377     0.0311    12.1    6.47e-30 M303  6.34e-28 3.20e-28
## 7 FTEN2          0.471     0.485      0.970  3.33e- 1 M303  1   e+ 0 4.77e- 1
## 8 FTEN3         -0.341     0.467     -0.731  4.65e- 1 M303  1   e+ 0 6.05e- 1
## 9 FTEN4          0.604     0.506      1.19   2.33e- 1 M303  1   e+ 0 3.78e- 1
```

**Figure S05.5D: Sodium/Energy Ratio of Table Salt.**

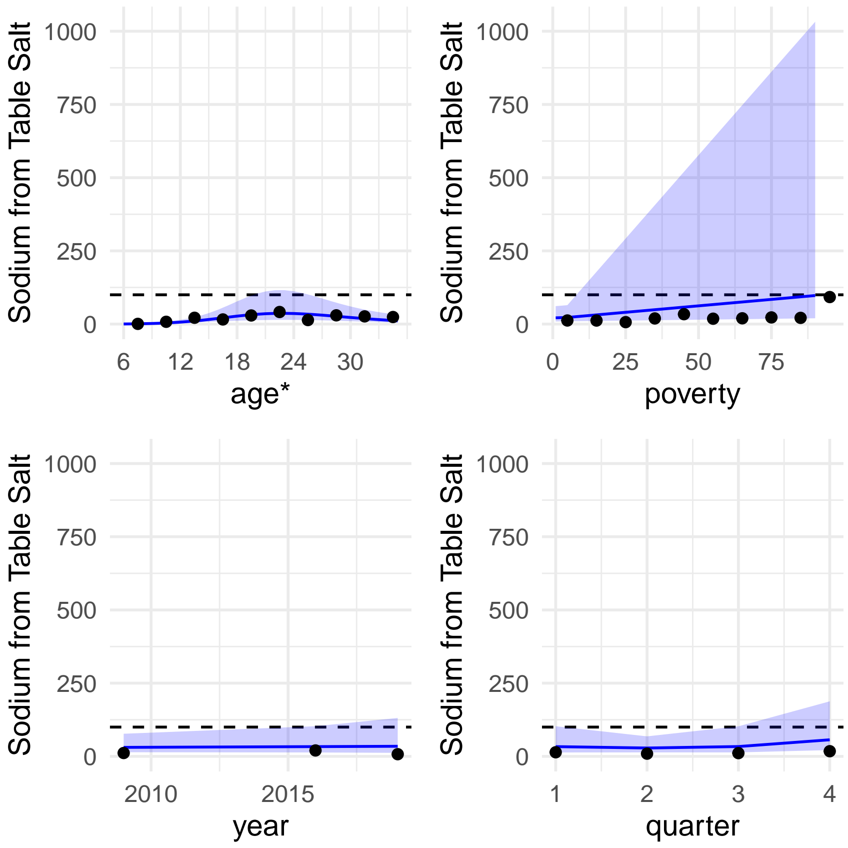

```
## # A tibble: 1 x 10
##   null.deviance df.null logLik deviance df.residual  nobs MOD    MSET  MYVA MNAM 
##           <dbl>   <int>  <dbl>    <dbl>       <dbl> <int> <chr> <dbl> <dbl> <chr>
## 1         5762.    2886 -2623.    5246.         525  2887 M304      2     4 M304
```

```
## # A tibble: 9 x 8
##   term         estimate std.error statistic  p.value MOD      PFW     PFD
##   <chr>           <dbl>     <dbl>     <dbl>    <dbl> <chr>  <dbl>   <dbl>
## 1 (Intercept) -13.4      22.0       -0.611  0.541    M304  1      0.678
## 2 EDM          -0.131     0.0376    -3.49   0.000516 M304  0.0449 0.00393
## 3 EDML          2.99      0.785      3.81   0.000156 M304  0.0139 0.00140
## 4 BSEX         -0.0368    0.0664    -0.555  0.579    M304  1      0.700
## 5 PPOB          0.00401   0.00207    1.94   0.0525   M304  1      0.132
## 6 AAEN          0.00286   0.0106     0.269  0.788    M304  1      0.857
## 7 FTEN2        -0.0389    0.155     -0.251  0.802    M304  1      0.863
## 8 FTEN3         0.00186   0.131      0.0141 0.989    M304  1      0.990
## 9 FTEN4         0.125     0.125      1.01   0.315    M304  1      0.466
```

**Figure S05.5E: Energy Contribution of Trans Fat among TF consumers only.**

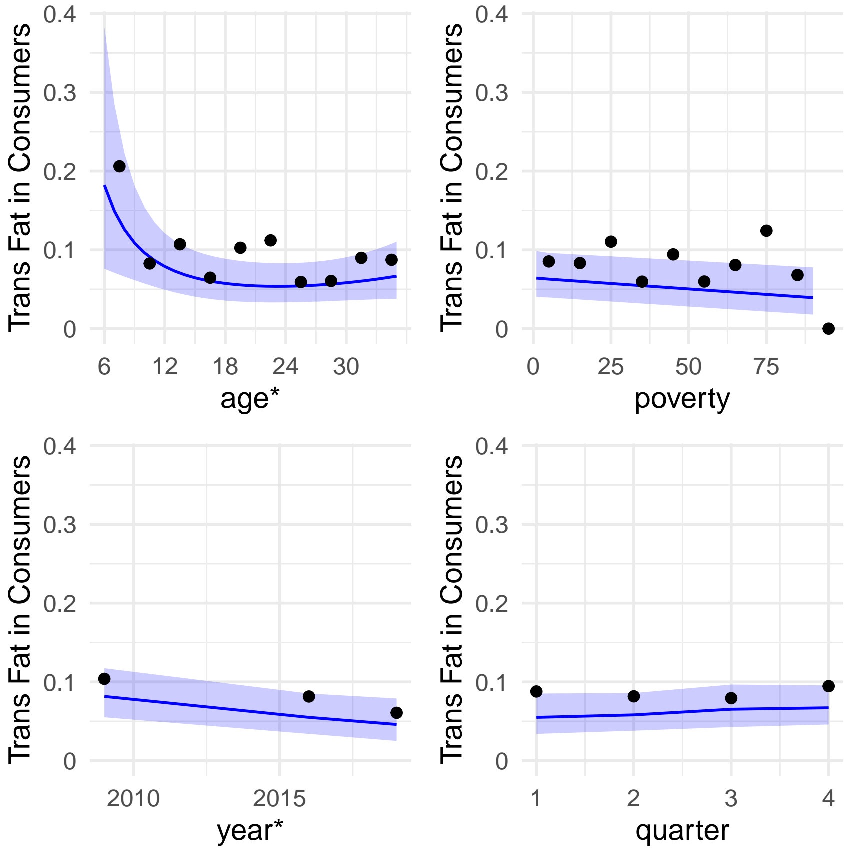

```
## # A tibble: 1 x 10
##   null.deviance df.null logLik deviance df.residual  nobs MOD    MSET  MYVA MNAM 
##           <dbl>   <int>  <dbl>    <dbl>       <dbl> <int> <chr> <dbl> <dbl> <chr>
## 1          4.36     779  -2.10     4.19         334   780 M305      2     5 M305
```

```
## # A tibble: 9 x 8
##   term         estimate std.error statistic p.value MOD     PFW    PFD
##   <chr>           <dbl>     <dbl>     <dbl>   <dbl> <chr> <dbl>  <dbl>
## 1 (Intercept)  5.71      2.28         2.50   0.0128 M305  0.961 0.0507
## 2 EDM          0.00433   0.00225      1.93   0.0549 M305  1     0.132
## 3 EDML        -0.100     0.0447      -2.25   0.0253 M305  1     0.0759
## 4 BSEX        -0.00149   0.00764     -0.195  0.846  M305  1     0.891
## 5 PPOB        -0.000241  0.000159    -1.52   0.130  M305  1     0.248
## 6 AAEN        -0.00261   0.00114     -2.30   0.0222 M305  1     0.0686
## 7 FTEN2        0.00251   0.0116       0.216  0.829  M305  1     0.883
## 8 FTEN3        0.00781   0.0123       0.637  0.525  M305  1     0.666
## 9 FTEN4        0.00910   0.0119       0.762  0.447  M305  1     0.590
```

#### Section S05.6 Nutrient Intakes according to Ultra-processed Intake.

In this section, figures are presented using a format similar to figures 2 and 3 of a paper (Neri et al. 2022) which, among other points, examines the variation in selected nutrient intakes according to quintiles of ultra-processed food intake.

The first figure shows the estimated quintiles.

**Figure S05.60: Quintiles of Ultra-processed Intake.**

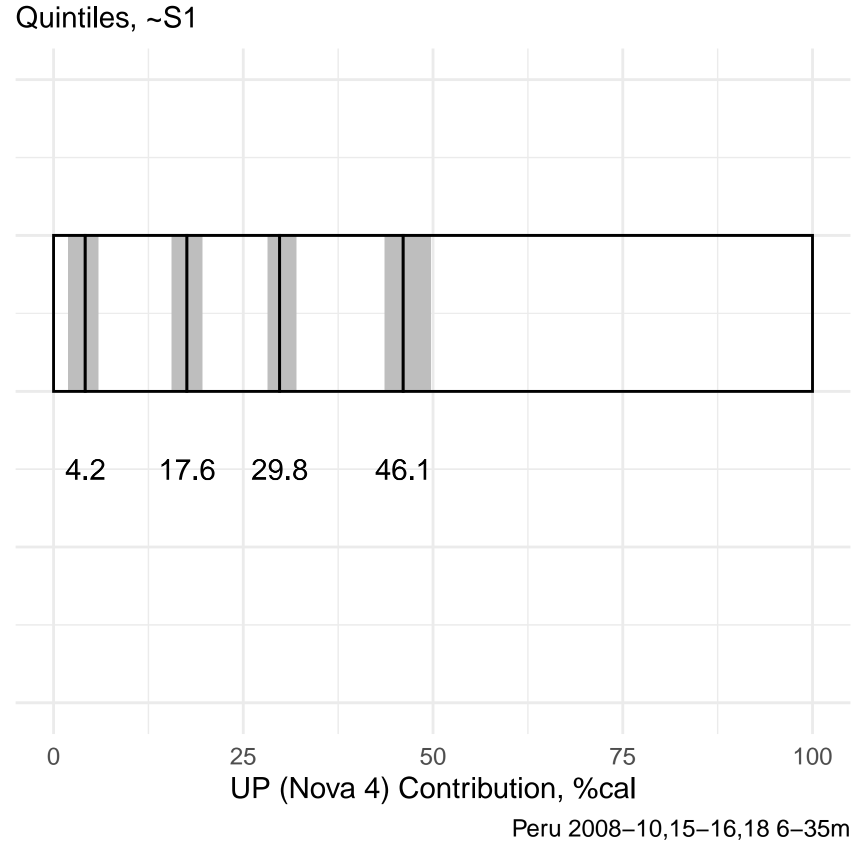

The following figure pairs show the results for each nutrient. The first figure in each pair (like Neri's figure 2) shows the backtransformed means of intake versus the ultra-processed intake. The solid black dots are the sample weighted estimates with their corresponding 95% confidence intervals as error bars. The dashed horizontal line shows the PNIG limit (or 1.5 for energy). The solid line shows the model prediction, after adjustment by age, sex, and district poverty. The 95% confidence band is the gray shadow. The gray dots are the individual values. Some vertical scales have been truncated to closely resemble Neri's paper, so some points are excluded. The second figure in each pair (like Neri's figure 3) shows the estimated rate of increase intake per 10% increase of ultra-processed intake. Two calculations are shown, with and without transformation.

**Figure S05.6A Free Sugars.**

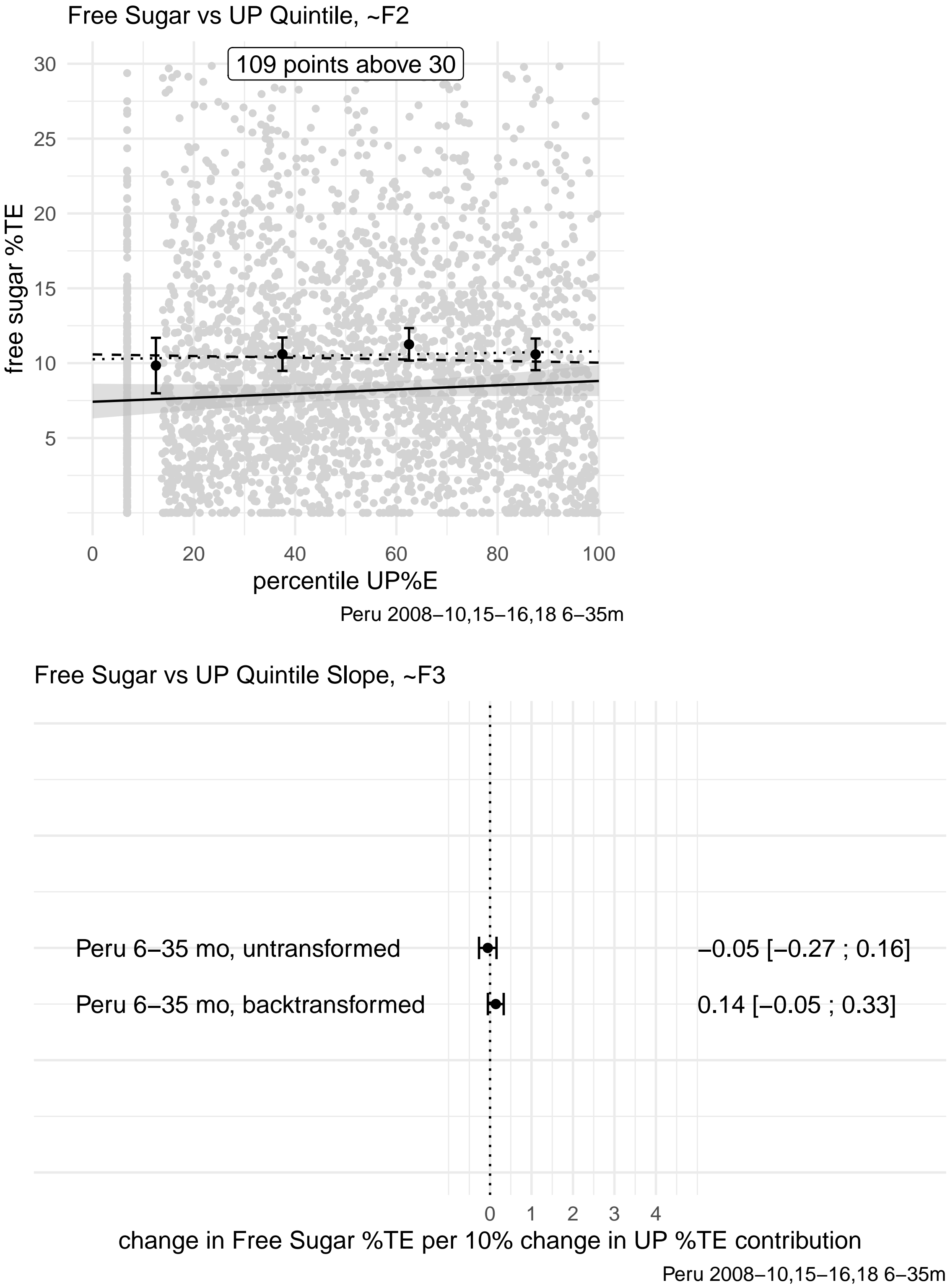

**Figure S05.6B Total Fat.**

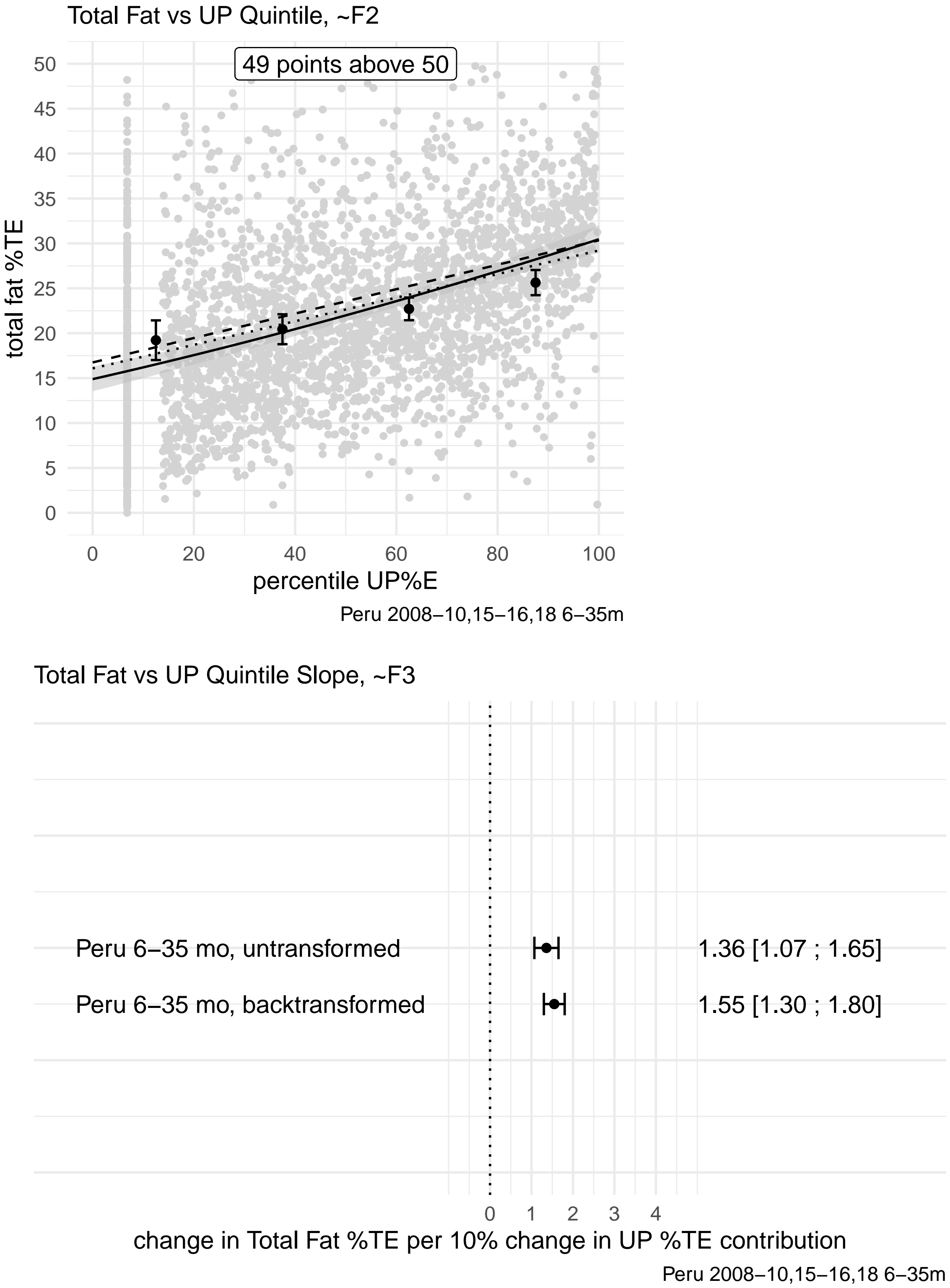

**Figure S05.6C Saturated Fat.**

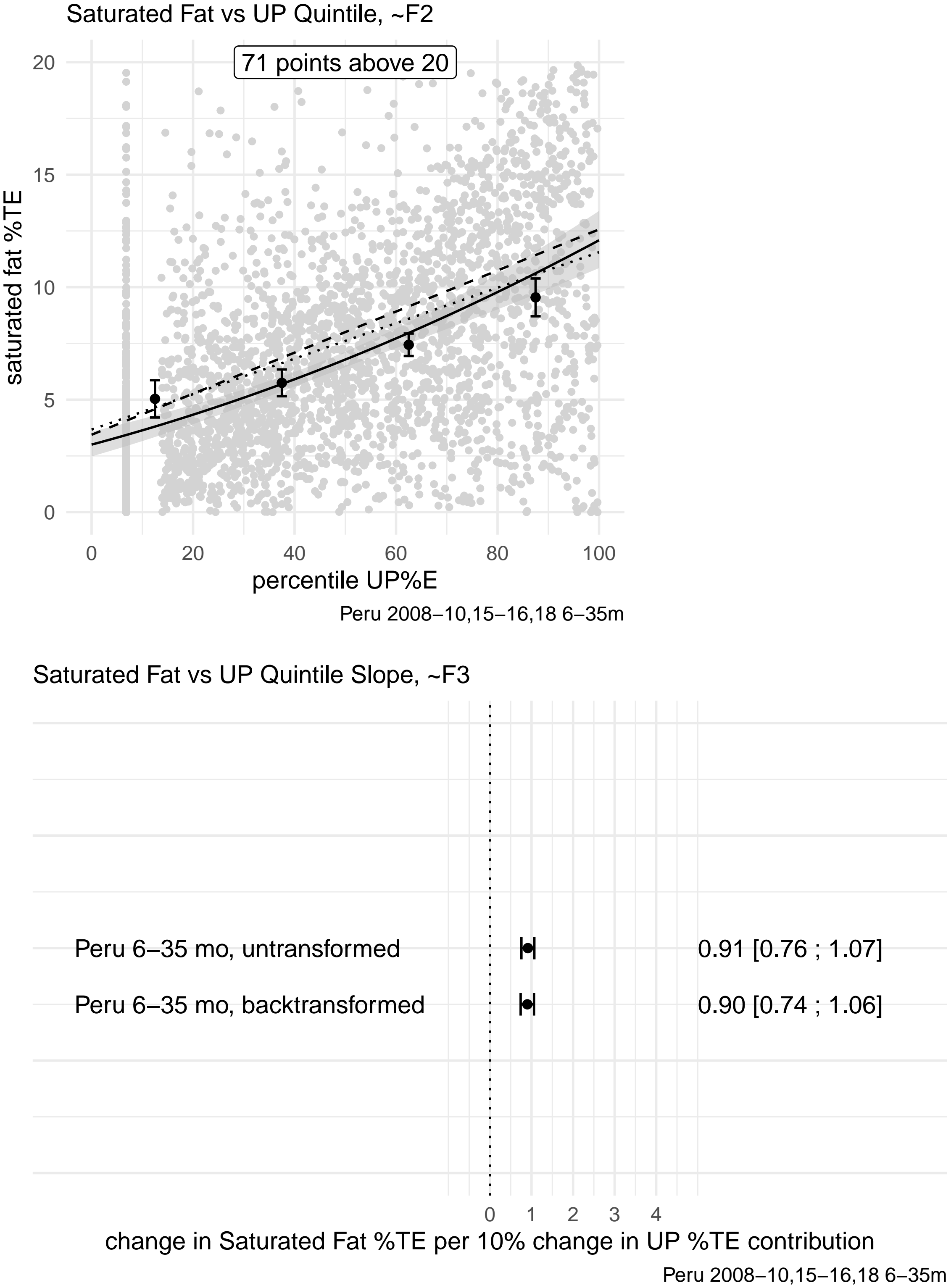

**Figure S05.6D Trans Fat.**

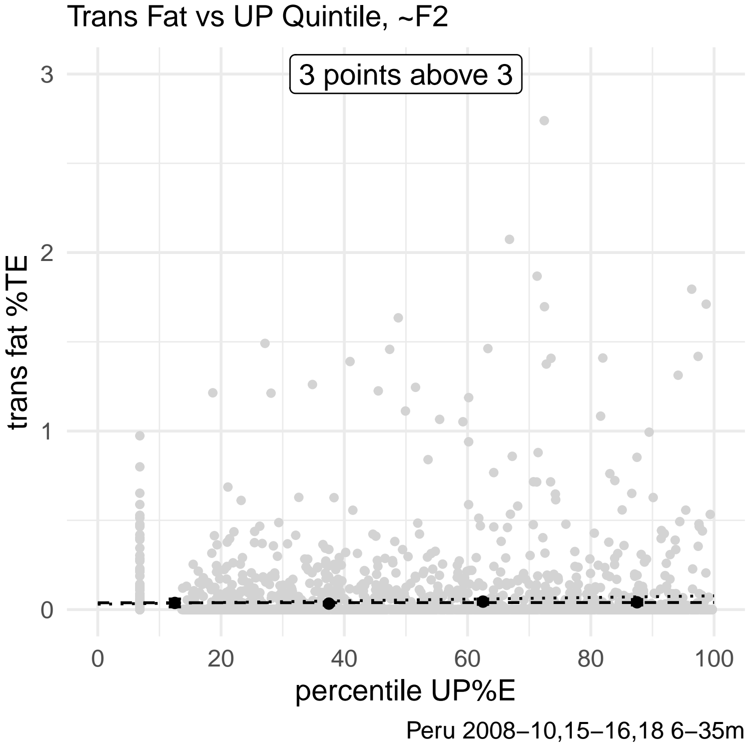

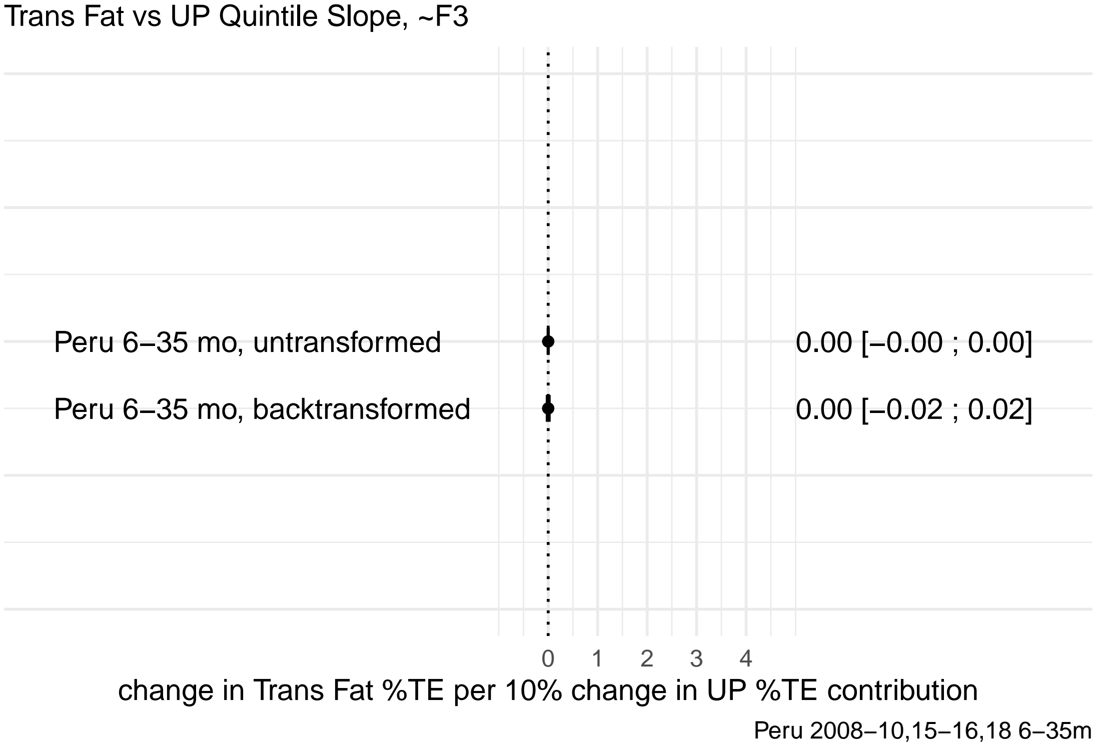

**Figure S05.6E Sodium.**

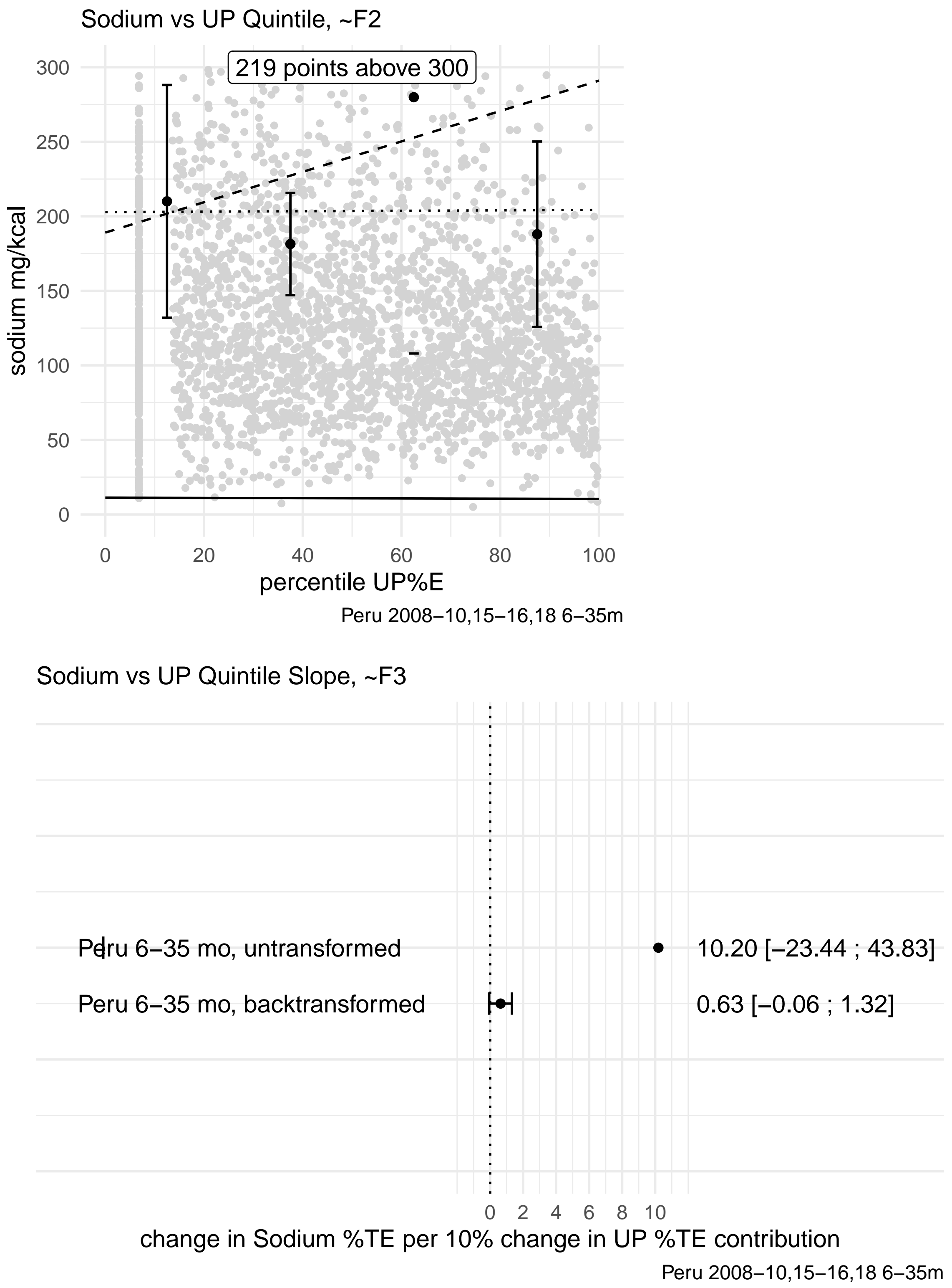

**Figure S05.6F Energy/Requirement.**

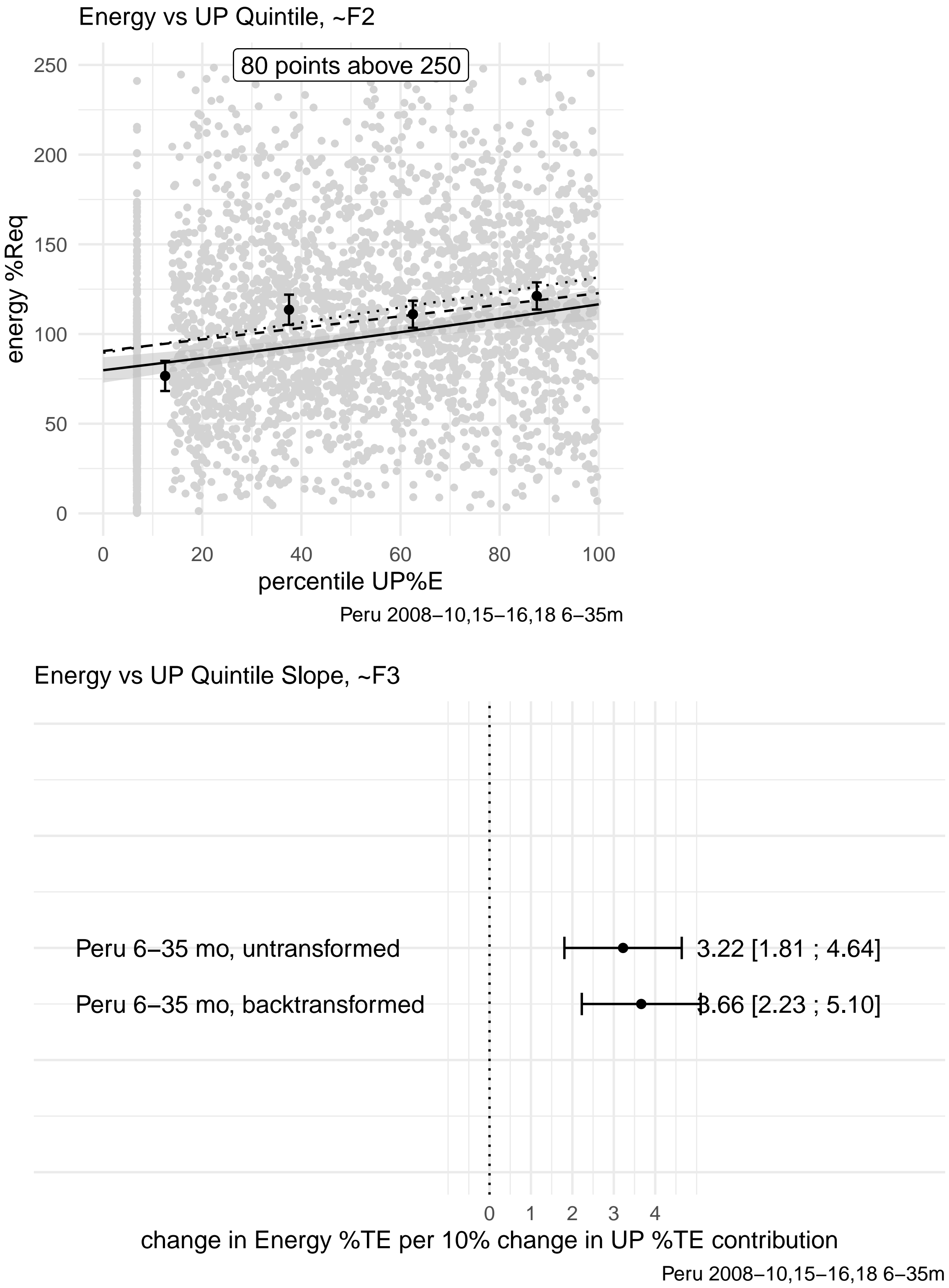

**Figure S05.6G Fiber.**

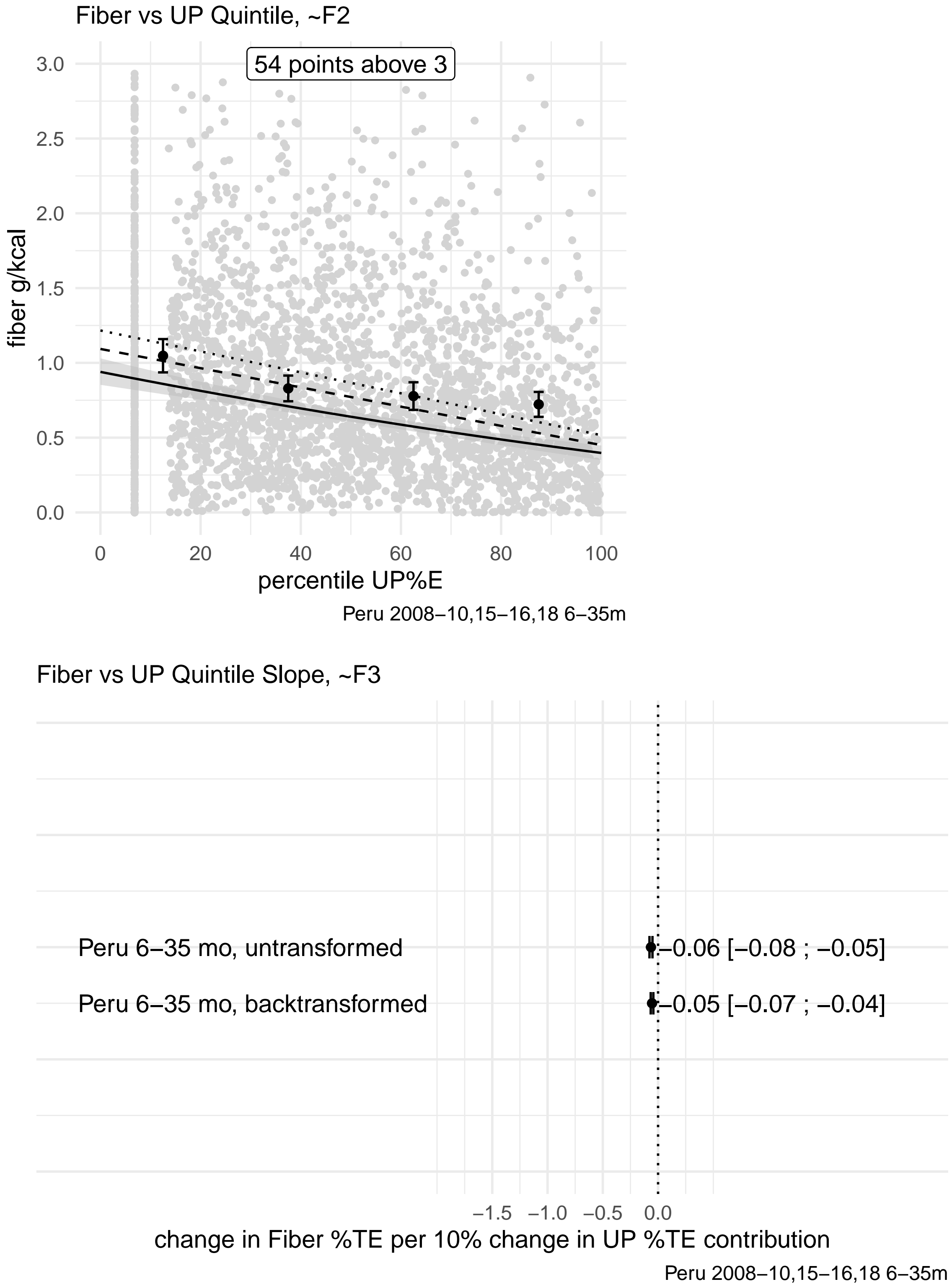

**Figure S05.6H Energy Density.**

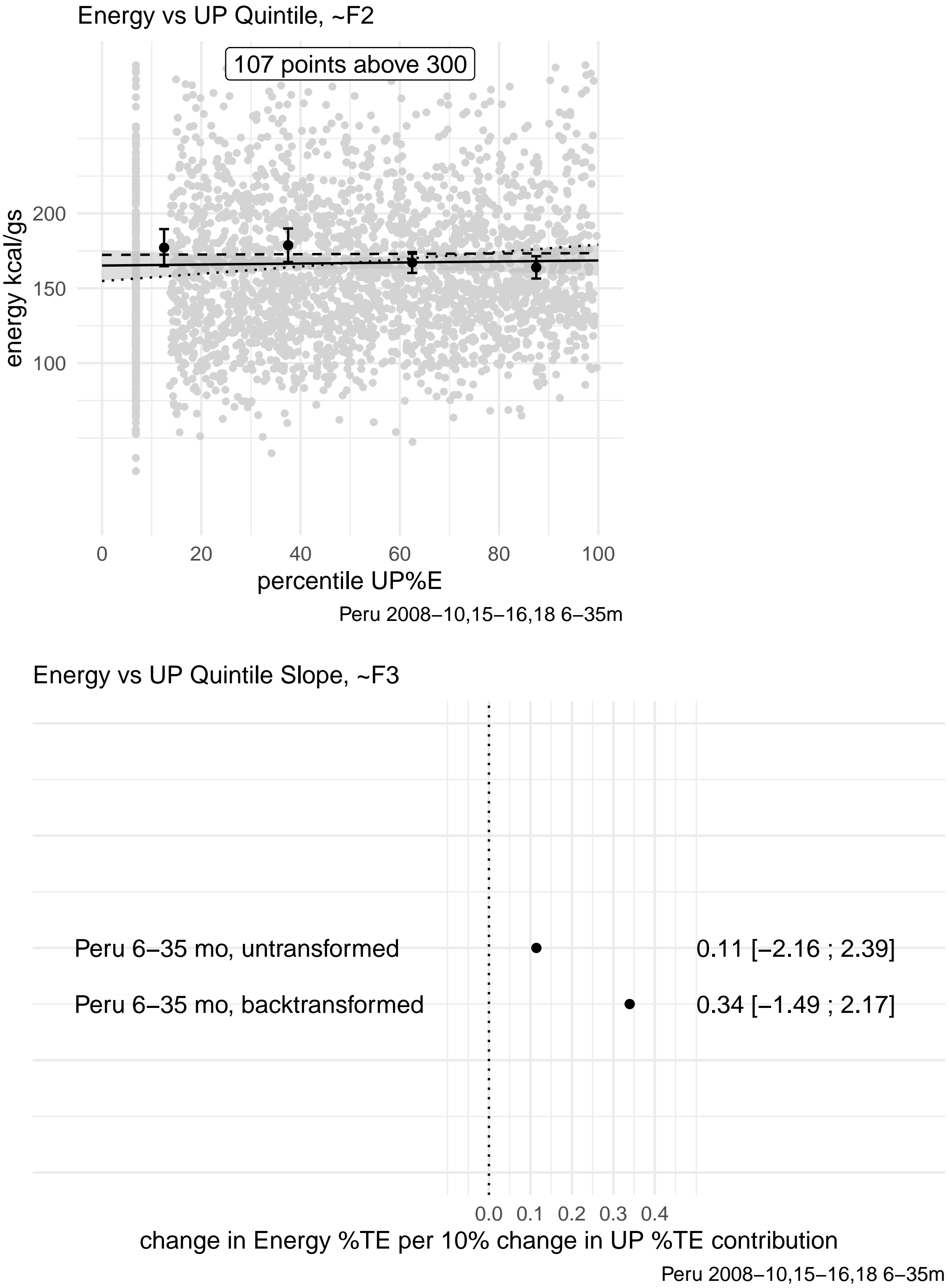

### Supplement S97 System Configuration

```r
p$SESI$R.version$version.string# R version
```

```
## [1] "R version 4.6.1 (2026-06-24 ucrt)"
```

```r
p$SESI$platform# Platform
```

```
## [1] "x86_64-w64-mingw32/x64"
```

```r
p$SESI$locale# Locale
```

```
## [1] "LC_COLLATE=Spanish_Peru.utf8;LC_CTYPE=Spanish_Peru.utf8;LC_MONETARY=Spanish_Peru.utf8;LC_NUMERI[illegible]
```

```r
p$SESI$tzone;p$SESI$tzcode_type # Time Zone
```

```
## [1] "America/Lima"
## [1] "internal"
```

```r
p$SESI$running# OS
```

```
## [1] "Windows 11 x64 (build 26300)"
```

```r
p$SESI$RNGkind;p$SESI$matprod# Math
```

```
## [1] "Mersenne-Twister" "Inversion"        "Rejection"
## [1] "default"
```

```r
p$SESI$BLAS;p$SESI$LAPACK;p$SESI$LA_version# Algebra
```

```
## [1] ""
## [1] ""
## [1] "3.12.1"
```

```r
p$SESI$system.codepage;p$SESI$codepage# Code Page
```

```
## [1] 65001
## [1] 65001
```

```r
p$SPAK# Explicitly loaded packages (require, library, ::)
```

```
##  [1] "tidyverse"    "future"       "survey"       "gamlss"       "parallel"     "haven"        "read[illegible]
## [16] "cowplot"      "quantreg"     "srvyr"        "labelled"     "lubridate"    "broom"        "flex[illegible]
```

```r
p$SESI$basePkgs # Attached base packages
```

```
## [1] "stats"     "graphics"  "grDevices" "utils"     "datasets"  "methods"   "base"
```

```r
names(p$SESI$otherPkgs) # Other attached packages
```

```
##  [1] "flextable" "lubridate" "forcats"   "stringr"   "dplyr"     "purrr"     "readr"     "tidyr"
```

```r
names(p$SESI$loadedOnly)# Other loaded packages (not attached)
```

```
##  [1] "tidyselect"        "viridisLite"       "DHARMa"            "farver"            "S7"
## [12] "lifecycle"         "survival"          "magrittr"          "compiler"          "rlang"
## [23] "askpass"           "htmlwidgets"       "xml2"              "RColorBrewer"      "withr"
## [34] "survey"            "cli"               "rmarkdown"         "ragg"              "reformulas"
## [45] "splines"           "parallel"          "mitools"           "vctrs"             "boot"
## [56] "systemfonts"       "plotly"            "glue"              "nloptr"            "ggstats"
## [67] "htmltools"         "openssl"           "R6"                "ggpattern"         "textshaping"
## [78] "fontLiberation"    "zip"               "Rcpp"              "uuid"              "nlme"
```

```r
print(m,n=nrow(m))# List of Package Versions
```

```
## # A tibble: 116 x 4
##     Package           Version Depends
##     <chr>             <chr>   <chr>
##   1 askpass           1.2.1    <NA>
##   2 base              4.6.1    <NA>
##   3 boot              1.3-32  "R (>= 3.0.0), graphics, stats"
##   4 broom             1.0.13  "R (>= 4.1)"
##   5 cards             0.8.1   "R (>= 4.1)"
##   6 cli               3.6.6   "R (>= 3.4)"
##   7 compiler          4.6.1    <NA>
##   8 cowplot           1.2.0   "R (>= 3.5.0)"
##   9 data.table        1.18.4  "R (>= 3.4.0)"
##  10 datasets          4.6.1    <NA>
##  11 DBI               1.3.0   "methods, R (>= 3.0.0)"
##  12 DescTools         0.99.60 "base, stats, R (>= 4.2.0)"
##  13 DHARMa            0.5.0   "R (>= 3.5.0)"
##  14 dichromat         2.0-0.1 "R (>= 2.10), stats"
##  15 digest            0.6.39  "R (>= 3.3.0)"
##  16 dplyr             1.2.1   "R (>= 4.1.0)"
##  17 evaluate          1.0.5   "R (>= 3.6.0)"
##  18 farver            2.1.2    <NA>
##  19 fastmap           1.2.0    <NA>
##  20 flextable         0.10.0   <NA>
##  21 fontBitstreamVera 0.1.1   "R (>= 3.0.0)"
##  22 fontLiberation    0.1.0   "R (>= 3.0)"
##  23 fontquiver        0.2.1   "R (>= 3.0.0)"
##  24 forcats           1.0.1   "R (>= 4.1)"
##  25 future            1.70.0  "R (>= 3.2.0)"
##  26 future.apply      1.20.2  "R (>= 3.2.0), future (>= 1.49.0)"
##  27 gamlss            5.5-0   "R (>= 4.1.0), graphics, stats, splines, utils, grDevices,\ngamlss.data[illegible]
##  28 gdtools           0.5.1   "R (>= 4.0.0)"
##  29 generics          0.1.4   "R (>= 3.6)"
##  30 GGally            2.4.0   "ggplot2 (>= 3.5.2), R (>= 4.3)"
##  31 ggmosaic          0.3.3   "ggplot2 (>= 3.3.0), R (>= 3.5.0)"
##  32 ggpattern         1.3.1   "R (>= 4.1)"
##  33 ggplot2           4.0.3   "R (>= 4.1)"
##  34 ggrepel           0.9.8   "R (>= 4.1.0), ggplot2 (>= 3.5.2)"
##  35 ggstats           0.13.0  "R (>= 4.2)"
##  36 glue              1.8.1   "R (>= 4.1)"
##  37 graphics          4.6.1    <NA>
##  38 grDevices         4.6.1    <NA>
##  39 grid              4.6.1    <NA>
##  40 gtable            0.3.6   "R (>= 4.0)"
##  41 gtsummary         2.5.1   "R (>= 4.2)"
##  42 haven             2.5.5   "R (>= 3.6)"
##  43 hms               1.1.4    <NA>
##  44 htmltools         0.5.9   "R (>= 2.14.1)"
##  45 htmlwidgets       1.6.4    <NA>
##  46 httr              1.4.8   "R (>= 3.6)"
##  47 jsonlite          2.0.0   "methods"
##  48 knitr             1.51    "R (>= 3.6.0)"
##  49 labeling          0.4.3    <NA>
```

```
##  50 labelled          2.16.0  "R (>= 3.2)"
##  51 lattice           0.22-9  "R (>= 4.0.0)"
##  52 lazyeval          0.2.3   "R (>= 3.1.0)"
##  53 lifecycle         1.0.5   "R (>= 3.6)"
##  54 lme4              2.0-6   "R (>= 3.6), Matrix, methods, stats"
##  55 lubridate         1.9.5   "methods, R (>= 3.2)"
##  56 magrittr          2.0.5   "R (>= 3.4.0)"
##  57 MASS              7.3-66  "R (>= 4.4.0), grDevices, graphics, stats, utils"
##  58 Matrix            1.7-5   "R (>= 4.4), methods"
##  59 methods           4.6.1    <NA>
##  60 minqa             1.2.8    <NA>
##  61 mitools           2.4      <NA>
##  62 nlme              3.1-170 "R (>= 3.6.0)"
##  63 nloptr            2.2.1    <NA>
##  64 officer           0.7.6    <NA>
##  65 openssl           2.4.2    <NA>
##  66 otel              0.2.0   "R (>= 3.6.0)"
##  67 parallel          4.6.1    <NA>
##  68 patchwork         1.3.2    <NA>
##  69 pillar            1.11.1   <NA>
##  70 pkgconfig         2.0.3    <NA>
##  71 plotly            4.12.0  "R (>= 3.5.0), ggplot2 (>= 3.0.0)"
##  72 png               0.1-9   "R (>= 2.9.0)"
##  73 purrr             1.2.2   "R (>= 4.1)"
##  74 qgam              2.0.0   "R (>= 4.0), mgcv (>= 1.9)"
##  75 quantreg          6.1     "R (>= 3.5), stats, SparseM"
##  76 R6                2.6.1   "R (>= 3.6)"
##  77 ragg              1.5.2    <NA>
##  78 rbibutils         2.4.1   "R (>= 2.10)"
##  79 RColorBrewer      1.1-3   "R (>= 2.0.0)"
##  80 rcompanion        2.5.2   "R (>= 4.4.0)"
##  81 Rcpp              1.1.2   "R (>= 3.5.0)"
##  82 Rdpack            2.6.6   "R (>= 2.15.0), methods"
##  83 readr             2.2.0   "R (>= 4.1)"
##  84 readxl            1.5.0   "R (>= 4.1)"
##  85 reformulas        0.4.4    <NA>
##  86 rlang             1.3.0   "R (>= 4.0.0)"
##  87 rmarkdown         2.31    "R (>= 3.0)"
##  88 S7                0.2.2   "R (>= 3.5.0)"
##  89 scales            1.4.0   "R (>= 4.1)"
##  90 splines           4.6.1    <NA>
##  91 srvyr             1.3.1    <NA>
##  92 stats             4.6.1    <NA>
##  93 stringi           1.8.7   "R (>= 3.4)"
##  94 stringr           1.6.0   "R (>= 4.1.0)"
##  95 survey            4.5     "R (>= 4.1.0), grid, methods, Matrix, survival"
##  96 survival          3.8-9   "R (>= 4.1.0)"
##  97 svydiags          0.7     "MASS, Matrix, survey"
##  98 systemfonts       1.3.2   "R (>= 3.2.0)"
##  99 textshaping       1.0.5   "R (>= 3.2.0)"
## 100 tibble            3.3.1   "R (>= 3.4.0)"
## 101 tidyr             1.3.2   "R (>= 4.1.0)"
## 102 tidyselect        1.2.1   "R (>= 3.4)"
## 103 tidyverse         2.0.0   "R (>= 3.3)"
```

```
## 104 timechange        0.4.0   "R (>= 3.3)"
## 105 tools             4.6.1    <NA>
## 106 tzdb              0.5.0   "R (>= 4.0.0)"
## 107 utf8              1.2.6   "R (>= 2.10)"
## 108 utils             4.6.1    <NA>
## 109 uuid              1.2-2   "R (>= 2.9.0)"
## 110 vctrs             0.7.3   "R (>= 4.0.0)"
## 111 viridisLite       0.4.3   "R (>= 2.10)"
## 112 withr             3.0.3   "R (>= 3.6.0)"
## 113 xfun              0.60    "R (>= 3.2.0)"
## 114 xml2              1.6.0   "R (>= 3.6.0)"
## 115 yaml              2.3.12   <NA>
## 116 zip               3.0.1    <NA>
```

### Supplement S98 Literature Search

- https://pubmed.ncbi.nlm.nih.gov/?term=free+sugar+intake+children+national+survey
- https://pubmed.ncbi.nlm.nih.gov/?term=fat%20intake%20children%20national%20survey%20review

### Supplement S99 Extended Bibliography

1. Amoutzopoulos B, Steer T, Roberts C, Collins D, Page P. Free and Added Sugar Consumption and Adherence to Guidelines: The UK National Diet and Nutrition Survey (2014/15-2015/16). Nutrients. 2020 Feb 1;12(2):393. doi:10.3390/nu12020393 PubMed PMID: 32024147; PubMed Central PMCID: PMC7071218.
2. Anater AS, Hampton JC, Lopes T do VC, Giuntini EB, Campos VC, Harnack LJ, et al. Nutrient Intakes among Brazilian Children Need Improvement and Show Differences by Region and Socioeconomic Level. Nutrients. 2022 Jan 22;14(3):485. doi:10.3390/nu14030485 PubMed PMID: 35276843; PubMed Central PMCID: PMC8837958.
3. Araya C, Corvalán C, Cediel G, Taillie LS, Reyes M. Ultra-Processed Food Consumption Among Chilean Preschoolers Is Associated With Diets Promoting Non-communicable Diseases. Front Nutr. 2021;8:601526. doi:10.3389/fnut.2021.601526 PubMed PMID: 33842518; PubMed Central PMCID: PMC8032866.
4. Argentina, Ministerio de Salud. ENNyS Encuesta Nacional de Nutrición y Salud - Documento de Resultados 2007 [Internet]. Buenos Aires, AR: MS; 2008. Available from: http://www.extensioncbc.com.ar/wp-content/uploads/ENNyS-2007.pdf
5. Arora A, Rahaman KS, Parmar JS, Gupta A, Evans N, Chandio N, et al. Trajectories of Sugar-Sweetened Beverage Intake in Early Life: Evidence from a Birth Cohort Study. Nutrients. 2024 Jul 19;16(14):2336. doi:10.3390/nu16142336 PubMed PMID: 39064778; PubMed Central PMCID: PMC11279875.
6. Ashraf R, Duncan AM, Darlington G, Buchholz AC, Haines J, Ma DWL, et al. The degree of food processing contributes to sugar intakes in families with preschool-aged children. Clin Nutr ESPEN. 2024 Feb;59:37–47. doi:10.1016/j.clnesp.2023.11.010 PubMed PMID: 38220399.
7. Asociación Benéfica Prisma. Análisis Nutricional de la Dieta según Requerimientos y Adecuación (ANDREA®). Lima, PE: Prisma; 2003.
8. Azaïs-Braesco V, Sluik D, Maillot M, Kok F, Moreno LA. A review of total & added sugar intakes and dietary sources in Europe. Nutr J. 2017 Jan 21;16(1):6. doi:10.1186/s12937-016-0225-2 PubMed PMID: 28109280; PubMed Central PMCID: PMC5251321.
9. Baratto PS, Hoffman DJ, Valmórbida JL, Leffa PS, Feldens CA, Vitolo MR. Effectiveness of an Intervention to Prevent Ultra-Processed Foods and Added Sugar in the First Year of Life: A Multicentre Randomised Controlled Trial in Brazil. J Hum Nutr Diet. 2025 Feb;38(1):e70022. doi:10.1111/jhn.70022 PubMed PMID: 39957417; PubMed Central PMCID: PMC11831244.
10. Baratto PS, Sangalli CN, Leffa PDS, Valmorbida JL, Vitolo MR. Associations between children’s dietary patterns, excessive weight gain, and obesity risk: cohort study nested to a randomized field trial. Rev Paul Pediatr. 2025;43:e2024117. doi:10.1590/1984-0462/2025/43/2024117 PubMed PMID: 40136118; PubMed Central PMCID: PMC11940748.
11. Bell LK, Nguyen HV, Ha DH, Devenish-Coleman G, Golley RK, Do LG, et al. Predictors of Free Sugars Intake Trajectories across Early Childhood-Results from the SMILE Birth Cohort Study. Int J Environ Res Public Health. 2024 Feb 2;21(2):174. doi:10.3390/ijerph21020174 PubMed PMID: 38397665; PubMed Central PMCID: PMC10888386.
12. Benjamini Y, Hochberg Y. Controlling the False Discovery Rate: A Practical and Powerful Approach to Multiple Testing. Journal of the Royal Statistical Society Series B (Methodological). 1995;57(1):289–300.
13. Berón C, Toledo C, Köncke F, Klaczko I, Carriquiry A, Cediel G, et al. Productos procesados y ultraprocesados y su relación con la calidad de la dieta en niños [Produtos processados e ultraprocessados e sua relação com a qualidade da dieta em crianças] [Processed and ultra-processed products and their relationship to quality of diet in children]. Rev Panam Salud Publica. 2022;46:e67. doi: 10.26633/RPSP.2022.67 PubMed PMID: 35855442; PubMed Central PMCID: PMC9288221.
14. Box GEP, Cox DR. An Analysis of Transformations. Journal of the Royal Statistical Society Series B (Methodological). 1964;26(2):211–52.
15. Brown A, Trimble M, Sokal-Gutierrez K, Fernald L, Madsen K, Turton B. Sugar-Sweetened Beverages, Foods of Low Nutritional Value, and Child Undernutrition in Cambodia. Int J Environ Res Public Health. 2024 Feb 1;21(2):169. doi:10.3390/ijerph21020169 PubMed PMID: 38397660; PubMed Central PMCID: PMC10887798.
16. Brown J. BBC Future [Internet]. 2025 [cited 2025 Sep 1]. Is a low-salt diet as unhealthy as having too

much? Available from: https://www.bbc.com/future/article/20181029-eating-less-salt-benefits

17. Budreviciute A, Damiati S, Sabir DK, Onder K, Schuller-Goetzburg P, Plakys G, et al. Management and Prevention Strategies for Non-communicable Diseases (NCDs) and Their Risk Factors. Front Public Health. 2020;8:574111. doi:10.3389/fpubh.2020.574111 PubMed PMID: 33324597; PubMed Central PMCID: PMC7726193.
18. Bueno MB, Fisberg RM, Maximino P, Rodrigues G de P, Fisberg M. Nutritional risk among Brazilian children 2 to 6 years old: a multicenter study. Nutrition. 2013 Feb;29(2):405–10. doi:10.1016/j.nut.2012.06.012 PubMed PMID: 23312762.
19. Camara AO da, Rodrigues LG, Ferreira T da S, Moraes OMG de. Sodium found in processed cow milk and estimated intake by infants. J Pediatr (Rio J). 2021;97(6):665–9. doi:10.1016/j.jped.2021.02.003 PubMed PMID: 33722532; PubMed Central PMCID: PMC9432180.
20. Campos-Sánchez M, Ricaldi-Sueldo R, Miranda-Cuadros M, Equipo MONIN. Diseño del Monitoreo Nacional de Indicadores Nutricionales (MONIN), Peru 2007-2010]. Rev Peru Med Exp Salud Publica. 2011 Jun;28(2):210–21. PubMed PMID: 21845300.
21. Cartagena DC, Ameringer SW, McGrath J, Jallo N, Masho SW, Myers BJ. Factors contributing to infant overfeeding with Hispanic mothers. J Obstet Gynecol Neonatal Nurs. 2014;43(2):139–59. doi:10.1111/1552-6909.12279 PubMed PMID: 24502196.
22. Cediel G, Reyes M, da Costa Louzada ML, Martinez Steele E, Monteiro CA, Corvalán C, et al. Ultra-processed foods and added sugars in the Chilean diet (2010). Public Health Nutr. 2018 Jan;21(1):125–33. doi:10.1017/S1368980017001161 PubMed PMID: 28625223.
23. Chang K, Khandpur N, Neri D, Touvier M, Huybrechts I, Millett C, et al. Association Between Childhood Consumption of Ultraprocessed Food and Adiposity Trajectories in the Avon Longitudinal Study of Parents and Children Birth Cohort. JAMA Pediatr. 2021 Sep 1;175(9):e211573. doi:10.1001/jamapediatrics.2021.1573 PubMed PMID: 34125152; PubMed Central PMCID: PMC8424476.
24. Crowe M, O'Sullivan M, Cassetti O, O'Sullivan A. Estimation and consumption pattern of free sugar intake in 3-year-old Irish preschool children. Eur J Nutr. 2020 Aug;59(5):2065–74. doi:10.1007/s00394-019-02056-8 PubMed PMID: 31325041; PubMed Central PMCID: PMC7351867.
25. da Veiga Ued F, Félix PV, Nogueira-de-Almeida CA, Fisberg M. Intake of Table Sugar and Their Corresponding Food Sources in Adults from the 2017-2018 Brazilian National Dietary Survey. Nutrients. 2024 Apr 7;16(7):1085. doi:10.3390/nu16071085 PubMed PMID: 38613118; PubMed Central PMCID: PMC11013856.
26. De Amicis R, Mambrini SP, Pellizzari M, Foppiani A, Bertoli S, Battezzati A, et al. Ultra-processed foods and obesity and adiposity parameters among children and adolescents: a systematic review. Eur J Nutr. 2022 Aug;61(5):2297–311. doi:10.1007/s00394-022-02873-4 PubMed PMID: 35322333; PubMed Central PMCID: PMC8942762.
27. De Cosmi V, Scaglioni S, Agostoni C. Early Taste Experiences and Later Food Choices. Nutrients. 2017 Feb 4;9(2):107. doi:10.3390/nu9020107 PubMed PMID: 28165384; PubMed Central PMCID: PMC5331538.
28. De-Regil LM, Montez J, Mahy L, da Silva Gomes F, Engelhardt K, Engesveen K, et al. Global action on ultra-processed foods: a health, equity, and sustainability imperative. Lancet. 2025 Dec 6;406(10520):2608–10. doi:10.1016/S0140-6736(25)02326-8 PubMed PMID: 41270765.
29. Deitchler M, Arimond M, Carriquiry A, Hotz C, Tooze JA. Planning and Design Considerations for Quantitative 24-Hour Recall Dietary Surveys in Low- and Middle-Income Countries [Technical Brief] [Internet]. Washington, DC, USA: Intake – Center for Dietary Assessment/FHI Solutions; 2020 Jan. (Survey Guidance Document). Available from: https://www.intake.org/index.php/resource/planning-and-design-considerations-quantitative-24-hour-recall-dietary-surveys-low-and
30. Devenish G, Golley R, Mukhtar A, Begley A, Ha D, Do L, et al. Free Sugars Intake, Sources and Determinants of High Consumption among Australian 2-Year-Olds in the SMILE Cohort. Nutrients. 2019 Jan 13;11(1):161. doi:10.3390/nu11010161 PubMed PMID: 30642136; PubMed Central PMCID: PMC6356352.
31. Devenish G, Ytterstad E, Begley A, Do L, Scott J. Intake, sources, and determinants of free sugars intake in Australian children aged 12-14 months. Matern Child Nutr. 2019 Apr;15(2):e12692. doi:10.1111/mcn.12692 PubMed PMID: 30225982; PubMed Central PMCID: PMC7199044.
32. Di Cesare M, Sorić M, Bovet P, Miranda JJ, Bhutta Z, Stevens GA, et al. The epidemiological burden of

obesity in childhood: a worldwide epidemic requiring urgent action. BMC Med. 2019 Nov 25;17(1):212. doi:10.1186/s12916-019-1449-8 PubMed PMID: 31760948; PubMed Central PMCID: PMC6876113.

33. Diez-Canseco F, Cavero V, Alvarez Cano J, Saavedra-Garcia L, Taillie LS, Dillman Carpentier FR, et al. Design and approval of the nutritional warnings’ policy in Peru: Milestones, key stakeholders, and policy drivers for its approval. PLOS Glob Public Health. 2023;3(6):e0001121. doi:10.1371/journal.pgph.0001121 PubMed PMID: 37327194; PubMed Central PMCID: PMC10275441.
34. Dos Santos Rahal L, Gentil PC, Bortolini GA, Neves FS, Arguelhes BP. Ultra-processed foods in research and policy. Lancet. 2026 Mar 7;407(10532):948–9. doi:10.1016/S0140-6736(26)00109-1 PubMed PMID: 41794432.
35. Drake I, Abeyá Gilardon E, Mangialavori G, Biglieri A. Descripción del consumo de nutrientes según el nivel de procesamiento industrial de los alimentos: Encuesta Nacional de Nutrición y Salud - 2005. Archivos argentinos de pediatría. 2018 Oct;116(5):345–52. doi:10.5546/aap.2018.345
36. Dunford EK, Poti JM. Simulating the impact of sodium reduction from packaged foods on population sodium intake in US adults and children. Public Health Nutr. 2020 Feb;23(3):488–95. doi:10.1017/S1368980019002696 PubMed PMID: 31566172; PubMed Central PMCID: PMC7024048.
37. Dunn PK, Smyth GK. Randomized Quantile Residuals. Journal of Computational and Graphical Statistics. 1996;5(3):236–44. doi:10.2307/1390802
38. Dunn PK, Smyth GK. Generalized linear models with examples in R. New York, NY: Springer Science+Business Media; 2018.
39. Durán P, Mangialavori G, Biglieri A, Kogan L, Abeyá E. Estudio descriptivo de la situación nutricional en niños de 6-72 meses de la República Argentina: Resultados de la Encuesta Nacional de Nutrición y Salud (ENNyS). Archivos de Pediatría del Uruguay. 2011 Mar;82(1):47–58.
40. Efron B, Tibshirani RJ. An Introduction to the Bootstrap. New York; 1993. 456 p.
41. Fernandes Nilson EA, Pearson-Stuttard J, Collins B, Guzman-Castillo M, Capewell S, O’Flaherty M, et al. Estimated health and economic effects of different salt reduction strategies on cardiovascular disease in Brazil: a microsimulation analysis. Sci Rep. 2026 Apr 30. doi:10.1038/s41598-026-49991-1 PubMed PMID: 42062423.
42. Fisberg M, Kovalskys I, Gómez G, Rigotti A, Sanabria LYC, García MCY, et al. Total and Added Sugar Intake: Assessment in Eight Latin American Countries. Nutrients. 2018 Mar 22;10(4). doi:10.3390/nu10040389 PubMed PMID: 29565308; PubMed Central PMCID: PMC5946174.
43. Food and Agriculture Organization (FAO). Human energy requirements - Report of a Joint FAO/WHO/UNU Expert Consultation Rome, 17–24 October 2001 [Technical Report] [Internet]. Rome, IT: FAO; 2004. Technical Report no.: 1. Available from: http://www.fao.org/publications/card/es/c/e1faed04-3a4c-558d-8ec4-76a1a7323dcc/
44. Food and Agriculture Organization of the United Nations, editor. Fats and fatty acids in human nutrition: report of an expert consultation: 10-14 November 2008, Geneva [Internet]. Rome: Food and Agriculture Organization of the United Nations; 2010. 166 p. (FAO food and nutrition paper; no. 91). Available from: https://www.fao.org/fileadmin/user_upload/nutrition/docs/requirements/fatsandfattacidsreport.pdf
45. Forouhi NG, Krauss RM, Taubes G, Willett W. Dietary fat and cardiometabolic health: evidence, controversies, and consensus for guidance. BMJ. 2018 Jun 13;361:k2139. doi:10.1136/bmj.k2139 PubMed PMID: 29898882; PubMed Central PMCID: PMC6053258.
46. Foterek K, Buyken AE, Bolzenius K, Hilbig A, Nöthlings U, Alexy U. Commercial complementary food consumption is prospectively associated with added sugar intake in childhood. Br J Nutr. 2016 Jun;115(11):2067–74. doi:10.1017/S0007114516001367 PubMed PMID: 27079145.
47. Gaviria-Salinas L, Saldarriaga-Franco JF, González-Zapata LI, Cediel G. Consumption of critical nutrients and sweeteners related to the risk of chronic diseases in the population of Antioquia, according to the degree of food processing. Rev Saude Publica. 2024;58:31. doi:10.11606/s1518-8787.2024058005424 PubMed PMID: 39140513; PubMed Central PMCID: PMC11319031.
48. Gigandet S. Open Food Facts [Internet]. 2021 [cited 2021 Jun 23]. Open Food Facts - World. Available from: https://world.openfoodfacts.org
49. Grau RC, Ritchie LD, Patel A, Thompson HR. Association of Milk Fat Intake on BMI Change and Nutrient Intake in WIC-Enrolled Toddlers. J Nutr Educ Behav. 2026 Mar;58(3):159–66. doi:10.1016/j.jneb.2025.08.002 PubMed PMID: 41269184.

50. Harika RK, Cosgrove MC, Osendarp SJM, Verhoef P, Zock PL. Fatty acid intakes of children and adolescents are not in line with the dietary intake recommendations for future cardiovascular health: a systematic review of dietary intake data from thirty countries. Br J Nutr. 2011 Aug;106(3):307–16. doi:10.1017/S0007114511001528 PubMed PMID: 21554818.
51. Harrell FE. Regression modeling strategies: with applications to linear models, logistic and ordinal regression, and survival analysis. Second edition. New York, NY, USA: Springer; 2015. 582 p. (statistics).
52. Hartig F. DHARMa | Diagnostics for HierArchical Regression Models [Internet]. 2022 [cited 2021 Nov 28]. Available from: http://florianhartig.github.io/DHARMa/
53. Hastie T, Tibshirani R, Wainwright M. Statistical learning with sparsity: the lasso and generalizations. Boca Raton: CRC Press, Taylor & Francis Group; 2015. 351 p. (Monographs on statistics and applied probability; no. 143).
54. Imamura F, Micha R, Khatibzadeh S, Fahimi S, Shi P, Powles J, et al. Dietary quality among men and women in 187 countries in 1990 and 2010: a systematic assessment. Lancet Glob Health. 2015 Mar;3(3):e132-142. doi:10.1016/S2214-109X(14)70381-X PubMed PMID: 25701991; PubMed Central PMCID: PMC4342410.
55. Imamura F, O'Connor L, Ye Z, Mursu J, Hayashino Y, Bhupathiraju SN, et al. Consumption of sugar sweetened beverages, artificially sweetened beverages, and fruit juice and incidence of type 2 diabetes: systematic review, meta-analysis, and estimation of population attributable fraction. BMJ. 2015 Jul 21;351:h3576. doi:10.1136/bmj.h3576 PubMed PMID: 26199070; PubMed Central PMCID: PMC4510779.
56. Institute for Health Metrics and Evaluation (IHME). IHME - Global Burden of Disease [Internet]. 2021 [cited 2021 Nov 3]. Global Burden of Disease. Available from: http://www.healthdata.org/gbd/
57. Institute for Health Metrics and Evaluation (IHME). IHME/GBD [Internet]. 2024 [cited 2025 Sep 28]. GBD 2021 Cause and Risk Summary: Non-communicable diseases - Level 1 cause. Available from: https://www.healthdata.org/research-analysis/diseases-injuries-risks/factsheets/2021-non-communicable-diseases-level-1-disease
58. Institute of Medicine (US) Committee on Diet and Health. Eat for Life: The Food and Nutrition Board's Guide to Reducing Your Risk of Chronic Disease [Internet]. Woteki CE, Thomas PR, editors. Washington (DC): National Academies Press (US); 1992 [cited 2026 Jun 21]. Available from: http://www.ncbi.nlm.nih.gov/books/NBK235014/ PubMed PMID: 25144094.
59. Institute of Medicine (US) Subcommittee on Interpretation and Uses of Dietary Reference Intakes, Institute of Medicine (US) Standing Committee on the Scientific Evaluation of Dietary Reference Intakes. DRI Dietary Reference Intakes: Applications in Dietary Assessment [Internet]. Washington (DC): National Academies Press (US); 2000 [cited 2019 Jul 12]. Available from: http://www.ncbi.nlm.nih.gov/books/NBK222890/ PubMed PMID: 25057725.
60. Iparragirre A, Lumley T, Barrio I, Arostegui I. Variable selection with LASSO regression for complex survey data. Stat. 2023;12(1):e578. doi:10.1002/sta4.578
61. Ivaturi A, Do LG, Giles L, Devenish G, Scott JA, Ha DH, et al. Sources and determinants of free sugars intake by 5-year-old Australian children in the SMILE cohort. Matern Child Nutr. 2024 Oct;20(4):e13671. doi:10.1111/mcn.13671 PubMed PMID: 38804267; PubMed Central PMCID: PMC11574671.
62. Jaacks LM, Vandevijvere S, Pan A, McGowan CJ, Wallace C, Imamura F, et al. The obesity transition: stages of the global epidemic. Lancet Diabetes Endocrinol. 2019 Mar;7(3):231–40. doi:10.1016/S2213-8587(19)30026-9 PubMed PMID: 30704950; PubMed Central PMCID: PMC7360432.
63. Jakobsen DD, Brader L, Bruun JM. Association between Food, Beverages and Overweight/Obesity in Children and Adolescents-A Systematic Review and Meta-Analysis of Observational Studies. Nutrients. 2023 Feb 2;15(3):764. doi:10.3390/nu15030764 PubMed PMID: 36771470; PubMed Central PMCID: PMC9920526.
64. James G, Witten D, Hastie T, Tibshirani R, editors. An introduction to statistical learning: with applications in R [Internet]. New York: Springer; 2023. 426 p. (Springer texts in statistics; no. 103). Available from: https://www.statlearning.com/
65. Jungbauer RM, Stadler DD, Hsu F, Gillingham M, Yu Y, Fu R, et al. Dietary Total Fat Intake and Dietary Polyunsaturated Fatty Acid Intake and Child Growth and Development Outcomes: Systematic Review [Internet]. Rockville (MD): Agency for Healthcare Research and Quality (US); 2026 [cited 2026

Jun 21]. Available from: http://www.ncbi.nlm.nih.gov/books/NBK621842/ PubMed PMID: 42013221.

66. Kachwaha S, Kim SS, Das JK, Rasheed S, Gavaravarapu SM, Pandey Rana P, et al. Behavior Change Interventions to Address Unhealthy Food Consumption: A Scoping Review. Curr Dev Nutr. 2024 Mar;8(3):102104. doi:10.1016/j.cdnut.2024.102104 PubMed PMID: 38482184; PubMed Central PMCID: PMC10933472.
67. Khandpur N, Cediel G, Obando DA, Jaime PC, Parra DC. Sociodemographic factors associated with the consumption of ultra-processed foods in Colombia. Rev Saude Publica. 2020;54:19. doi:10.11606/s1518-8787.2020054001176 PubMed PMID: 32049210; PubMed Central PMCID: PMC7006913.
68. Khandpur N, Neri DA, Monteiro C, Mazur A, Frelut ML, Boyland E, et al. Ultra-Processed Food Consumption among the Paediatric Population: An Overview and Call to Action from the European Childhood Obesity Group. Ann Nutr Metab. 2020;76(2):109–13. doi:10.1159/000507840 PubMed PMID: 32344405.
69. Khoury N, Martínez MÁ, Garcidueñas-Fimbres TE, Pastor-Villaescusa B, Leis R, de Las Heras-Delgado S, et al. Ultraprocessed Food Consumption and Cardiometabolic Risk Factors in Children. JAMA Netw Open. 2024 May 1;7(5):e2411852. doi:10.1001/jamanetworkopen.2024.11852 PubMed PMID: 38758555; PubMed Central PMCID: PMC11102022.
70. Kirkpatrick SI, Guenther PM, Subar AF, Krebs-Smith SM, Herrick KA, Freedman LS, et al. Using Short-Term Dietary Intake Data to Address Research Questions Related to Usual Dietary Intake among Populations and Subpopulations: Assumptions, Statistical Techniques, and Considerations. J Acad Nutr Diet. 2022 Jul;122(7):1246–62. doi:10.1016/j.jand.2022.03.010 PubMed PMID: 35283362.
71. Kontis V, Mathers CD, Bonita R, Stevens GA, Rehm J, Shield KD, et al. Regional contributions of six preventable risk factors to achieving the 25 × 25 non-communicable disease mortality reduction target: a modelling study. Lancet Glob Health. 2015 Dec;3(12):e746-757. doi:10.1016/S2214-109X(15)00179-5 PubMed PMID: 26497599.
72. Kuhn M, Johnson K. Feature Engineering and Selection: A Practical Approach for Predictive Models [Internet]. 2019 [cited 2021 Nov 28]. Available from: http://www.feat.engineering/
73. Lara-Castor L, Micha R, Cudhea F, Miller V, Shi P, Zhang J, et al. Intake of sugar sweetened beverages among children and adolescents in 185 countries between 1990 and 2018: population based study. BMJ. 2024 Aug 7;386:e079234. doi:10.1136/bmj-2024-079234 PubMed PMID: 39111807; PubMed Central PMCID: PMC11305379.
74. Li J, Valliant R. Survey weighted hat matrix and leverages. Survey Methodology. 2009 Jun;35(1):15–24.
75. Li J, Valliant R. Linear Regression Influence Diagnostics for Unclustered Survey Data. Journal of Official Statistics. 2011;27(1):99–119.
76. Liem DG. Infants’ and Children’s Salt Taste Perception and Liking: A Review. Nutrients. 2017 Sep 13;9(9):1011. doi:10.3390/nu9091011 PubMed PMID: 28902163; PubMed Central PMCID: PMC5622771.
77. Limpijankit T, Vathesatogkit P, Matchariyakul D, Wiriyatanakorn S, Siriyotha S, Thakkinstian A, et al. Causal relationship of excess body weight on cardiovascular events through risk factors. Sci Rep. 2022 Mar 28;12(1):5269. doi:10.1038/s41598-022-08812-x PubMed PMID: 35347154; PubMed Central PMCID: PMC8960828.
78. Lo HWH, Prashad M, Duncan AM, Ann Vallis L, Haines J, Ma DWL, et al. Associations between Saturated Fat from Single Dairy Foods and Body Composition in Young Canadian Children. Can J Diet Pract Res. 2025 Dec 1;86(4):159–65. doi:10.3148/cjdpr-2025-009 PubMed PMID: 40237196.
79. Lohr SL. Sampling: design and analysis. Third edition. Boca Raton: CRC Press; 2022. (Chapman & Hall CRC texts in statistical science).
80. López-Olmedo N, Carriquiry AL, Rodríguez-Ramírez S, Ramírez-Silva I, Espinosa-Montero J, Hernández-Barrera L, et al. Usual Intake of Added Sugars and Saturated Fats Is High while Dietary Fiber Is Low in the Mexican Population. J Nutr. 2016;146(9):1856S-65S. doi:10.3945/jn.115.218214 PubMed PMID: 27511932.
81. Lumley T. Complex surveys: a guide to analysis using R. Hoboken, N.J: John Wiley; 2010. 276 p. (Wiley series in survey methodology).
82. Marinho AR, Severo M, Correia D, Lobato L, Vilela S, Oliveira A, et al. Total, added and free sugar intakes, dietary sources and determinants of consumption in Portugal: the National Food, Nutrition and Physical Activity Survey (IAN-AF 2015-2016). Public Health Nutr. 2020 Apr;23(5):869–81.

doi:10.1017/S1368980019002519 PubMed PMID: 31486357; PubMed Central PMCID: PMC10200657.

83. Martini D, Godos J, Bonaccio M, Vitaglione P, Grosso G. Ultra-Processed Foods and Nutritional Dietary Profile: A Meta-Analysis of Nationally Representative Samples. Nutrients. 2021 Sep 27;13(10):3390. doi:10.3390/nu13103390 PubMed PMID: 34684391; PubMed Central PMCID: PMC8538030.
84. McCullagh P, Nelder JA. Generalized Linear Models. 2nd edn. Boca Raton, FL: Chapman and Hall/CRC; 1989. 532 p.
85. Mennella JA. Ontogeny of taste preferences: basic biology and implications for health. Am J Clin Nutr. 2014 Mar;99(3):704S-11S. doi:10.3945/ajcn.113.067694 PubMed PMID: 24452237; PubMed Central PMCID: PMC3927698.
86. Menyhárt O, Győrffy B. Multiplicity corrections in life sciences: challenges and consequences. Int J Epidemiol. 2025 Jun 11;54(4):dyaf098. doi:10.1093/ije/dyaf098 PubMed PMID: 40579911; PubMed Central PMCID: PMC12205177.
87. Meza-Hernández M, Yabiku-Soto K, Saavedra-Garcia L, Diez-Canseco F. Declaración de información nutricional en el etiquetado de bebidas y alimentos procesados y ultraprocesados ofertados en una cadena de supermercados de Lima en el 2022 [Nutritional information on the labels of processed and ultra-processed foods and beverages marketed in a supermarket chain in Lima in 2022]. Rev Peru Med Exp Salud Publica. 2023;40(2):141–9. doi:10.17843/rpmesp.2023.402.12714 PubMed PMID: 38232260; PubMed Central PMCID: PMC10953672.
88. Micek A, Godos J, Grosso G. Nutrient and energy contribution of ultra-processed foods in the diet of nations: a meta-analysis. Eur J Public Health. 2021 Oct 1;31(Supplement_3):ckab164.418. doi:10.1093/eurpub/ckab164.418
89. Miranda Cipriano ÓR, Gómez Guizado G, Munares García Ó, Aquino Vivanco Ó. Valores percentilares del contenido de azúcar, grasas y sodio en alimentos industrializados según etiquetado expendidos en Lima. Boletín Instituto Nacional de Salud (Perú). 2014 Jun;20(5–6):104–10.
90. Miranda-Cuadros M, Campos-Sánchez M, Cediel Giraldo G, Louzada ML da C, Marrón-Ponce JA. Contribución energética de los alimentos ultraprocesados en niños peruanos [Energy contribution from ultra processed foods in peruvian children]. Revista Peruana de Medicina Experimental y Salud Pública. 2025 Sep 29;42(3):240–51. doi:10.17843/rpmesp.2025.423.14339
91. Miranda-Cuadros MY, Campos-Sanchez M, Cediel G, Louzada ML da C, Marron-Ponce JA. Energy contribution from ultra-processed foods in Peruvian children: Frequency, Bimodality and Determinants [Internet]. medRxiv; 2024 [cited 2024 May 25]. p. 2024.05.24.24307617. Available from: https://www.medrxiv.org/content/10.1101/2024.05.24.24307617v1 doi:10.1101/2024.05.24.24307617
92. Monnard C, Fleith M. Total Fat and Fatty Acid Intake among 1-7-Year-Old Children from 33 Countries: Comparison with International Recommendations. Nutrients. 2021 Oct 9;13(10):3547. doi:10.3390/nu13103547 PubMed PMID: 34684548; PubMed Central PMCID: PMC8537778.
93. Monteiro CA, Cannon G, Levy RB, Moubarac JC, Louzada ML, Rauber F, et al. Ultra-processed foods: what they are and how to identify them. Public Health Nutr. 2019 Feb 12;1–6. doi:10.1017/S1368980018003762 PubMed PMID: 30744710.
94. Monteiro CA, Cannon G, Lawrence M, Louzada ML da C, Machado PP. Ultra-processed foods, diet quality, and health using the NOVA classification system [Internet]. Rome, IT: FAO; 2019 [cited 2023 Dec 16]. Available from: https://www.fao.org/documents/card/en?details=CA5644EN/
95. Montes Jave C. Base Compilada de Composición de Alimentos. Lima, PE: INS/CENAN; 2023.
96. Morel K, Nichols K, Nong Y, Charles N, Price S, Taveras E, et al. Parental and Provider Perceptions of Sugar-Sweetened Beverage Interventions in the First 1000 Days: A Qualitative Study. Acad Pediatr. 2019;19(7):748–55. doi:10.1016/j.acap.2019.01.004 PubMed PMID: 30677540; PubMed Central PMCID: PMC6642844.
97. Moreno Torres CM, García Toledo D. Reporte sombra de las políticas públicas para la eliminación de las grasas trans de producción industrial ¿Qué podemos aprender de los casos de éxito de América Latina? [Internet]. Mexico, DF, MX: Salud Justa; 2022 Mar. Available from: https://saludjusta.mx/osc-presentan-el-reporte-sombra-sobre-politicas-para-la-elminacion-de-las-grasas-trans-en-latinoamerica/
98. Moshfegh AJ, Rhodes DG, Baer DJ, Murayi T, Clemens JC, Rumpler WV, et al. The US Department of Agriculture Automated Multiple-Pass Method reduces bias in the collection of energy intakes. Am J Clin Nutr. 2008 Aug;88(2):324–32. doi:10.1093/ajcn/88.2.324 PubMed PMID: 18689367.
99. Mulet-Cabero AI, Torres-Gonzalez M, Geurts J, Rosales A, Farhang B, Marmonier C, et al. The Dairy

Matrix: Its Importance, Definition, and Current Application in the Context of Nutrition and Health. Nutrients. 2024 Aug 31;16(17):2908. doi:10.3390/nu16172908 PubMed PMID: 39275224; PubMed Central PMCID: PMC11397276.

100. Munguía A, Ayvar-Gama Y, Lara-Mejía V, Durán R, Nieto C, Rodríguez E, et al. Update and Comparative Analysis of Food Environment Policies in Mexico: Implementation of the Healthy Food Environment Policy Index in 2016 and 2024. Obes Rev. 2026 Jan;27(1):1–15. doi:10.1111/obr.70013 PubMed PMID: 41139918; PubMed Central PMCID: PMC12685490.

101. Najdi N, Jung C, Castañeda-Gutiérrez E, Michalski MC, Beraud V, French-speaking Pediatric Hepatology, Gastroenterology and Nutrition Group (GFHGNP), et al. Lipid intake in infants from birth to 3 years old: review of current guidelines and knowledge gaps. Nutr Res Rev. 2025 Dec;38(2):989–1005. doi:10.1017/S095442242510019X PubMed PMID: 41020306.

102. NCD Risk Factor Collaboration (NCD-RisC). Obesity rise plateaus in developed nations and accelerates in developing nations. Nature. 2026 May;653(8114):510–8. doi:10.1038/s41586-026-10383-0 PubMed PMID: 42129527; PubMed Central PMCID: PMC13171639.

103. Neri D, Martinez-Steele E, Monteiro CA, Levy RB. Consumption of ultra-processed foods and its association with added sugar content in the diets of US children, NHANES 2009-2014. Pediatr Obes. 2019 Dec;14(12):e12563. doi:10.1111/ijpo.12563 PubMed PMID: 31364315.

104. Neri D, Steele EM, Khandpur N, Cediel G, Zapata ME, Rauber F, et al. Ultraprocessed food consumption and dietary nutrient profiles associated with obesity: A multicountry study of children and adolescents. Obes Rev. 2022 Jan;23 Suppl 1:e13387. doi:10.1111/obr.13387 PubMed PMID: 34889015.

105. Nguyen M, Jarvis SE, Tinajero MG, Yu J, Chiavaroli L, Mejia SB, et al. Sugar-sweetened beverage consumption and weight gain in children and adults: a systematic review and meta-analysis of prospective cohort studies and randomized controlled trials. Am J Clin Nutr. 2023 Jan;117(1):160–74. doi:10.1016/j.ajcnut.2022.11.008 PubMed PMID: 36789935.

106. O’Connor A, Buffini M, Nugent AP, Kehoe L, Flynn A, Walton J, et al. A food-exchange model for achieving the recommended dietary intakes for saturated fat in Irish children: analysis from the cross-sectional National Children’s Food Survey II. Public Health Nutr. 2024 May 3;27(1):e140. doi:10.1017/S1368980024000971 PubMed PMID: 38698582; PubMed Central PMCID: PMC11625449.

107. Organización Panamericana de la Salud (OPS). Recomendaciones de la Consulta de Expertos de la Organización Panamericana de la Salud sobre la promoción y publicidad de alimentos y bebidas no alcohólicas dirigida a los niños en la Región de las Américas [Internet]. 2011 [cited 2019 Jun 8]. Available from: https://apps.who.int/iris/handle/10665/310827

108. Pan American Health Organization (PAHO), World Health Organization (WHO). Pan American Health Organization Nutrient Profile Model [Internet]. Washington, DC, USA: PAHO/WHO; 2016 [cited 2023 Mar 19]. Available from: https://iris.paho.org/handle/10665.2/18621

109. Park WY, Yiannakou I, Petersen JM, Hoffmann U, Ma J, Long MT. Sugar-Sweetened Beverage, Diet Soda, and Nonalcoholic Fatty Liver Disease Over 6 Years: The Framingham Heart Study. Clin Gastroenterol Hepatol. 2022 Nov;20(11):2524-2532.e2. doi:10.1016/j.cgh.2021.11.001 PubMed PMID: 34752964; PubMed Central PMCID: PMC9236136.

110. Perú, Congreso de la República. Ley de promoción de la alimentación saludable para niños, niñas y adolescentes. 30021. 2013 May 17.

111. Perú, Instituto Nacional de Estadística e Informática (INEI). Perú: Mapa de Pobreza Provincial y Distrital 2009 - El enfoque de la pobreza monetaria [Internet]. Lima, PE: INEI; 2010 Oct. Available from: https://www.inei.gob.pe/media/MenuRecursivo/publicaciones_digitales/Est/Lib1261/

112. Perú, Instituto Nacional de Estadística e Informática (INEI). Mapa de Pobreza Provincial y Distrital 2013 [Internet]. Lima, PE: INEI; 2015 Sep. Available from: https://www.inei.gob.pe/media/MenuRecursivo/publicaciones_digitales/Est/Lib1261/

113. Perú, Instituto Nacional de Estadística e Informática (INEI). Mapa de pobreza monetaria provincial y distrital 2018 [Internet]. Lima, PE: INEI; 2020 Feb. Available from: https://www.inei.gob.pe/media/MenuRecursivo/publicaciones_digitales/Est/Lib1718/Libro.pdf

114. Perú, Ministerio de Salud (MINSA). Decreto Supremo N.° 033-2016-SA Apruébese el Reglamento que establece el proceso de reduccion gradual hasta la eliminación de las grasas trans en los alimentos y bebidas no alcohólicas procesados industrialmente. [Internet]. 2016 Jul 26. Available from: https://www.gob.pe/institucion/minsa/normas-legales/192081-033-2016-sa

115. Perú, Ministerio de Salud (MINSA). Aprueban Manual de Advertencias Publicitarias en el marco de lo establecido en la Ley N° 30021, Ley de promoción de la alimentación saludable para niños, niñas y adolescentes, y su Reglamento aprobado por Decreto Supremo N° 017-2017-SA - DECRETO SUPREMO - N° 012-2018-SA - SALUD. DS 012-2018-SA [Internet]. 2018 Jun 14. Available from: http://busquedas.elperuano.pe/dispositivo/NL/1660606-1
116. Popkin BM, Laar A. Nutrition transition's latest stage: Are ultra-processed food increases in low- and middle-income countries dooming our preschoolers' diets and future health? Pediatr Obes. 2025 May;20(5):e70002. doi:10.1111/ijpo.70002 PubMed PMID: 40012243; PubMed Central PMCID: PMC12001308.
117. Pustjens AM, Castenmiller JJM, Te Biesebeek JD, Boon PE. Dietary intake of protein and fat of 12- to 36-month-old children in a Dutch Total Diet Study. Eur J Nutr. 2022 Feb;61(1):439–46. doi:10.1007/s00394-021-02653-6 PubMed PMID: 34427765; PubMed Central PMCID: PMC8783874.
118. Rana H, Mallet MC, Gonzalez A, Verreault MF, St-Pierre S. Free Sugars Consumption in Canada. Nutrients. 2021 Apr 27;13(5):1471. doi:10.3390/nu13051471 PubMed PMID: 33925303; PubMed Central PMCID: PMC8145043.
119. Rauber F, da Costa Louzada ML, Steele EM, Millett C, Monteiro CA, Levy RB. Ultra-Processed Food Consumption and Chronic Non-Communicable Diseases-Related Dietary Nutrient Profile in the UK (2008-2014). Nutrients. 2018 May 9;10(5):587. doi:10.3390/nu10050587 PubMed PMID: 29747447; PubMed Central PMCID: PMC5986467.
120. Rauber F, Louzada ML da C, Martinez Steele E, Rezende LFM de, Millett C, Monteiro CA, et al. Ultra-processed foods and excessive free sugar intake in the UK: a nationally representative cross-sectional study. BMJ Open. 2019 Oct 28;9(10):e027546. doi:10.1136/bmjopen-2018-027546 PubMed PMID: 31662351; PubMed Central PMCID: PMC6830631.
121. Rey LDG, Gómez JAM, Mamani-Urrutia V, Salvatierra-Ruíz R. Contenido de nutrientes críticos en sucedáneos de leche materna comercializada en Perú. Nutrición Clínica y Dietética Hospitalaria. 2025 Apr 3;45(1). Located at: from 2007. doi:10.12873/451gartner
122. Reyes García M, Gómez-Sanchez Prieto I, Espinoza Barrientos C. Tablas peruanas de composición de alimentos [Internet]. Instituto Nacional de Salud; 2017 [cited 2018 Aug 29]. Available from: http://repositorio.ins.gob.pe/handle/INS/1034
123. Ricklefs-Johnson K, Pikosky MA, Cifelli CJ, Fulgoni K, Fulgoni VL, Agarwal S. Assessment of Milk and Beverage Intake Trends During Preschool Age and Modeling the Nutritional Impact of Replacing Nondairy Caloric Beverages with Milk. Curr Dev Nutr. 2024 Sep;8(9):104436. doi:10.1016/j.cdnut.2024.104436 PubMed PMID: 39279785; PubMed Central PMCID: PMC11402051.
124. Rios-Leyvraz M, Jendly M, Ortega N, da Costa BR, Chiolero A. Worldwide and time trends in sodium and potassium intakes in children and adolescents: a systematic review and meta-analysis. BMJ Nutr Prev Health. 2025;8(1):e001016. doi:10.1136/bmjnph-2024-001016 PubMed PMID: 40771492; PubMed Central PMCID: PMC12322561.
125. Robert RC, Penny ME, Barbagelatta G, Gainer SA. Feeding Homemade Sugar Sweetened Beverages in Addition to Breastfeeding: Survey Results from Caregivers of Infants and Young Children in Peri-Urban Lima, Peru. Matern Child Health J. 2023 Dec;27(12):2105–12. doi:10.1007/s10995-023-03668-7 PubMed PMID: 37209377.
126. Rogers NT, Cummins S, Jones CP, Mytton O, Rayner M, Rutter H, et al. Estimated changes in free sugar consumption one year after the UK soft drinks industry levy came into force: controlled interrupted time series analysis of the National Diet and Nutrition Survey (2011-2019). J Epidemiol Community Health. 2024 Aug 9;78(9):578–84. doi:10.1136/jech-2023-221051 PubMed PMID: 38981684; PubMed Central PMCID: PMC11347969.
127. Roselló-Araya M, Núñez-Rivas HP, Blanco-Metzler A, Galicia Cano L, Claro R, Victoria-Restrepo JE, et al. Aporte energético y de sodio de los alimentos notificados en la Encuesta Nacional de Ingresos y Gastos en los Hogares 2018-2019, Costa Rica, según la clasificación NOVA [Energy and sodium content of foods reported in the National Household Income and Expenditure Survey 2018-2019, Costa Rica, according to the NOVA classificationAporte energético e teor de sódio dos alimentos informados na Pesquisa Nacional de Renda e Despesa Domiciliar 2018-2019 da Costa Rica, de acordo a classificação NOVA.]. Rev Panam Salud Publica. 2025;49:e73. doi:10.26633/RPSP.2025.73 PubMed PMID: 40693259; PubMed Central PMCID: PMC12275719.

128. Saavedra-Garcia L, Meza-Hernández M, Yabiku-Soto K, Hernández-Vásquez A, Kesar HV, Mejia-Victorio C, et al. Oferta y publicidad de alimentos y bebidas en instituciones educativas y entornos escolares de Lima Metropolitana. Un estudio exploratorio [Food and beverage supply and advertising in schools and their surroundings in Metropolitan Lima. An exploratory study]. Rev Peru Med Exp Salud Publica. 2020;37(4):726–32. doi:10.17843/rpmesp.2020.374.5838 PubMed PMID: 33566915.
129. Sánchez-Pimienta TG, Batis C, Lutter CK, Rivera JA. Sugar-Sweetened Beverages Are the Main Sources of Added Sugar Intake in the Mexican Population. J Nutr. 2016;146(9):1888S-96S. doi:10.3945/jn.115.220301 PubMed PMID: 27511931.
130. Santos LP, Gigante DP, Delpino FM, Maciel AP, Bielemann RM. Sugar sweetened beverages intake and risk of obesity and cardiometabolic diseases in longitudinal studies: A systematic review and meta-analysis with 1.5 million individuals. Clin Nutr ESPEN. 2022 Oct;51:128–42. doi:10.1016/j.clnesp.2022.08.021 PubMed PMID: 36184197.
131. Scrinis G, Popkin BM, Corvalan C, Duran AC, Nestle M, Lawrence M, et al. Policies to halt and reverse the rise in ultra-processed food production, marketing, and consumption. Lancet. 2025 Dec 6;406(10520):2685–702. doi:10.1016/S0140-6736(25)01566-1 PubMed PMID: 41270767.
132. Shinsugi C, Takimoto H. Food Consumption Trends in Japanese Children and Adolescents: The National Health and Nutrition Survey, 2001-2019. Foods. 2025 Apr 17;14(8):1392. doi:10.3390/foods14081392 PubMed PMID: 40282793; PubMed Central PMCID: PMC12027389.
133. Smith E. Rethinking food policy: Why we need a systems approach. Elta Smith [Internet]. 2024 Mar 27 [cited 2026 Jun 23]. Available from: https://eltasmith.com/rethinking-food-policy-why-we-need-a-systems-approach/
134. Smith Taillie L, Bercholz M, Popkin B, Rebolledo N, Reyes M, Corvalán C. Decreases in purchases of energy, sodium, sugar, and saturated fat 3 years after implementation of the Chilean food labeling and marketing law: An interrupted time series analysis. PLoS Med. 2024 Sep;21(9):e1004463. doi:10.1371/journal.pmed.1004463 PubMed PMID: 39331649; PubMed Central PMCID: PMC11432892.
135. Solano-Gaviño JC, Siche R. Dinámica comercial, performance y posicionamiento del sistema agroindustrial lácteo del Perú. Agroindustrial Science. 2024 Jul 30;14(2):115–29. doi:10.17268/agroind.sci.2024.02.04
136. Spaniol AM, da Costa THM, Souza A de M, Gubert MB. Early consumption of ultra-processed foods among children under 2 years old in Brazil. Public Health Nutr. 2021 Aug;24(11):3341–51. doi:10.1017/S1368980020004759 PubMed PMID: 33222721; PubMed Central PMCID: PMC10195384.
137. Tavella MV, Tavella JM, Gamboa-Santos J, Lamelo MJ, Mastroianni M. Hacia una Argentina libre de grasas trans. Revista chilena de nutrición. 2016 Dec;43(4):408–15. doi:10.4067/S0717-75182016000400011
138. Thompson FE, Subar AF. Dietary Assessment Methodology. In: Coulston AM, Boushey CJ, Ferruzzi M, editors. Nutrition in the Prevention and Treatment of Disease [Internet]. Oxford, UK: Academic Press; 2008. Available from: https://epi.grants.cancer.gov/dietary-assessment/Chapter%201_Coulston.pdf
139. Torre AC da CD, Milbratz BA, Segheto W, Toloni MH de A, Lima DB. Associations between food deserts, food swamps, and ultra-processed food intake in childhood. Rev Paul Pediatr. 2026;44:e2025107. doi:10.1590/1984-0462/2026/44/2025107 PubMed PMID: 42138830; PubMed Central PMCID: PMC13167067.
140. Torres-Schiaffino D, Saavedra-Garcia L. Relationship between Marketing to Children on Food Labeling and Critical Nutrient Content in Processed and Ultra-Processed Products Sold in Supermarkets in Lima, Peru. Nutrients. 2020 Nov 28;12(12):3666. doi:10.3390/nu12123666 PubMed PMID: 33260508; PubMed Central PMCID: PMC7760847.
141. Trumbo PR, Drewnowski A. Perspective: What is the Likely Impact of the Proposed Food and Drug Administration Front-of-Package Criteria on the Labeling of Foods? Curr Dev Nutr. 2026 Feb;10(2):107638. doi:10.1016/j.cdnut.2026.107638 PubMed PMID: 41705134; PubMed Central PMCID: PMC12907835.
142. Uauy R, Mize CE, Castillo-Duran C. Fat intake during childhood: metabolic responses and effects on growth. Am J Clin Nutr. 2000 Nov;72(5 Suppl):1354S-1360S. doi:10.1093/ajcn/72.5.1354s PubMed PMID: 11063477.
143. United Nations Sustainable Development Solutions Network (SDSN). Indicators and a Monitoring Framework for the Sustainable Development Goals [Internet]. SDSN; 2015 Jun [cited 2024 Nov 17].

Available from: https://sdgs.un.org/publications/indicators-and-monitoring-framework-sustainable-development-goals-17958

144. Valladares Escobedo CT, Lázaro Serrano ML, Mauricio Córdova AG. Guías alimentarias para niñas y niños menores de 2 años de edad [Internet]. Lima, PE: MINSA; 2021 Jul [cited 2026 Jun 5]. Available from: https://www.gob.pe/institucion/minsa/informes-publicaciones/3149408-guias-alimentarias-para-ninas-y-ninos-menores-de-2-anos-de-edad
145. Walton J, Bell H, Re R, Nugent AP. Current perspectives on global sugar consumption: definitions, recommendations, population intakes, challenges and future direction. Nutr Res Rev. 2023 Jun;36(1):1–22. doi:10.1017/S095442242100024X PubMed PMID: 34369326.
146. Wang X, Song R, Clinchamps M, Dutheil F. New Insights into High-Fat Diet with Chronic Diseases. Nutrients. 2023 Sep 18;15(18):4031. doi:10.3390/nu15184031 PubMed PMID: 37764814; PubMed Central PMCID: PMC10535879.
147. Warner JO, Khan A. Why is there no regulation despite evidence that ultra-processed foods are hazardous to long-term health? Future Healthc J. 2026 Mar;13(1):100503. doi:10.1016/j.fhj.2026.100503 PubMed PMID: 41799554; PubMed Central PMCID: PMC12964288.
148. Weaver CM. How sound is the science behind the dietary recommendations for dairy? Am J Clin Nutr. 2014 May;99(5 Suppl):1217S-22S. doi:10.3945/ajcn.113.073007 PubMed PMID: 24646824; PubMed Central PMCID: PMC6410894.
149. Whalan S, Pannu PK, Pretorius RA, Scherini AJJ, Gregory S, Prescott SL, et al. ORIGINS: Nutritional Profile of Children Aged One Year in a Longitudinal Birth Cohort. Nutrients. 2025 May 1;17(9):1566. doi:10.3390/nu17091566 PubMed PMID: 40362875; PubMed Central PMCID: PMC12073640.
150. Willett WC. Nutritional Epidemiology. 2nd Edition. Oxford University Press, USA; 1998.
151. World Health Organization, Nutrition for Health and Development. Guideline: Sugars intake for adults and children [Internet]. Geneva, CH: WHO; 2015 [cited 2019 Feb 11]. Available from: https://www.who.int/nutrition/publications/guidelines/sugars_intake/en/
152. World Health Organization (WHO). Guideline: Sodium intake for adults and children [Internet]. Geneva, CH: WHO; 2012 [cited 2023 May 29]. Available from: https://www.who.int/publications-detail-redirect/9789241504836
153. World Health Organization (WHO). Nutrient and promotion profile model: supporting appropriate promotion of food products for infants and young children 6–36 months in the WHO European Region [Internet]. Geneva, CH: WHO; 2022 Nov [cited 2026 Jun 5]. Available from: https://www.who.int/europe/publications/i/item/WHO-EURO-2022-6681-46447-67287
154. World Health Organization (WHO). Countdown to 2023: WHO report on global trans-fat elimination 2022 [Internet]. Geneva, CH: WHO; 2023 [cited 2026 Jul 2]. Available from: https://www.who.int/publications/i/item/9789240067233
155. World Health Organization (WHO). Saturated Fatty Acid and Trans-Fatty Acid Intake for Adults and Children: WHO Guideline [Internet]. Geneva: World Health Organization; 2023 [cited 2024 Aug 17]. (WHO Guidelines Approved by the Guidelines Review Committee). Available from: http://www.ncbi.nlm.nih.gov/books/NBK593397/ PubMed PMID: 37490572.
156. World Health Organization (WHO). WHO Guideline for complementary feeding of infants and young children 6-23 months of age [Internet]. Geneva, CH: WHO; 2023 Oct [cited 2024 Jan 7]. Available from: https://www.who.int/publications-detail-redirect/9789240081864
157. World Health Organization (WHO). Countdown to 2023: WHO 5-year milestone report on global trans fat elimination 2023 [Internet]. Geneva, CH: WHO; 2024 [cited 2026 Jul 2]. Available from: https://www.who.int/publications/i/item/9789240089549
158. World Health Organization (WHO), Food and Agriculture Organization (FAO). Diet, nutrition, and the prevention of chronic diseases: report of a WHO-FAO Expert Consultation ; [Joint WHO-FAO Expert Consultation on Diet, Nutrition, and the Prevention of Chronic Diseases, 2002, Geneva, Switzerland] [Internet]. Geneva: World Health Organization; 2003. 149 p. (WHO technical report series; no. 916). Available from: https://www.who.int/dietphysicalactivity/publications/trs916/en/
159. Yu J, Mahajan A, Darlington G, Buchholz AC, Duncan AM, Haines J, et al. Free sugar intake from snacks and beverages in Canadian preschool- and toddler-aged children: a cross-sectional study. BMC Nutr. 2023 Mar 8;9(1):44. doi:10.1186/s40795-023-00702-3 PubMed PMID: 36890595; PubMed Central PMCID: PMC9996946.

160. Zapata ME, Rovirosa A, Carmuega E. Consumo de energía y nutrientes críticos según clasificación NOVA en la Argentina, tendencia temporal y diferencias según nivel de ingreso [Intake of energy and critical nutrients according to the NOVA classification in Argentina, time trend and differences according to income]. Cad Saude Publica. 2022;38(5):e00252021. doi:10.1590/0102-311XES252021 PubMed PMID: 35703595.
161. Zeitoun T, Chen ZH, Burgner D, MacKechnie G, Huntington P, Mansell T, et al. Milk fat intake, adiposity, and obesity in Canadian children: findings from the prospective Canadian CHILD Cohort Study. Am J Clin Nutr. 2026 May;123(5):101186. doi:10.1016/j.ajcnut.2025.101186 PubMed PMID: 42070887; PubMed Central PMCID: PMC13197898.
162. Zeng W, Jin Q, Wang X. Reassessing the Effects of Dietary Fat on Cardiovascular Disease in China: A Review of the Last Three Decades. Nutrients. 2023 Sep 29;15(19):4214. doi:10.3390/nu15194214 PubMed PMID: 37836498; PubMed Central PMCID: PMC10574257.
163. Zhang B, Pu L, Zhao T, Wang L, Shu C, Xu S, et al. Global Burden of Cardiovascular Disease from 1990 to 2019 Attributable to Dietary Factors. J Nutr. 2023 Jun;153(6):1730–41. doi:10.1016/j.tjnut.2023.03.031 PubMed PMID: 37003507.
164. Zhou Z, Chen Q, Li Z, Zhang S, Parra-Soto S, Wang A, et al. Genetic predisposition to high BMI, ultra-processed food consumptions in childhood, and adiposity in young adulthood: a 17-year prospective cohort study of 3061 individuals. BMC Med. 2026 Apr 16;24(1):251. doi:10.1186/s12916-026-04764-5 PubMed PMID: 41992213; PubMed Central PMCID: PMC13088704.
